# Multivariate cerebroventricular signature links genetic risk, cerebral morphology, and clinical phenotype in schizophrenia spectrum disorders

**DOI:** 10.64898/2026.12.23.26371251

**Authors:** Vladislav Yakimov, Clara S. Vetter, Lukas Roell, Sergi Papiol, Joanna Moussiopoulou, Emanuel Boudriot, Irina Papazova, Berend Malchow, Nicolas Glaichenhaus, Emanuela Martinuzzi, Stefan Coors, Sara Romanella, Emiliano Santarnecchi, Matin Mortazavi, Eva C Schulte, Alkomiet Hasan, Andrea Schmitt, Peter Falkai, Nikolaos Koutsouleris, Florian J. Raabe, Daniel Keeser, Elias Wagner, David Popovic, the CDP Working Group

**Affiliations:** Department of Psychiatry and Psychotherapy, LMU University Hospital, LMU Munich, Nussbaumstrasse 7, 80336, Munich, Germany; International Max Planck Research School for Translational Psychiatry (IMPRS-TP), 80804, Munich, Germany; Max Planck Institute of Psychiatry, Munich, Germany; Munich Center of Machine Learning (MCML), Munich, Germany; Helmholtz Association - Munich School for Data Science (MUDS), Munich, Germany; Department of Psychiatry, Melbourne Medical School, The University of Melbourne, Melbourne, Australia; Institute of Psychiatric Phenomics and Genomics, University Hospital, LMU Munich, Munich, Germany; NeuroImaging Core Unit Munich (NICUM), LMU University Hospital, LMU Munich, 80336, Munich, Germany; Department of Psychiatry, Psychotherapy and Psychosomatics, Medical Faculty, University of Augsburg, BKH Augsburg, Augsburg, Germany; University Medical Center Göttingen, Department of Psychiatry and Psychotherapy, Germany, Göttingen; Institut de Pharmacologie Moléculaire et Cellulaire, Université Côte d’Azur, Centre National de La Recherche Scientifique, Valbonne, France; Department of Statistics, Ludwig-Maximilians-University, Munich, Germany; Precision Neuroscience & Neuromodulation Program, Gordon Center for Medical Imaging, Massachusetts General Hospital, Harvard Medical School, Boston, Massachusetts, USA; Siena Brain Investigation & Neuromodulation Lab, Department of Medicine, Surgery and Neuroscience, Neurology and Clinical Neurophysiology Section, University of Siena, Siena, Italy; Berenson-Allen Center for Noninvasive Brain Stimulation, Department of Neurology, Beth Israel Deaconess Medical Center, Harvard Medical School, Boston, Massachusetts, USA; Evidence-based Psychiatry and Psychotherapy, Faculty of Medicine, University of Augsburg, Augsburg, Germany; Institute of Human Genetics, University Hospital, Faculty of Medicine, University of Bonn, Bonn, Germany; Department of Psychiatry and Psychotherapy, University Hospital, Faculty of Medicine, University of Bonn, Bonn, Germany; German Center for Mental Health, partner site Munich-Augsburg, Munich, Germany; Laboratory of Neuroscience (LIM27), Institute of Psychiatry, University of Sao Paulo, São Paulo, Brazil; Institute of Psychiatry, Psychology and Neuroscience, King’s College London, London, United Kingdom

**Keywords:** unsupervised machine learning, choroid plexus, ventricular enlargement, blood-cerebrospinal fluid barrier, treatment-resistant schizophrenia, inflammation

## Abstract

**Background:** Ventricular enlargement is among the most replicated neuroimaging findings in schizophrenia spectrum disorders (SSDs), yet its genetic, cerebral, and clinical correlates have mostly been studied separately. It therefore remains unknown which features covary with cerebroventricular enlargement, whether it reflects genetic risk or acquired processes, and whether it tracks illness course.

**Methods:** To identify genetic, cerebral, and clinical features that covary with cerebroventricular (ventricular and choroid plexus [CP]) morphology, we applied unsupervised multiblock sparse partial least squares to 222 individuals (94 with SSDs, 128 healthy controls). We validated the resulting signature in 42 independent patients with schizophrenia. Structural equation models compared competing hypotheses about relationships among the signature’s patterns, and we related the signature to illness course and biological markers.

**Results:** The signature generalized to the validation cohort and comprised larger ventricular and CP volumes, higher schizophrenia polygenic risk, widespread cerebral reductions (cingulo-insular, frontal, temporal, and subcortical regions), and greater symptom severity, cognitive, and functional impairments. In the best-fitting model, polygenic risk was associated with cerebral reductions and clinical severity, but not with cerebroventricular enlargement. Both imaging patterns covaried but were independently associated with clinical severity, suggesting that cerebroventricular enlargement was not merely secondary to cerebral loss. Cerebroventricular enlargement was more pronounced in treatment-resistant patients than in controls and was linked to longer illness duration. C-reactive protein tracked cerebral, but not cerebroventricular, alterations in SSDs.

**Conclusions:** Cerebroventricular alterations constitute a clinically relevant axis in SSDs linked to an adverse illness course. Unrelated to polygenic risk, they may be shaped by non-genetic, potentially modifiable factors.

## Introduction

Ventricular enlargement is among the most consistently replicated neuroimaging findings in schizophrenia spectrum disorders (SSDs) (1,2). By contrast, cortical gray-matter reductions and subcortical alterations have modest effect sizes, vary across individuals (3–5), and have proven difficult to replicate (6–8). Clinically, ventricular enlargement has been associated with cognitive impairment, negative symptoms, lower psychosocial functioning, and poor outcomes (9–13). Yet, ventricular trajectories are heterogeneous, with some patients showing enlargement after illness onset, others stability or even shrinkage (14).

The ventricular system is an active interface. It is tightly coupled to cerebrospinal fluid (CSF) dynamics and to the choroid plexus (CP), a highly vascularized tissue that produces CSF, forms an immunologically active blood–CSF barrier (BCSFB), and relays peripheral immune signals to the brain (15). In SSDs, CP enlargement and BCSFB impairment have been reported in a subset of patients (16–18), and CP enlargement has been associated with cognitive impairment and symptom severity in treatment-resistant schizophrenia (TRS) (19,20). We previously found greater inter-individual variability in CP and lateral ventricular volumes among individuals with SSDs than among healthy controls (HCs), with clusters differing in cognition and in peripheral inflammatory markers (21). This suggests a cerebroventricular axis along which patients vary, with a subset at its extreme.

Three hypotheses could explain this variation, and each makes different predictions. First, ventricular enlargement may reflect genetically driven neurodevelopmental vulnerability (22–24), in which case it should track schizophrenia polygenic risk. Second, it may be secondary to surrounding parenchymal loss (2,25). It should then be explained by reductions in cerebral volume and thickness, mirror accelerated brain aging (26), and carry no additional clinical information beyond these measures. Third, cerebroventricular alterations may be acquired over time (1,24), possibly through changes at the BCSFB and inflammatory processes (16,18,19,21). In that case, they should be largely independent of schizophrenia genetic risk and should relate to clinical features beyond cerebral changes. Distinguishing these hypotheses matters clinically: if cerebroventricular alterations are acquired, they would represent not merely a marker of genetic risk or tissue loss but a potentially modifiable process relevant to the course of illness.

Testing these predictions requires integrating genetic risk, cerebroventricular and cerebral morphology, and clinical phenotype in the same individuals. Previous studies mostly related single regional measures to single clinical variables, often in small samples and with inconsistent results (27). Multivariate machine-learning approaches can identify shared patterns across such high-dimensional domains and have linked schizophrenia polygenic risk to distributed brain networks (28), but, to our knowledge, they have not been applied to the cerebroventricular system.

Here, we used unsupervised multiblock sparse partial least squares (MBSPLS) (29–31) to characterize the cerebroventricular axis by integrating global polygenic (risk) scores and partitioned (cell type- and pathway-specific) schizophrenia polygenic risk, cerebroventricular and cerebral, non-ventricular morphology, and clinical phenotype in individuals with SSDs and HCs, and validated the resulting signature in an independent cohort. To test whether the cerebroventricular pattern reflects genetic vulnerability, secondary parenchymal loss, or an acquired process, we used structural equation modeling to examine how the individual patterns of the MBSPLS-derived signature relate to one another, comparing alternative models that represent each hypothesis, and related the patterns to the brain age gap. Finally, we examined whether the cerebroventricular pattern marks an adverse illness course, indexed by treatment resistance and illness duration, and explored the signature’s peripheral correlates using plasma markers of systemic inflammation, neurotrophic signaling, and neuronal and glial injury (Figure 1).

**Figure 1.**
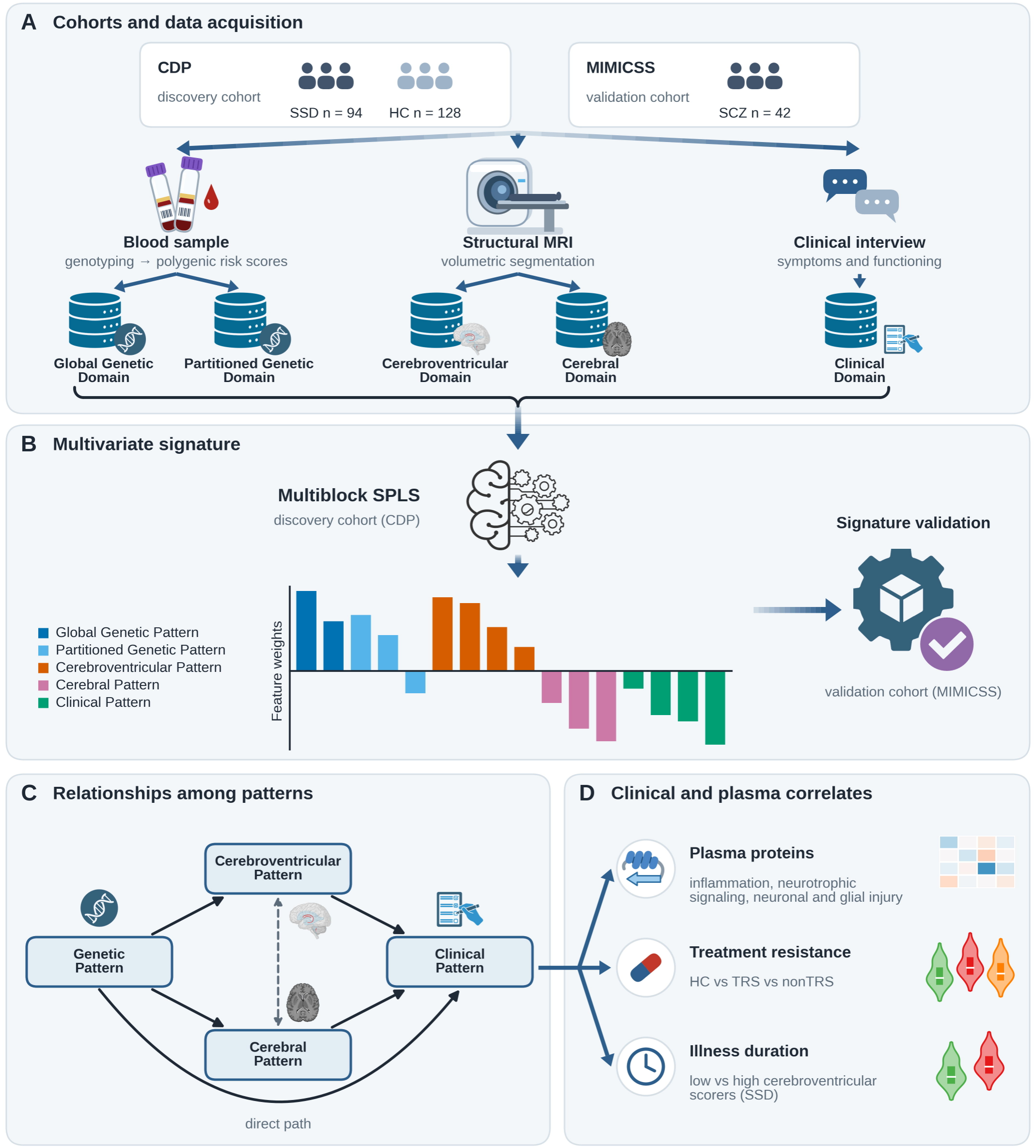
Study overview. (A) Participants with schizophrenia spectrum disorders (SSDs) and healthy controls (HCs) from the discovery cohort (CDP) and patients with schizophrenia from the validation cohort (MIMICSS) underwent blood sampling, structural MRI, and clinical interviews. These yielded five data domains: global genetic, partitioned genetic, cerebroventricular, cerebral, and clinical. (B) Unsupervised multiblock sparse partial least squares (MBSPLS) (Figure S1) identified a multivariate signature in the discovery cohort, comprising one pattern per data domain, which was validated in MIMICSS. (C) Structural equation modeling characterized the relationships among the genetic, cerebroventricular, cerebral, and clinical patterns. (D) Signature patterns were related to plasma proteins, treatment resistance, and illness duration in the discovery cohort. Feature weights and plots in B and D are schematic. Abbreviations: CDP, Clinical Deep Phenotyping study; MRI, magnetic resonance imaging; MIMICSS, Multimodal Imaging in Chronic Schizophrenia Study; nonTRS, non-treatment-resistant schizophrenia; SCZ, schizophrenia; TRS, treatment-resistant schizophrenia. Layout scripted with Claude Opus 5.5 (Anthropic); icons from BioRender.com.

## Methods and Materials

The cross-sectional study followed the Strengthening the Reporting of Observational Studies in Epidemiology (STROBE) reporting guideline (Table S1) (32).

### Study Participants and Clinical Assessment

This project was conducted within two studies approved by the ethics committee of the Faculty of Medicine, LMU University Hospital, Munich: the ‘Clinical Deep Phenotyping’ study (CDP; DRKS00024177; project Nos. 20-0528; 22-0035) (33,34), as discovery cohort, and the ‘Multimodal Imaging in Chronic Schizophrenia Study’ (MIMICSS; project No. 17-13) (35), as an independent validation cohort. CDP included individuals with schizophrenia or schizoaffective disorder, collectively referred to as SSDs, and HCs (Table 1), free of current or past psychiatric disorders according to the ‘Mini-International Neuropsychiatric Interview’ (36). MIMICSS included individuals with schizophrenia per ICD-10 criteria (37) (Table S2). All participants were aged 18–65 years, provided written informed consent, and did not overlap across cohorts. Current antipsychotic medication was converted into chlorpromazine equivalents (38), and current or previous clozapine treatment served as a proxy for TRS (39).

**Table 1.** Discovery sample (CDP) characteristics.

|  | **SSDs** |  | **HCs** |  |  |
| **Demographic characteristics** | *Mean ± SD* | *N* | *Mean ± SD* | *N* | *p* |
|---|---|---|---|---|---|
| Age, years | 39.35 ± 10.15 | 94 | 33.77 ± 12.30 | 128 | **<0.001<sup>a</sup>** |
| BMI | 28.06 ± 5.10 93 |  | 23.29 ± 3.50 | 124 | **<0.001<sup>a</sup>** |
|  | *n* (%) |  | *n* (%) |  | *p* |
| Sex, male:female | 64:30 (68%) |  | 60:68 (47%) |  | **0.002<sup>b</sup>** |
| Current smoking, yes:no | 47:46 (51%) |  | 13:113 (10%) |  | **<0.001<sup>*b*</sup>** |
| **Disease characteristics** | *Mean ± SD* | *N* | *Mean ± SD* | *N* | *p* |
| Duration of illness, months | 155.61 ± 113.99 | 93 | − | − | − |
| Duration of untreated psychosis, months | 23.09 ± 35.08 | 56 | − | − | − |
| PANSS positive symptoms | 11.53 ± 3.85 | 94 | 7.26 ± 0.75 | 128 | **<0.001<sup>a</sup>** |
| PANSS negative symptoms | 12.80 ± 5.23 | 94 | 7.39 ± 0.92 | 128 | **<0.001<sup>a</sup>** |
| PANSS general symptoms | 27.45 ± 7.52 | 94 | 16.81 ± 1.35 | 128 | **<0.001<sup>a</sup>** |
| PANSS total score | 51.78 ± 13.96 | 94 | 31.46 ± 2.39 | 128 | **<0.001<sup>a</sup>** |
| CPZeq, mg | 349.77 ± 254.13 | 90 | − | − | − |
| GAF score | 54.73 (11.21) | 94 | 90.82 (6.01) | 128 | **<0.001<sup>a</sup>** |
| Diagnosis (*DSM-5*) | *N (%)* |  | *N (%)* |  | − |
| Schizophrenia | 61 (65%) |  | − |  | − |
| Schizoaffective disorder | 33 (35%) |  | − |  | − |

Continuous variables are reported as mean ± standard deviation and compared using Welch’s two-sample t-tests; categorical variables are reported as counts or percentages and compared using χ<sup>2</sup> tests or Fisher’s exact tests.
BMI, body mass index; CPZeq, chlorpromazine equivalent doses; GAF, Global Assessment of Functioning; HC, healthy control; *N*, number of participants; *p*, p value; PANSS, Positive and Negative Syndrome Scale; *SD*, standard deviation; SSDs, schizophrenia spectrum disorders.
a - Welch Two Sample t-test
b - Chi-square test

### Magnetic Resonance Imaging (MRI)

All participants underwent T1-weighted structural MRI on 3T Siemens scanners (Magnetom Prisma, CDP; Magnetom Skyra, MIMICSS; Table S3). Raw images underwent quality control using MRIQC (40) and visual inspection for low-quality and motion artifacts. Regional volumes, cortical thickness, and mean curvature were derived using FreeSurfer (v7.3.2; https://surfer.nmr.mgh.harvard.edu/) (41–43), with cortical measures parcellated according to the Desikan-Killiany-Tourville atlas (41,44,45), and subcortical volumes, including cerebroventricular regions, from FreeSurfer’s automated segmentation (42). CP segmentations were refined using a Gaussian mixture model-based algorithm (46), improving on FreeSurfer-derived CP masks (47). Hippocampal subfields (48,49), amygdala nuclei (48,49), thalamic nuclei (50), and brainstem subregions (51) were segmented using established probabilistic atlases. Brain volumes were adjusted for intracranial volume using the proportion method (52). Brain age was estimated in the CDP cohort using brainageR (v2.1) (53), which predicts age from grey matter, white matter, and CSF maps using Gaussian process regression trained on healthy individuals. The brain age gap was calculated by subtracting the chronological age from the brain-predicted age.

### Genotyping and Polygenic Scores

Genomic DNA from venous whole blood was genotyped in both cohorts using the Illumina Global Screening Array v3.0. Genotype calling, quality control, and imputation were performed jointly across cohorts as described elsewhere (54).

Genome-wide (global) scores were computed from genome-wide association study summary statistics for three psychiatric disorders, schizophrenia (55), bipolar disorder (56), and major depressive disorder (57) (polygenic risk scores, PRSs), and for circulating levels of ten immune and neurotrophic proteins implicated in schizophrenia and cerebroventricular biology (polygenic scores, PGSs) (58–63). Posterior single nucleotide polymorphism effect sizes were inferred using PRS-CS with the European 1000 Genomes linkage disequilibrium reference panel (64), and individual-level scores were calculated from imputed genotype dosages in PLINK. Partitioned schizophrenia PRSs were additionally computed within predefined pathway- (65,66) and cell-type-specific gene sets (67,68). Partitioned PRSs were included to test whether liability concentrated in pathways and cell types relevant to cerebroventricular biology, such as CP, ependymal, and vascular cells, is coupled to the signature beyond genome-wide risk. All scores were adjusted for the first ten multidimensional scaling components, and residuals were used in downstream analyses (Supplementary Methods).

### Plasma Protein Measurements

In a subgroup of CDP participants, brain-derived neurotrophic factor (BDNF), neurotrophin-3 (NT-3), β-nerve growth factor (β-NGF), neurofilament light chain (NfL), S100 calcium-binding protein B (S100B), and high-sensitivity C-reactive protein (hsCRP) were quantified in plasma using electrochemiluminescence-based U-PLEX, R-PLEX, and V-PLEX immunoassays (Meso Scale Diagnostics, Rockville, MD, USA; Supplementary Methods).

### Statistical Analysis

#### Multiblock Sparse Partial Least Squares

We used the unsupervised mlr3mbspls toolbox (https://github.com/claravetter/mlr3mbspls) (Figure S1), an extension of the SPLS toolbox (30,69), to identify multivariate associations across five data domains: 1) cerebroventricular (ventricular and CP volumes, combined given their anatomical and physiological interdependence (70) and because CP volume estimates partly depend on ventricular size (71)); 2) cerebral ([sub-]cortical volumes, cortical thickness, and mean curvatures); 3) global genetic (trait-wide PGSs and PRSs); 4) schizophrenia-specific genetic (partitioned schizophrenia PRSs); and 5) clinical (clinical and demographic features).

MBSPLS identifies signatures, or latent variables (LVs), that capture shared variation across the input data domains. Within each signature, each domain feature receives a weight that reflects its contribution. The weighted features of one domain constitute its pattern, and the patterns of one LV together form the signature (Figure S1). For each individual, we calculated a latent score for each pattern by summing their preprocessed feature values, each multiplied by its weight. Cross-pattern coupling for each signature was quantified as the mean absolute correlation (MAC) among its latent scores, which served as the optimization criterion of the MBSPLS algorithm. Model selection used nested 5 × 5-fold cross-validation stratified by diagnostic group. The inner folds were used to tune the domain-specific sparsity, that is, how many features each domain contributes, and the held-out outer folds were used to test the model. The number of signatures was determined using permutation tests: signatures were extracted sequentially, and extraction stopped at the first one that was not significant (α = 0.05). For the final model, sparsity was retuned by five-fold cross-validation on the complete discovery sample. To assess how consistently each feature was selected, the final model was refitted across 500 bootstrap resamples at the tuned sparsity level. Features selected in at least 50% of resamples were considered stable. Only these features were used to calculate latent scores and for external validation; all other weights were set to zero. Generalizability was tested in the validation cohort without refitting: the discovery preprocessing and weights were applied to the MIMICSS data, and cross-pattern coupling (MAC) was tested by permutation. Analyses were performed in R (72). Full details are provided in the Supplementary Methods.

#### Structural Equation Modeling (SEM)

SEM examined relationships among the signature patterns in the full discovery cohort. Because the two genetic patterns (global and partitioned) were strongly correlated (r = 0.72), only the global genetic pattern (hereafter ‘genetic pattern’) was entered, yielding a four-pattern model with the genetic pattern as upstream predictor, the cerebroventricular and cerebral patterns as parallel neuroimaging intermediates with freely estimated residual covariance, and the clinical pattern as outcome. Models were fitted in *lavaan* (v0.6.20) (73) with 5000 bootstrap draws for confidence intervals. Because MBSPLS derives latent scores to maximize their mutual correlation within the same sample, the SEM does not provide independent tests of association. It characterizes the structure of associations within the signature, thereby allowing competing hypotheses to be compared. As this model is saturated (df = 0), its global fit is not informative. We therefore compared it with four alternative models (M1 – M4; Supplementary Methods), each representing a competing hypothesis in which specific paths were removed or constrained, using likelihood-ratio tests and the Akaike information criterion (AIC). If removing these paths significantly worsened model fit, the paths were considered necessary, and the respective hypothesis was not supported. Comparability of the path structure was assessed by multi-group SEM across CDP and MIMICSS, with a joint Wald test of equality across the five structural paths.

#### Exploratory post-hoc association analyses

Cerebroventricular latent scores were compared across HCs, non-treatment-resistant schizophrenia (nonTRS), and TRS using Welch’s ANOVA with Games–Howell post hoc tests. Individuals with SSDs in the upper and lower quartiles of the cerebroventricular latent score were compared for illness duration using Welch’s t-tests.

Plasma protein associations used z-standardized residuals adjusted for age, sex, body mass index, and smoking status, related to pattern latent scores by Spearman correlations, with diagnostic group differences tested via latent score × group interaction models. Associations between the brain age gap and latent scores were tested analogously to the plasma protein analyses, with the brain age gap adjusted for age and sex. P-values were false discovery rate (FDR)-corrected (Benjamini–Hochberg) (74) within each family of tests (Supplementary Methods).

## Results

### A multivariate cerebroventricular signature linking genetic liability, brain morphology, and clinical phenotype

To characterize the cerebroventricular axis, we first asked which genetic, cerebral, and clinical features vary together with cerebroventricular morphology. MBSPLS identified a significant cerebroventricular signature that generalized to the independent validation cohort (permutation p = 0.026; MAC = 0.185). In this signature, larger ventricular and CP volumes loaded together with higher schizophrenia PRSs, widespread cerebral alterations, and a more severe clinical phenotype (Figure 2).

**Figure 2.**
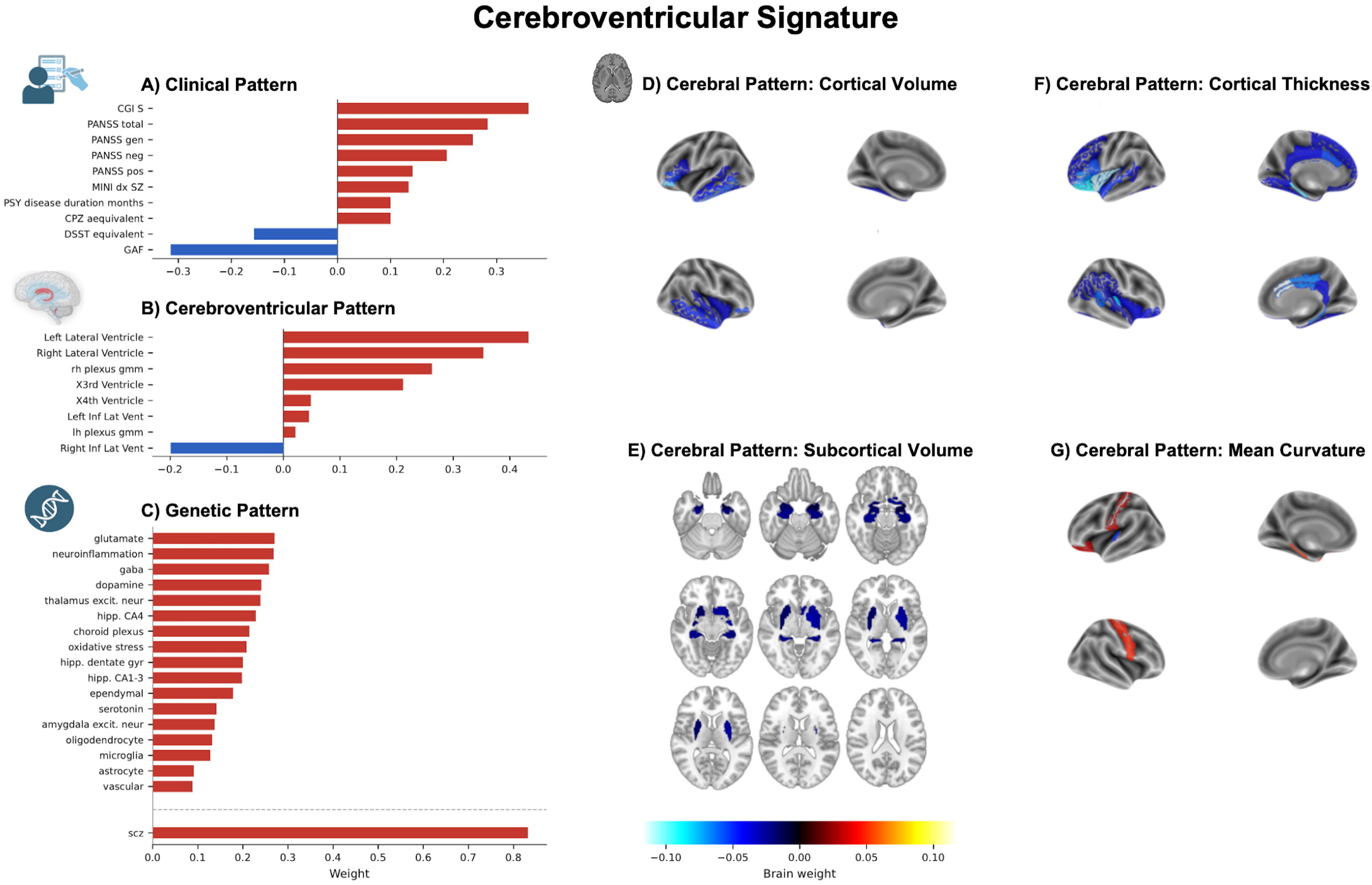
Multivariate cerebroventricular signature linking genetic liability, cerebroventricular morphology, cerebral non-ventricular morphology, and clinical phenotype. Unsupervised multiblock sparse partial least squares (MBSPLS) identified a cerebroventricular signature that showed significant cross-pattern coupling in the independent validation cohort. It captured shared multivariate variation across five prespecified data domains: cerebroventricular, cerebral, global, and partitioned genetic and clinical domains. Component orientation was defined such that higher latent scores corresponded to a more adverse clinical phenotype, as reflected by positive weights on symptom severity and antipsychotic exposure and negative weights on functioning and cognition. Accordingly, weight signs in all other domains should be interpreted relative to this orientation rather than as intrinsically adverse or protective effects. Feature stability was assessed using bootstrap resampling, and features with a bootstrap selection frequency ≥0.50 were retained for visualization and interpretation. (A) Bootstrap-stable clinical pattern weights. Age (weight 0.12) and right rostral middle frontal thickness (−0.03), each selected in exactly 50% of resamples, are not shown. (B) Bootstrap-stable cerebroventricular pattern weights. (C) Bootstrap-stable global and partitioned genetic pattern weights. Bars above the dashed line show schizophrenia polygenic risk scores partitioned by pathway or cell type; the bar below shows the global schizophrenia polygenic risk score. (D–G) Spatial distribution of bootstrap-stable weights for cerebral pattern weights (cortical and subcortical volumes, cortical thickness, and mean curvature). Bars represent sign-aligned bootstrap mean weights. Abbreviations: CA, cornu ammonis; CGI S, Clinical Global Impression–Severity scale; CPZ aequivalent, chlorpromazine equivalent dose; DSST equivalent, Digit Symbol Substitution Test equivalent (Brief Assessment of Cognition in Schizophrenia [BACS] Symbol Coding in the discovery cohort); excit. neur, excitatory neurons; gaba, gamma-aminobutyric acid; GAF, Global Assessment of Functioning; hipp., hippocampal; hipp. dentate gyr, hippocampal dentate gyrus; Left/Right Inf Lat Vent, left/right inferior lateral ventricle; lh/rh plexus gmm, left/right choroid plexus volume (Gaussian mixture model-based segmentation); MINI dx SZ, diagnosis of schizophrenia according to the Mini-International Neuropsychiatric Interview; PANSS, Positive and Negative Syndrome Scale (gen, general; neg, negative; pos, positive); PSY disease duration months, illness duration in months; scz, global schizophrenia polygenic risk score; X3rd/X4th Ventricle, third/fourth ventricle. Created with BioRender.com.

The cerebroventricular pattern comprised higher volumes in the bilateral lateral, third, and fourth ventricles, as well as in the bilateral CP, and a lower volume of the right inferior lateral ventricle. The genetic pattern comprised the schizophrenia PRS as the only one of the 13 global polygenic (risk) scores selected, and all 17 partitioned schizophrenia PRSs, spanning neurotransmitter-, neuroinflammatory-, and oxidative-stress-related pathways, as well as neuronal, glial, and barrier-related cell types (Supplementary Results). The cerebral pattern comprised widespread bilateral reductions in cortical thickness, cortical and subcortical volumes, alongside focal increases in mean curvature. Cortical features clustered in cingulo-insular, frontal, and temporal regions, and subcortical features mainly in the hippocampal formation, amygdala, striatum, and thalamus. The clinical pattern comprised a higher probability of schizophrenia diagnosis, longer illness duration, age, higher symptom severity, and lower cognitive and psychosocial functioning (Figure 2; Table S4).

### Structural equation modeling of relationships among signature patterns

In the primary model (M0), the global genetic pattern was positively associated with the clinical (β = 0.24, p < 0.001) and weakly with the cerebral patterns (β = 0.12, p = 0.048; Figure 3; Table S5.1), but not with the cerebroventricular pattern (β = −0.01, p = 0.902; Figure S3B). Indirect genetic-clinical effects via the neuroimaging patterns were not significant (Table S5.1). The cerebroventricular and cerebral patterns shared substantial variance (residual covariance β = 0.32, p < 0.001), yet each retained an independent positive association with the clinical pattern (β = 0.18, p = 0.010 and β = 0.25, p < 0.001, respectively; Figure 3). Model comparisons allowed us to evaluate competing hypotheses (Figure S4; Table S5.2). A model in which genetic liability was related to clinical phenotype only via brain structure fit significantly worse (M1; Δχ²(1) = 14.70, p < 0.001), as did a model in which cerebroventricular alterations were a mere consequence of cerebral volume loss without an independent clinical association (M3; Δχ²(2) = 8.56, p = 0.014). In contrast, removing the genetic-cerebroventricular path did not worsen the fit (M2; Δχ²(1) = 0.02, p = 0.892) and yielded the lowest AIC (Table S5.3), consistent with cerebroventricular enlargement being independent of genetic liability. Path estimates showed consistent directions in CDP and MIMICSS (Figure S3C), with no evidence for between-cohort differences (multi-group Wald χ² = 1.67, df = 5, p = 0.893).

**Figure 3:**
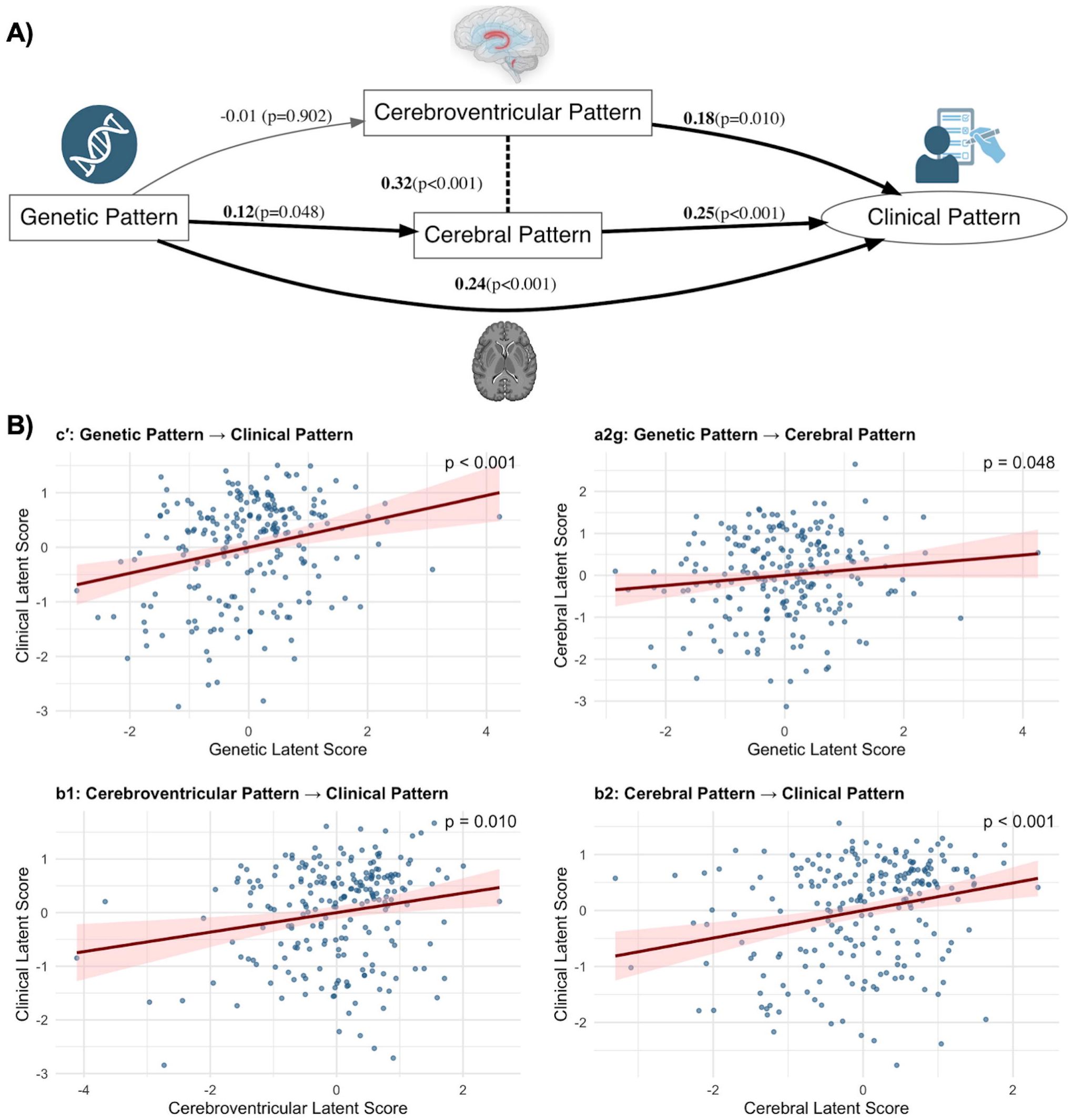
Cross-pattern relationships of the cerebroventricular signature. (A) Structural equation model fitted to signature patterns derived from MBSPLS, summarizing cross-pattern relationships between the genetic pattern, cerebral pattern, cerebroventricular pattern, and clinical pattern in 222 individuals with SSDs and HCs. Solid arrows indicate directional regression paths; the dashed connection indicates residual covariance between the two neuroimaging patterns. Path labels show standardized coefficients (β) with p-values. Genetic liability was positively associated with structural cerebral alterations (cerebral pattern) and with clinical severity (clinical pattern), but not with structural cerebroventricular abnormalities (cerebroventricular pattern). Both neuroimaging patterns were independently associated with clinical severity (clinical pattern), and the cerebral and cerebroventricular patterns were positively correlated. (B) Regression scatter plots for the corresponding significant SEM paths (c′, a2g, b1, b2), illustrating the model-implied associations between the signature patterns. Lines denote fitted regressions with 95% confidence bands. Abbreviations: HCs, healthy controls; MBSPLS, multiblock sparse partial least squares; SEM, structural equation model; SSDs, schizophrenia spectrum disorders. Created with BioRender.com.

To examine whether the neuroimaging patterns reflected a generic index of structural brain aging, we related all signature patterns to the brain age gap. The brain age gap was associated with the cerebroventricular (ρ = 0.23, 95% CI 0.10–0.35, p = 0.003) and cerebral patterns (ρ = 0.19, 95% CI 0.06–0.32, p = 0.011), but not the clinical (ρ = 0.04) or genetic patterns (ρ = −0.06; both p = 0.52) (Figure S5).

### Clinical and biological correlates of the cerebroventricular signature

Having examined how the signature patterns relate to one another, we next asked whether the cerebroventricular pattern is associated with a more adverse illness course, as reflected by treatment resistance and longer illness duration. Higher cerebroventricular latent scores mainly reflect larger lateral and third ventricles and a larger CP (Figure 2B). Cerebroventricular patterns differed across TRS, nonTRS, and HCs (F(2,77.05) = 3.60, p = 0.032), with higher scores in TRS than in HCs (Δz = 0.51, 95% CI 0.01–1.01, p = 0.043), and no differences in the remaining contrasts (p ≥ 0.322) (Figure 4A; Table S6). Among SSD participants, those in the top quartile of the cerebroventricular score distribution (n = 24) had a longer illness duration than those in the bottom quartile (n = 23) (Δ = 72.24 months, 95%CI 0.19–144.29; Welch t = 2.02, p = 0.049) (Figure 4B; Table S7).

**Figure 4:**
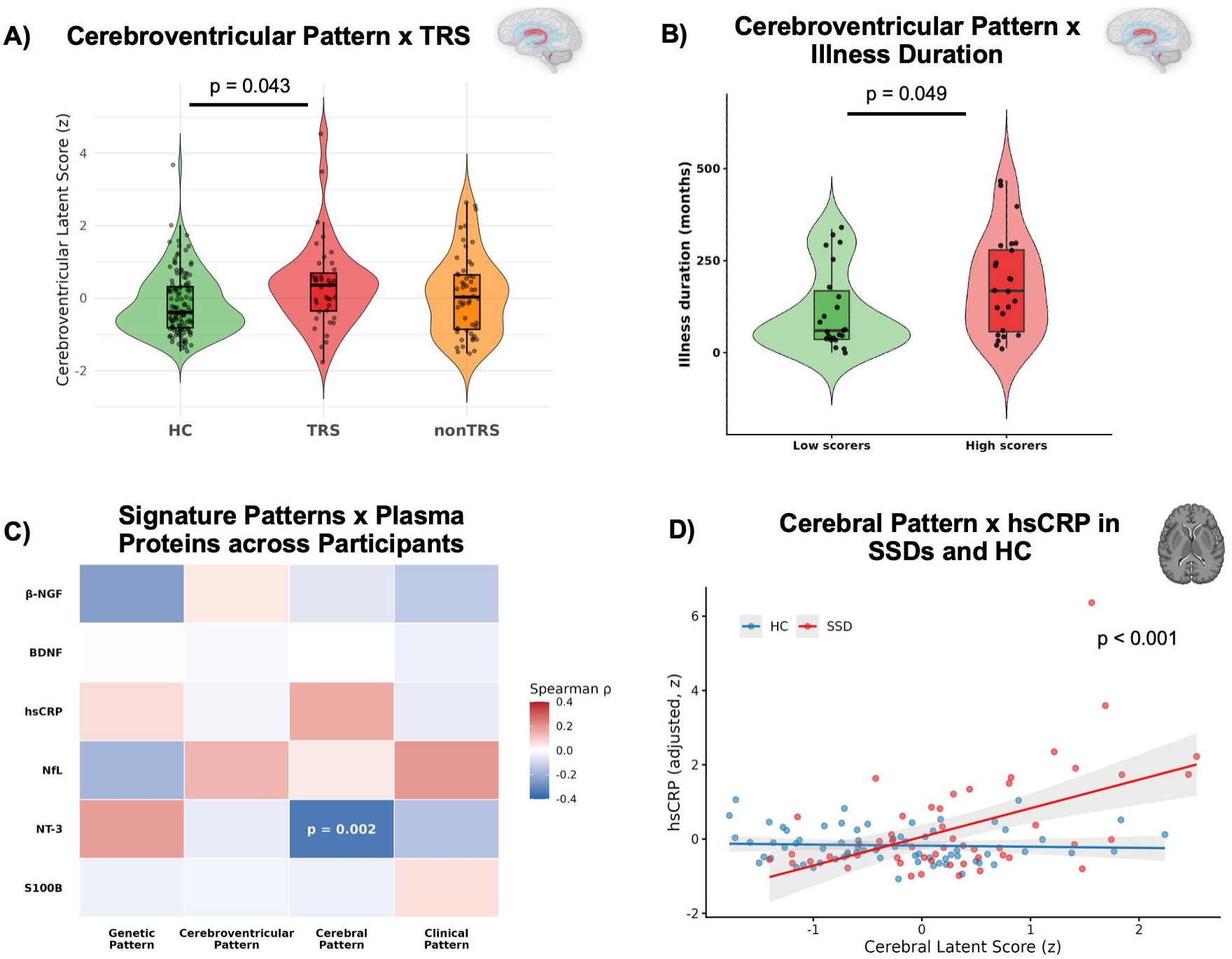
Clinical and biological correlates of the signature patterns. (A) Cerebroventricular latent scores in healthy controls (HC), treatment-resistant (TRS), and non-treatment-resistant schizophrenia (nonTRS); Welch’s ANOVA with Games–Howell post hoc comparisons. (B) Illness duration in SSD participants in the bottom (low scorers) and top (high scorers) quartiles of the cerebroventricular latent score; Welch’s t-test. (C) Spearman correlations between signature patterns and plasma proteins (SSDs and HCs pooled); FDR-corrected p-values shown where p < 0.05. (D) Association between the cerebral latent score and hsCRP in HCs and SSDs; p-value of the FDR-corrected pattern × group interaction. Proteins were adjusted for age, sex, body mass index, and smoking status; latent scores and proteins are z-standardized. Points represent individuals; boxes show median and interquartile range; lines show linear fits with 95% confidence bands. Abbreviations: BDNF, brain-derived neurotrophic factor; β-NGF, beta-nerve growth factor; hsCRP, high-sensitivity C-reactive protein; NfL, neurofilament light chain; NT-3, neurotrophin-3; S100B, S100 calcium-binding protein B; SSD, schizophrenia spectrum disorders. Created with BioRender.com.

To explore peripheral biological correlates, we related all four signature patterns to plasma markers of inflammation (hsCRP), neurotrophic signaling (BDNF, β-NGF, NT-3), and neuronal/glial injury (NfL, S100B). In the pooled sample, no plasma protein was associated with the cerebroventricular pattern (all p ≥ 0.394) (Figure 4C). However, NT-3 was negatively associated with the cerebral pattern (ρ = −0.34, p = 0.002). The association between hsCRP and the cerebral pattern differed between groups (β_int = 0.80, 95% CI 0.46–1.14, p < 0.001), with a positive slope in SSDs (β = 0.77) and none in HCs (β = −0.03) (Figure 4D; Supplementary Results).

## Discussion

We characterized the cerebroventricular axis in SSDs by integrating genetic risk, cerebroventricular and cerebral morphology, and clinical phenotype in a single multivariate model. We identified a data-driven cerebroventricular signature that generalized to an independent patient cohort. In this signature, larger ventricular and choroid plexus volumes co-occurred with higher schizophrenia polygenic risk, widespread cerebral alterations, and a more severe clinical phenotype. Within the signature, the genetic risk was linked to the cerebral and clinical patterns but not to the cerebroventricular pattern, which in turn was associated with clinical severity beyond cerebral alterations. Patients with TRS, but not those without, showed more pronounced cerebroventricular alterations than HCs, and patients with the most pronounced alterations had a longer illness duration. No plasma marker tracked the cerebroventricular pattern, but higher hsCRP was associated with lower cerebral volumes and cortical thickness in patients only. Together, these findings characterize the cerebroventricular axis as a clinically relevant dimension of SSDs that is largely independent of genetic risk, carries information beyond cerebral alterations, and relates to an adverse illness course, a profile compatible with a partly acquired process.

The cerebroventricular pattern of the signature was consistent with ventriculomegaly as one of the most replicated morphological changes in SSDs (2,5,75). Findings on CP volume have been less consistent, with some studies reporting enlargement (19,76–78), and others not (71,79), possibly reflecting differences in populations, segmentation methods, and high inter-individual variability of the CP (80). By jointly modeling CP and ventricular volumes, we captured their shared variation along the cerebroventricular axis. An individual at the upper end of this axis has markedly enlarged lateral and third ventricles, as well as an enlarged CP. This axis was clinically meaningful: larger cerebroventricular volumes loaded together with higher symptom severity and lower cognitive and psychosocial functioning, in line with previous studies (9,10,12,19,78,80). Importantly, the signature generalized to a cohort consisting only of individuals with schizophrenia. Because the discovery sample pooled SSDs and HCs, cross-pattern coupling could in principle have arisen from group differences. Its replication in a patient cohort indicates that it also captures variation within the disorder, a prerequisite for potential use in stratification.

Genetic risk was coupled to the signature through the cerebral and clinical patterns but showed no association with the cerebroventricular pattern. Removing the direct genetic-clinical path in the SEM worsened model fit, indicating that genetic risk relates to clinical phenotype beyond brain structure. Of the global scores, only the schizophrenia PRS contributed to the signature. All 17 partitioned PRSs were consistently selected, but their weights scaled with their overlap with the global schizophrenia PRS, and the scores for CP, ependymal, and vascular gene sets, the strongest candidates for a cerebroventricular-specific signal, did not stand out. The genetic contribution therefore reflects broad, schizophrenia-specific and not pathway-specific liability, and it was expressed in cerebral and clinical alterations, not in cerebroventricular morphology. This does not support a predominantly genetic origin of the cerebroventricular axis and is consistent with twin evidence that ventricular enlargement in schizophrenia is at least partly non-genetic (1) and with evidence that environmental exposures such as infections can affect the CP (81,82). Nevertheless, genetic effects not captured by common-variant PRSs remain possible.

The cerebral pattern, with widespread reductions in cortical thickness and volume, is concordant with large-scale meta-analyses in schizophrenia (83–85). Cerebroventricular and cerebral patterns shared variance, as expected if ventricular enlargement partly reflects surrounding tissue loss. However, an SEM treating cerebroventricular alterations as a mere consequence of cerebral loss (M3) fitted the data worse, and both patterns retained independent associations with the clinical pattern. Both neuroimaging patterns were also associated with a higher brain age gap, as expected, since ventricular volume is a strong predictor of brain-predicted age (26). Yet the brain age gap itself was not significantly associated with the clinical pattern, unlike the cerebroventricular pattern. These data suggest that the clinical relevance of the cerebroventricular axis extends beyond cerebral tissue loss and beyond generic brain aging. Ventricular enlargement is therefore unlikely to be merely a consequence of surrounding parenchymal loss.

The cerebroventricular pattern was also linked to an adverse illness course. Patients with TRS showed more pronounced cerebroventricular alterations than HCs, consistent with reports of ventricular enlargement in poor-outcome schizophrenia (13) and of larger CP volume relating to clinical burden within TRS (20). Patients without TRS did not differ from HCs, but TRS and non-TRS patients did not differ significantly, suggesting a gradient across groups. Patients with the most pronounced cerebroventricular alterations also had an illness duration approximately six years longer than those with the least pronounced changes, but the cross-sectional design cannot separate illness duration from age and cumulative antipsychotic exposure. Whether cerebroventricular alterations predict treatment resistance or disease progression therefore remains to be tested longitudinally (86).

In exploratory analyses of six plasma markers, none was associated with the cerebroventricular pattern. This partly contrasts our earlier report (21) and the association between CP volume and IL-6 reported by Lizano et al. (19). This could be due to our joint modeling of CP and ventricular volumes, differences in CP segmentation and markers measured, and does not necessarily indicate the absence of an immune contribution. Peripheral and central immunophenotypes are frequently discordant in psychosis (87,88), and acquired cerebroventricular process might be driven locally, at the CP, without a clear peripheral signature. Peripheral inflammation instead tracked the parenchymal component of the signature in patients only, consistent with reported links between inflammation and brain structure (89,90), and with a role for low-grade inflammation in brain changes in SSDs (78), possibly via impaired brain barriers (18,91,92). The cerebral pattern was likewise associated with a higher brain age gap in SSDs, so both inflammation- and aging-related variance converged on the parenchymal component in patients. Plasma NT-3 was associated with the cerebral pattern across the pooled sample, suggesting a disease-unspecific mechanism (93). Our findings raise the question of what drives cerebroventricular alterations over the course of the illness. A candidate worth testing is inflammaging, a state of chronic low-grade inflammation combined with immunosenescence, a gradual decline in immune responsiveness (94). SSDs have been proposed to involve a premature form of inflammaging that begins early in life and might be driven by infections and adversity (87). In line with this framework, the signature showed an aging-like brain profile, and in patients, both hsCRP and the brain age gap were linked to the cerebral pattern. The cerebroventricular system is a plausible site for such processes: the CP relays immune signals from the blood into the brain (15). Moreover, in aged mice, immune cells infiltrate the tissue lining the lateral ventricles and reduce neural stem cell proliferation (95), which could contribute to periventricular tissue decline and ventricular enlargement. Schizophrenia genetic liability may thus partly contribute to cerebral alterations, whereas inflammaging-related processes may drive cerebroventricular enlargement over the illness course.

Strengths of this study include the integration of genetic, neuroimaging, and clinical data in the same individuals using an unsupervised, sparse multiblock machine-learning approach, and external validation of the resulting signature in an independent patient cohort acquired on a different scanner. Several limitations should nonetheless be noted. First, the cross-sectional design precludes causal inference, and because the SEM decomposes a signature derived in the same sample, its paths do not constitute independent tests. Second, two analyses relied on smaller samples. The validation cohort included only patients with schizophrenia, so estimates were less precise and generalization to schizoaffective disorder remains to be tested. The plasma analyses were restricted to a subsample in which hsCRP was the only immunological marker, so the absence of peripheral associations with the cerebroventricular pattern should not be interpreted as a lack of immune involvement. Third, TRS was defined by lifetime clozapine treatment, so cerebroventricular changes in TRS may partly reflect clozapine exposure. Finally, findings may not generalize to early psychosis or non-European ancestries.

In conclusion, we identified and externally validated a multimodal cerebroventricular signature in SSDs. Within this signature, cerebroventricular alterations were associated with clinical severity beyond cerebral alterations, linked to treatment resistance and longer illness duration, and not associated with the schizophrenia PRS. These findings characterize the cerebroventricular axis as a clinically relevant and potentially acquired dimension of SSDs. Longitudinal studies with immune phenotyping (86), infection history (96), and direct measures of barrier integrity (97) are needed to test whether inflammaging-related processes underlie cerebroventricular alterations, and whether targeting these could modify the course of illness.

## Data and Code Availability

Analysis code is available on GitHub at https://github.com/claravetter/yakimov-vetter-cerebroventricular-signature-ssd. The MBSPLS toolbox is available at https://github.com/claravetter/mlr3mbspls. Individual-level clinical, genetic, and imaging data cannot be shared publicly because of data protection regulations and the scope of participants’ consent. De-identified data may be made available by the corresponding authors upon reasonable request, subject to ethical approval and a data transfer agreement.

## Data Availability

The analysis code will be made publicly available on GitHub upon publication. The MBSPLS toolbox is available at https://github.com/claravetter/mlr3mbspls. Individual-level clinical, genetic, and imaging data cannot be shared publicly because of data protection regulations and the scope of participants' consent. De-identified data may be made available by the corresponding authors upon reasonable request, subject to ethical approval and a data transfer agreement.

## Acknowledgments

The study was endorsed by the Ministry of Research, Technology and Space (BMFTR) (Bundesministerium für Forschung, Technologie und Raumfahrt) within the setup phase of the German Center for Mental Health (DZPG) (grant: 01EE2503C to AH, and 01EE2503A, 01EE2503F to PF, AS) and was funded by the supplement to BMFTR funding for the German Center for Mental Health (DZPG) by the Bavarian State Ministry for Science and the Arts with the grant for the research project from 2024-2027 “Improving Infrastructures for DZPG and NAKO Cohorts” to P.F.. The study is funded by the EU HORIZON-INFRA-2024-TECH-01-04 project DTRIP4H 101188432 to PF, AS, and FJR. This study was supported by the BMBF with the EraNet project GDNF UpReg (01EW2206) to VY and PF. The procurement of the Prisma 3 T MRI scanner was supported by the Deutsche Forschungsgemeinschaft (DFG, INST 86/1739–1 FUGG). VY was supported by the Residency/PhD track of the International Max Planck Research School for Translational Psychiatry (IMPRS-TP), by the Faculty of Medicine at LMU Munich (FöFoLe Reg.-Nr. 1226/2024), and by the Medical & Clinician Scientist Program (MCSP Reg.-Nr. CS-101) of the Faculty of Medicine, LMU Munich, Germany. JM was supported by the Faculty of Medicine at LMU Munich (FöFoLe Reg.-Nr. 1167) and by the Medical & Clinician Scientist Program (MCSP Reg.-Nr. CS-077) of the Faculty of Medicine, LMU Munich, Germany. LR received a Walter-Benjamin-Fellowship funded by the Deutsche Forschungsgemeinschaft (DFG, German Research Foundation) – project number 540306299. SP was supported by European Union’s Horizon 2020 Research and Innovation Program (Psych-STRATA, GA N° 101057454) and by BMFTR under the frame of the European Partnership for Personalised Medicine, EP PerMed, (omiCSFit, GA N° 101137129 of the EU Horizon Europe Research and Innovation Program). The funders had no role in study design, data collection, analysis, interpretation, or the decision to publish.

## Disclosures

During the preparation of this work, the authors used Claude (Anthropic; Claude Opus 5 and Claude Opus 5.5) to (i) improve the language, readability, and structure of the manuscript; (ii) review, document, and clean analysis code for public release, and write code for selected analyses and figures, as described in the Methods; and (iii) script the layout of the schematic illustrations in Figure 1 and Figure S1. All analyses were designed by the authors. The authors reviewed, verified, and edited all code, outputs, references, and text, and take full responsibility for the content of the publication. The authors declare that they have no biomedical financial interests or potential conflicts of interest regarding the content of this report. AH received paid speakership by Janssen, Otsuka, Lundbeck, and Recordati and was member of advisory boards of these companies and Rovi. PF received paid speakership by Boehringer-Ingelheim, Janssen, Otsuka, Lundbeck, Recordati, and Richter and was member of advisory boards of these companies and Rovi. EW was invited to advisory boards from Recordati, Teva, Rovi and Boehringer-Ingelheim and received paid speakership by Lundbeck and Rovi. All other authors report no biomedical financial interests or potential conflicts of interest.

## Notes

### Author Declarations

This project was conducted within two studies approved by the ethics committee of the Faculty of Medicine, LMU University Hospital, Munich: the Clinical Deep Phenotyping study (CDP; DRKS00024177; project Nos. 20-0528; 22-0035), as discovery cohort, and the Multimodal Imaging in Chronic Schizophrenia Study (MIMICSS; project No. 17-13), as an independent validation cohort.

