## Supplemental File for "Multivariate cerebroventricular signature links genetic risk, cerebral morphology, and clinical phenotype in schizophrenia spectrum disorders"

#### Supplementary Methods

##### Study Participants and Clinical Assessment

This project was conducted within the framework of the multimodal ‘Clinical Deep Phenotyping’ (CDP) study (project numbers: 20-0528 and 22-0035) (1) and the ‘Multimodal Imaging in Chronic Schizophrenia Study’ (MIMICSS) (project number: 17-13) (Figure 1) (2). Both studies were approved by the ethics committee of the Faculty of Medicine, LMU University Hospital, Munich, and were conducted in accordance with the principles of the Declaration of Helsinki. Written informed consent was obtained from all participants. The CDP study (German Clinical Trials Register, DRKS ID: DRKS00024177) was carried out as a cross-sectional add-on to the Munich Mental Health Biobank (project number: 18-716) (3). CDP data were used as the discovery sample, whereas MIMICSS data served as an independent out-of-sample validation sample. In both cohorts, participants were aged 18-65 years, and there was no participant overlap between the discovery and validation cohorts.

Exclusion criteria included concurrent neurological disorders (e.g., multiple sclerosis, dementia, epilepsy), current pregnancy, lactation, or primary psychiatric diagnosis other than schizophrenia or schizoaffective disorder.

For the discovery sample, inpatients and outpatients with schizophrenia or schizoaffective disorder (collectively referred to as schizophrenia spectrum disorders, SSDs) were recruited at the Department of Psychiatry and Psychotherapy, LMU University Hospital, LMU Munich, Germany (Table 1). Healthy controls (HCs) were recruited from the local community via advertisements and announcements on the university hospital website. Participants were included between October 2020 and July 2023. The ‘Mini International Neuropsychiatric Interview’ (M.I.N.I.) (4) was administered to confirm clinical diagnoses and to ensure the absence of current or past mental disorders in HCs.

For the validation sample, individuals with schizophrenia (SCZ) were recruited at the Department of Psychiatry and Psychotherapy, LMU University Hospital, LMU Munich, Germany, between September 2014 and April 2018 (Table S2). The clinical diagnosis was confirmed by two independent, experienced psychiatrists according to the International Statistical Classification of Diseases and Related Health Problems, 10th revision (ICD-10) criteria (5).

Clinical assessment in both studies was carried out as previously described (1,2). Severity of psychopathology was assessed with the Positive and Negative Syndrome Scale (PANSS) (6), and the Clinical Global Impression-Severity (CGI-S) scale (7), and global functioning was assessed with the Global Assessment of Functioning (GAF) scale (8), all administered by trained raters. Cognitive performance was assessed via the Trail Making Test (TMT) (9) and the Brief Assessment of Cognition in Schizophrenia (BACS) (10) in the discovery cohort (CDP). This includes measurement of verbal memory with the BACS Verbal Memory subtest, working memory with the BACS Digit Sequencing subtest, information processing with the BACS Symbol Coding subtest, and cognitive flexibility using the time difference between TMT Part B and Part A. In the validation cohort (MIMICSS), cognitive performance was assessed via the Verbal Learning Memory Test (11) (equivalent to the BACS Verbal Memory subtest), the Digit Symbol Substitution Test (DSST, subtest of the Hamburg-Wechsler Intelligence Test) (12) (equivalent to the BACS symbol coding subtest), the Digit Span Test (DST, subtest of the Hamburg-Wechsler Intelligence Test) (12) (equivalent to the BACS Digit Sequencing subtest), and the Trail Making Test (9). The cognitive assessments were only performed in individuals with a native-speaker level of German. Data on current and past medications, disease duration, concomitant somatic conditions, body mass index (BMI; available only in the CDP dataset), and current smoking status were collected via self-report and medical records.

Current antipsychotic medication was translated into chlorpromazine (CPZ) equivalent doses according to the Defined Daily Dose method (13). Current or prior treatment with clozapine was used as a proxy for treatment-resistant schizophrenia (TRS), as previously suggested for cross-sectional studies (14). Clinical and demographic data were inspected using distribution plots, and potential outliers were checked against the source data to identify implausible or erroneous values before downstream analyses.

#### Cerebral Magnetic Resonance Imaging

All participants underwent cerebral structural magnetic resonance imaging (MRI). T1-weighted magnetic resonance imaging (MRI) scan acquisition in the discovery cohort (CDP) was performed on a 3T Siemens Magnetom Prisma scanner and on a 3T Siemens Magnetom Skyra scanner in the validation cohort (MIMICSS). Scanning protocols are summarized in Table S3. Quality control of the raw T1-weighted images was performed using the automated MRIQC software (15). All images were additionally visually inspected for low image quality and movement artifacts.

Regional brain volumes, cortical thickness, and mean curvature were derived using FreeSurfer (v7.3.2; https://surfer.nmr.mgh.harvard.edu/) (16–18). Parcellation of cortical thickness, cortical volume, and mean curvature was conducted according to the Desikan-Killiany-Tourville (DKT) atlas (16,19,20). Standard subcortical volumes (including cerebroventricular region volumes) were derived from FreeSurfer’s automated segmentation (aseg) using the Gaussian classifier atlas framework (21). Choroid plexus (CP) segmentations were further refined using a lightweight Gaussian mixture model (GMM)-based algorithm (22) to improve the accuracy of FreeSurfer-derived CP masks, given the limitations of native FreeSurfer CP segmentation (23). Hippocampal subfields and amygdala nuclei were segmented using probabilistic ex vivo MRI-based atlases (24,25), thalamic nuclei using an ex vivo MRI/histology atlas (26), and brainstem subregions using a Bayesian probabilistic atlas (27). To account for interindividual differences in head size, all brain volumes were adjusted for intracranial volume employing the proportions method (28), and the adjusted volumes were used in downstream analyses.

Brain age was estimated from the raw T1-weighted images of the CDP cohort using brainageR (v2.1; https://github.com/james-cole/brainageR) (29). BrainageR segments and normalizes the images with SPM12 (30), applying the same preprocessing as used for the model's healthy training data. Grey matter, white matter, and cerebrospinal fluid maps are vectorized, masked (0.3 probability threshold of the average template of the training set), and entered into a Gaussian process regression model trained on healthy individuals aged 18–90 years. The brain age gap was calculated as brain-predicted age minus chronological age, with positive values indicating an older-appearing brain. BrainageR was applied to the T1-weighted images that had passed the quality control described above. Segmentations are visualized with the FSL slicesdir function. We visually inspected the native-space grey matter, white matter, and cerebrospinal fluid segmentations of all participants with extreme age-corrected brain age gaps ($|z| > 2.5$; $n = 7$). No segmentation failures were identified, and all participants were retained. Brain age estimates were available for 217 of the 222 participants of the discovery sample (125 HCs, 92 SSDs).

#### Genotyping, Quality Control, and Imputation of Genetic Data

Genotyping of genomic DNA, isolated from venous whole blood, was conducted in all participants from both cohorts via Illumina’s Global Screening Array (GSA) v3.0 at Life & Brain GmbH, Bonn, Germany. GSA genotype data were processed with Illumina GenomeStudio v2.0.4 (Illumina, San Diego, USA), and genotype calls were obtained.

Genotype quality control and imputation were performed as previously described by our working group (31,32). Genotype quality control was conducted simultaneously for both cohorts at the variant and individual levels using PLINK v1.9/v2 (https://www.cog-genomics.org/plink/1.9/). Variant-level filters included a single nucleotide polymorphism (SNP) call rate > 98%, individual call rate > 98%, minor allele frequency (MAF) > 0.05%, and Hardy–Weinberg equilibrium $p > 0.001$. At the individual level, samples were excluded if duplicates, sex discordance, heterozygosity rates exceeding 3.9 standard deviations, or evidence of non-European ancestry was detected by multidimensional scaling (MDS) analysis. Ancestry structure was assessed with PLINK v1.9 using MDS on a linkage-disequilibrium-pruned set of approximately 70,000 – 90,000 autosomal SNPs, excluding genomic regions with high linkage disequilibrium. Only individuals clustering with the European (EUR) reference population from the 1000 Genomes Project were retained for downstream analyses.

Genotype imputation was carried out simultaneously for both cohorts using the Michigan Imputation Server (33) with the Haplotype Reference Consortium reference panel. After imputation, variants were filtered for imputation quality and allele frequency, excluding SNPs with $R^2 < 0.3$ or MAF < 1%. Following post-imputation quality control, 7,948,189 SNPs remained available for polygenic score (PGS) computation.

#### Computation of Polygenic (Risk) Scores

##### Global polygenic (risk) scores

Global polygenic scores (PGSs) were generated for all participants of both discovery and validation cohorts using trait-specific genome-wide association study (GWAS) summary statistics, as previously described (31). Polygenic risk scores (PRSs) were computed for schizophrenia (34), bipolar disorder (35), major depressive disorder (36), and PGS were computed for immunological and neurotrophic proteins, implicated in the pathophysiology of schizophrenia and/or the cerebroventricular biology (37–42). These include C-reactive protein (CRP) (43), interleukin-1 beta (IL-1$\beta$), interleukin-1 receptor antagonist (IL-1RA), interleukin-6 (IL-6), interleukin-8 (IL-8), interleukin-10 (IL-10), tumor necrosis factor-alpha (TNF-$\alpha$) (44), brain-derived neurotrophic factor (BDNF) (45), beta-nerve growth factor ($\beta$-NGF) (44), and neurotrophin-3 (NT-3) (46). Posterior SNP effect sizes were inferred using PRS-CS with continuous shrinkage priors and the European 1000 Genomes linkage disequilibrium reference panel (47). We applied the fully Bayesian PRS-CS with the auto setting, which automatically estimates the global shrinkage parameter ($\varphi$) (47). Final individual-level scores were calculated from imputed genotype dosage data using PLINK, with SNPs weighted by their PRS-CS-derived posterior effect-size estimates. To account for population structure, each PGS was adjusted for the first ten multidimensional scaling components, and the resulting residuals were used in downstream analyses.

#### Pathway- and cell-type-specific polygenic risk scores

In addition to global PGSs, we computed schizophrenia PRSs restricted to predefined pathway- and cell type-related gene sets to characterize SCZ-associated genetic liability within selected biological domains. Gene sets were chosen to reflect cellular compartments and signaling pathways implicated in schizophrenia pathophysiology and cerebroventricular biology (34,37,48–52). These included the following cell types: astrocytes, oligodendrocytes, microglia, vascular cells, ependymal cells, choroid plexus cells, hippocampal neurons, thalamic excitatory neurons, amygdala excitatory neurons, as well as the following signaling pathways: oxidative stress, neuroinflammation, glutamate, serotonin, dopamine, and gamma-aminobutyric acid (GABA) neurotransmission. Cell type-specific gene sets were derived from a recent psychiatric genomics resource (50) based on the Adult Human Brain Atlas (53), which prioritized human brain cell classes using single-nucleus RNA-sequencing data and GWAS-based heritability enrichment analyses. For each selected cell type, we used genes with high cell-type-specific expression, defined by top-decile expression proportion (TDEP), to capture genes that typify the respective cellular identity and function (50).

Pathway gene sets were derived from two previously published pathway-PRS frameworks in SCZ (48,49). Gene lists for oxidative stress/redox biology and neuroinflammation were based on Pistis et al. (49), who identified pathway-relevant gene sets through Gene Set Enrichment Analysis (GSEA) keyword searches (54), manually curated them for biological relevance, and merged gene sets belonging to the same pathway. Neurotransmitter-related gene lists, including glutamate, GABA, dopamine, and serotonin pathways, were based on Warren et al. (48), who compiled pathway genes from Kyoto Encyclopedia of Genes and Genomes (KEGG) (55), REACTOME (56), and AmiGO (57) searching for neurotransmitter-specific pathway and ontology terms. These curated pathway gene lists were then used to restrict schizophrenia GWAS summary statistics for cell-type- and pathway-specific PRS computation.

Schizophrenia GWAS summary statistics from the European PGC-SCZ3 (34) were restricted to SNPs with available chromosome, base-pair position, alleles, beta coefficients, and standard errors. SNPs were assigned to genes based on their genomic position using NCBI build 37.3 coordinates on the GRCh37/hg19 reference genome (58). Gene boundaries were extended by ±10 kb, and SNPs falling within the extended regions of genes included in each pathway or cell type gene set were retained. Individual-level PRSs were calculated as described above.

#### Plasma Protein Measurements

Plasma samples from a subgroup of participants in the discovery cohort (CDP) who provided informed consent for blood sampling were analyzed using electrochemiluminescence (ECL)-based immunoassays (Meso Scale Diagnostics, Rockville, MD, USA). The following analytes were quantified: brain-derived neurotrophic factor (BDNF), neurotrophin-3 (NT-3), beta-nerve growth factor (β-NGF), neurofilament light chain (NfL), S100 calcium-binding protein B (S100B), and high-sensitivity C-reactive protein (hsCRP). Assays were conducted using the corresponding kits: U-PLEX Human BDNF (ref. K1516WK), R-PLEX Human Neurotrophin-3 (ref. K1519VR), U-PLEX Human β-NGF (ref. K1516DK), R-PLEX Human Neurofilament L (ref. K1517XR), R-PLEX Human S100B (ref. K1512ER), and V-PLEX Human CRP (ref. K151SD). All assays were performed according to the manufacturer’s instructions in Nicolas Glaichenhaus’s lab. Data acquisition was carried out using the V-PLEX® Sector Imager 2400, and analyses were performed with Discovery Workbench 3.0 (MSD). Standard curves were generated using premixed lyophilized standards provided with each kit. Serial twofold dilutions were performed to produce a 13-point calibration curve, with assay diluent used as the blank. Analyte concentrations were calculated from the standard curves using a four-parameter logistic (4-PL) model to convert signal intensity into concentration values. For concentrations below the lower limit of detection (LLOD), values were imputed as half the LLOD. The LLOD for each analyte and plate was defined as the blank signal plus 2 standard deviations.

### Statistical Analyses

The R language in the RStudio environment (59) was used for statistical analyses and visualizations, unless otherwise specified. Sample characteristics were summarized for the CDP discovery and the MIMICSS validation cohorts. Continuous variables are reported as mean ± standard deviation, and categorical variables as counts or percentages. Continuous variables were compared using Welch’s two-sample t-tests, and categorical variables using $\chi^2$ tests or Fisher’s exact tests, as appropriate. The study followed the Strengthening the Reporting of Observational Studies in Epidemiology (STROBE) reporting guideline (Table S1) (60).

#### MBSPLS Analysis Details

##### *Study design and analysis overview*

We performed an exploratory, unsupervised multimodal integration analysis using multiblock sparse partial least squares (MBSPLS) (Figure S1). The goal was to identify latent components that capture shared covariation across heterogeneous data domains (modalities). The analysis workflow comprised (i) assembly of harmonized baseline feature domains, (ii) nested cross-validation for model evaluation, (iii) separate retuning and refitting of the final MBSPLS model on the full discovery dataset, (iv) bootstrap-based stability estimation of feature weights, and (v) out-of-sample projection to an independent validation dataset (MIMICSS).

#### *Data sources and data domains*

Five data domains were included in the unsupervised multiblock integration: 1) a cerebroventricular domain comprising MRI-derived ventricular and choroid plexus volumes; 2) a cerebral non-ventricular domain comprising MRI-derived cerebral volumes, cortical thickness, and mean curvatures; 3) a trait polygenic domain comprising global polygenic scores; 4) a schizophrenia pathway- and cell-type-specific (partitioned) polygenic domain comprising schizophrenia pathway- and cell-type-specific polygenic risk scores; and 5) a clinical domain comprising clinical and demographic variables.

Before cross-validation, clinical feature and participant eligibility filters were applied to the full discovery cohort: features and rows exceeding 30% missingness were removed, as were features with at least 90% of observations in one value category. The row-missingness denominator included the identifier column. The discovery-derived feature schema was applied to MIMICSS. Within the learning graph, categorical encoding, five-nearest-neighbor imputation, and feature scaling were fitted on training partitions and applied to their validation partitions. Thus, fold-fitted transformations should be distinguished from the earlier full-discovery eligibility filters.

#### *Unsupervised MBSPLS: Objective, Constraints, and Extraction.*

We used the *mlr3mbspls* implementation of unsupervised MBSPLS to extract latent components that maximize cross-domain coupling. Let $X_b$ denote the feature matrix for domain b, and $w_b$ the learned sparse weight vector for domain b. For each component, domain-specific latent scores are computed as $t_b = X_b * w_b$. The unsupervised optimization targeted mean absolute cross-domain correlation (MAC), yielding components that emphasize shared structure across domains rather than within-domain variance alone.

Identifiability and parsimony are enforced by domain-wise constraints (unit L2 norm with an L1 bound), and components are extracted sequentially with rank-1 deflation within each domain to orthogonalize successive components at the score level.

##### *Tuning, Model Size, and Final Fit.*

Diagnosis-stratified nested five-by-five-fold cross-validation was completed in the discovery cohort using seed 20250825. Inner folds were used for model training and block-specific sparsity tuning; held-out outer folds were used for model testing. Bootstrap selection was applied to the final model only. For each component, a randomized five-fold search evaluated up to 1,500 candidate vectors of block-specific sparsity constraints using MAC; domain-pair connectivity was not tuned. The final model used for the reported bootstrap summaries and external validation was retuned separately via five-fold cross-validation on the complete discovery cohort and refitted using seed 10. Component retention used fold-specific out-of-sample permutation tests, combined by square-root-sample-size-weighted Stouffer aggregation. A running maximum of successive component p-values governed stopping at alpha 0.05; the implementation retained the first component if stopping occurred there. A maximum of 500 permutations was requested per test, with early stopping enabled.

During the tuning of later components, the data were additionally deflated with component weights estimated from all training participants of that step, so the inner validation folds were not fully independent. This does not affect the first component (LV1), on which all analyses are based.

##### *Resampling-Based Inference and Stability Readouts.*

Weight uncertainty and feature stability were quantified using 500 nonparametric row-bootstrap samples from the preprocessed discovery domains. Each resample was refitted using MBSPLS with the fixed, tuned sparsity constraints; preprocessing and sparsity tuning were not repeated. Components were matched to the reference solution and signs aligned within each domain. Component draws with mean absolute matching score correlation below

0.10 were rejected. Selection frequencies, bootstrap means, and percentile intervals were calculated from accepted matched-component draws. All 500 resamples were retained for both components. Only features with a selection frequency $\geq 0.50$ were used to calculate latent scores; all other weights were set to zero. Cross-pattern coupling (MAC) and its external validation were performed using the full-discovery training weights for these features. The latent scores for the SEM and post hoc analyses were calculated with their bootstrap mean weights (Table S4). In the discovery cohort, the two versions of the scores were nearly identical ($r \geq 0.99$). Bootstrap uncertainty is conditional on the fitted preprocessing and selected sparsity constraints. Component summaries included MAC, cross-domain score correlations, and explained variance; these readouts should be interpreted with their stated weight basis.

#### *Validation on an Independent Cohort and Model Readouts.*

Out-of-sample evaluation applied the discovery-fitted transformations and frequency-filtered training weights to the independent MIMICSS dataset without refitting. MAC summarized coupling across the five latent scores (patterns). External permutation tests requested a maximum of 500 draws with early stopping. For the reported frequency-filtered model, 500 permutations were executed for LV1 and 101 for LV2. The completed-test p-value used (exceedances + 1)/(requested draws + 1); the early-stopped estimate used (exceedances + 1)/executed draws. This gives $p = 13/501 = 0.025948$ for LV1 and $p = 6/101 = 0.059406$ for LV2. Only the cerebroventricular signature (LV1) met the external significance criterion and was taken forward for interpretation and post hoc characterization.

#### *Implementation Notes.*

MBSPLS analyses were performed in R using the *mlr3* ecosystem (*mlr3, mlr3pipelines, mlr3tuning, mlr3cluster),* with data handling via *data.table/dplyr* and plotting via *ggplot2*. The final model corresponding to the reported weights and validation statistics used seed 10. The separate nested cross-validation analysis used seed 20250825. The reproducibility code pins mlr3mbspls version 0.2.7 at commit 7ee7086b74f36e384443c2f88f9b2d741fdf6e42 and specifies R 4.5.1 and dependency versions. This version was identified from the local package history, and a full rerun reproduced the exported results. The toolbox is available at https://github.com/claravetter/mlr3mbspls.

#### Structural Equation Modeling (SEM)

We used structural equation modeling (SEM) in the discovery cohort to examine directional relationships among the identified signature patterns representing schizophrenia genetic liability, cerebroventricular structure, cerebral structure, and clinical phenotype. The model included four standardized latent scores (patterns): the global genetic (hereafter ‘genetic’), cerebroventricular, cerebral, and clinical. The genetic pattern was specified as the upstream predictor, the cerebroventricular and cerebral patterns as parallel intermediate neuroimaging variables, and the clinical pattern as the outcome. The genetic pattern was represented by the global genetic latent score. Pathway-specific genetic latent scores were not included as additional predictors because they were highly correlated with the global genetic latent scores and reflect gene-set-specific partitions of the same underlying schizophrenia PRS signal.

The model was specified as a parallel indirect-effect path model. In the first part, the genetic pattern was used to predict both neuroimaging patterns, estimating its associations with the cerebroventricular ($a_{1g}$) and cerebral (a2g) patterns. In the second part of the model, the clinical pattern was modeled as a function of the genetic, cerebroventricular, and cerebral patterns. This estimated the direct association between the genetic and clinical patterns after accounting for both neuroimaging patterns ($c'$), as well as the independent associations of the cerebroventricular ($b_1$) and cerebral ($b_2$) patterns with the clinical pattern. Because the two neuroimaging-derived latent scores were expected to share variance beyond that explained by the genetic pattern, their residual covariance was freely estimated ($\varepsilon_{1i} \leftrightarrow \varepsilon_{2i}$).

Formally, the model was specified as follows:

$$\text{Cerebroventricular Pattern}_i = \alpha_1 + a_{1g}\text{Genetic Pattern}_i + \varepsilon_{1i}$$

$$\text{Cerebral Pattern}_i = \alpha_2 + a_{2g}\text{Genetic Pattern}_i + \varepsilon_{2i}$$

$$\text{Clinical Pattern}_i = \alpha_3 + c'\text{Genetic Pattern}_i + b_1\text{Cerebroventricular Pattern}_i + b_2\text{Cerebral Pattern}_i + \varepsilon_{3i}$$

The cerebroventricular and cerebral indirect pathways were defined as $a_{1g}b_1$ and $a_{2g}b_2$, respectively. The total indirect association was defined as $a_{1g}b_1 + a_{2g}b_2$, and the total genetic–clinical association as $c' + a_{1g}b_1 + a_{2g}b_2$. Direct and indirect effects refer to model-implied statistical pathways and were not interpreted as evidence of causal mediation, given the observational and cross-sectional design.

The model was estimated in R using the *lavaan* package. Full-information maximum likelihood was used to account for missing data under the missing-at-random assumption. The exogenous genetic latent score was treated as a random variable rather than a fixed effect, allowing its mean and variance to be estimated within the model and enabling full-information maximum likelihood estimation in the presence of missingness on exogenous variables. Standard errors and confidence intervals were obtained using non-parametric bootstrapping with 5000 bootstrap draws. Bias-corrected and accelerated bootstrap confidence intervals were extracted for model parameters and model-defined indirect effects. All latent scores (patterns) were standardized before model fitting. Accordingly, standardized path coefficients can be interpreted as the expected change in the dependent latent score per one standard-deviation increase in the predictor latent score, conditional on the other predictors included in the respective equation. The SEM was designed to characterize relationships among the patterns of the cerebroventricular signature as derived, not to estimate effects adjusted for external confounders. Age and sex were candidate features of the clinical domain and were therefore given the opportunity to enter the signature during MBSPLS. Age was a borderline feature of the clinical pattern (selected in 50% of resamples, weight 0.12; Table S4), so adjusting for it would remove part of the construct under study. Sex did not survive frequency filtering, indicating that it did not contribute to the cross-pattern covariation captured by the signature (Table S4). Accordingly, no additional covariates were included, and path estimates describe associations among the signature patterns rather than covariate-adjusted effects. For each path, we report standardized estimates, standard errors, z-scores, p-values, and 95% confidence intervals.

The specified SEM was saturated (just-identified) with zero degrees of freedom. This reflected the a priori path structure of interest and avoided imposing artificial zero constraints on theoretically relevant associations. As a saturated model reproduces the observed covariances exactly, its global fit is not informative. Inference focused on prespecified path estimates, indirect effects, bootstrap confidence intervals, and explained variance.

Because the fit of the primary model (M0) could not be evaluated, we examined whether its paths were required by comparing it with nested alternative models, each representing a competing interpretation of the signature. In each alternative model, the paths that the respective interpretation predicts to be absent were constrained to zero. If this constraint significantly worsened model fit, the constrained paths were considered necessary, and the corresponding interpretation was not supported. Four alternative models were specified (Table S5.2): M1 omitted the direct path from the genetic to the clinical pattern. This model corresponds to an endophenotype account, in which genetic liability relates to clinical phenotype exclusively via brain structure. M2 omitted the path from the genetic to the cerebroventricular pattern, testing whether cerebroventricular volume changes are independent of genetic liability. M3 represented the account that ventricular enlargement is a passive consequence of surrounding parenchymal loss. The cerebroventricular pattern was therefore regressed on the cerebral pattern, replacing the residual covariance between the two neuroimaging patterns. Neither the genetic–cerebroventricular path nor the cerebroventricular–clinical path was estimated, and the residual covariance between the cerebroventricular and clinical patterns was fixed to zero. The cerebroventricular pattern thus had no association with the clinical pattern beyond that conveyed by the cerebral pattern. M4 omitted the paths from the genetic pattern to both neuroimaging patterns. It extends the constraint of M2 to the cerebral pattern and was included to assess whether the genetic association with the cerebral pattern was required.

All models were fitted to the same standardized signature latent scores of the discovery cohort ($n = 222$) using maximum likelihood with full-information handling of missing data. As M0 is saturated, the $\chi^2$ statistic of each alternative model equals the likelihood-ratio test against M0, with degrees of freedom equal to the number of constrained parameters. Models were further compared using the Akaike information criterion (AIC), specified as the primary criterion, and the Bayesian information criterion (BIC). AIC was preferred because BIC penalizes additional parameters more strongly and therefore tends to favor omitting small effects at moderate sample sizes. We report differences relative to M0 (ΔAIC, ΔBIC; negative values indicate better fit after accounting for model complexity) and Akaike weights, which express the relative support for each model within the candidate set (Table S5.3). Reported estimates of the primary model are based on bootstrap standard errors (Table S5.1).

Path directions were specified a priori. With cross-sectional data, models in which the directions among the neuroimaging and clinical patterns are reversed are statistically equivalent to the specified model and cannot be distinguished by model fit; the model comparison therefore does not establish causal direction. Directions from the genetic pattern were specified on the basis that genotype precedes phenotype. As the constraint in M2 concerned a path already estimated close to zero in M0, the favorable fit of M2 is descriptive and does not constitute an independent test of the dissociation. Finally, all models were fitted to latent scores optimized by MBSPLS for cross-domain covariance within the same sample. The model comparison therefore characterizes how the signature decomposes, rather than testing its structure independently.

To assess whether the SEM path structure generalized to the independent validation cohort (MIMICSS), we fitted a multi-group SEM including CDP and MIMICSS. The same structural model was specified for both cohorts, with all five directional paths estimated separately for each cohort, including the residual covariance between the cerebroventricular and cerebral patterns. Latent scores were z-standardized within the cohort before model fitting. A configural model with freely estimated paths was first fitted, followed by a multi-parameter Wald test jointly evaluating equality of the five structural paths across cohorts. Cohort-specific indirect and total associations were derived using the same definitions as in the discovery-cohort model, with bootstrap confidence intervals based on 5000 bootstrap draws.

#### Clinical characterization of the cerebroventricular pattern

To further characterize the clinical relevance of the MBSPLS-derived cerebroventricular pattern, we conducted post hoc analyses in the discovery cohort. Cerebroventricular latent scores were compared across HCs, TRS, and nonTRS using Welch’s ANOVA, followed by Games–Howell post-hoc tests to account for unequal group sizes, variance heterogeneity, and multiple pairwise comparisons. TRS status was available for 92 of 94 participants. To examine whether pronounced cerebroventricular alterations were associated with longer disease duration, we compared individuals with SSDs with high versus low cerebroventricular latent scores. High and low scorers were defined as participants in the upper and lower quartiles of the cerebroventricular score distribution, respectively. Illness duration was compared between high and low cerebroventricular scorers using Welch’s t-tests.

#### Exploratory post-hoc association analyses

We additionally explored associations between MBSPLS latent scores and plasma protein markers implicated in the pathophysiology of SSDs. Before association analyses, protein concentrations were residualized for age, sex, body mass index, and smoking status using linear regression. The resulting residuals were z-standardized and used in all downstream analyses. Associations between covariate-adjusted, z-scored protein residuals and latent scores from the genetic, cerebroventricular, cerebral, and clinical patterns were assessed using Spearman rank correlations in the discovery cohort, including both participants with SSDs and HCs. To test whether associations between plasma protein concentrations and latent scores differed between SSD participants and HCs, we fitted linear interaction models for each latent score–protein pair. In these models, the covariate-adjusted, z-scored protein residual was entered as the dependent variable, with latent score, diagnostic group, and their interaction as predictors. The interaction term quantified the difference in pattern–protein association between SSD participants and HCs. Benjamini–Hochberg FDR correction was applied separately across the 24 protein correlations and the 24 interaction tests.

Consistent with recommended practice (61) and our plasma protein analyses, the brain age gap was regressed on age and sex in the pooled sample, and the standardized residuals were used in all analyses. Latent scores were oriented as in the main analyses, with higher cerebroventricular scores indicating larger volumes. Associations between the adjusted brain age gap and the clinical, cerebral, cerebroventricular, and global genetic latent scores were assessed with Spearman correlations in the pooled sample. Group differences in these associations were tested using linear regression models that included the standardized latent score, diagnostic group (HC as reference), and their interaction. Group-specific slopes were derived from each model. Brain age analyses were restricted to the discovery sample. P-values were adjusted separately across the four brain-age correlations and four interaction terms using the Benjamini–Hochberg FDR procedure (62).

### Supplementary Results

#### Sample characteristics

The discovery cohort (CDP) comprised 222 participants: 94 individuals with SSDs and 128 HCs (Table 1) Compared with the HC group, the SSD group was older (39.35 ± 10.15 vs 33.77 ± 12.30 years) and had a higher BMI (28.06 ± 5.10 vs 23.29 ± 3.50), with a higher proportion of males (64:30 vs 60:68) and more current smokers (47:46 vs 13:113) (Table 1). In the CDP cohort, SSD participants had substantially higher symptom severity on the PANSS (total 51.78 ± 13.96 vs 31.46 ± 2.39 in HCs) and lower functioning (GAF 54.73 ± 11.21 vs 90.82 ± 6.01) and showed a mean illness duration of 155.61 ± 113.99 months and a mean duration of untreated psychosis of 23.09 ± 35.08 months. Mean chlorpromazine equivalents were 349.77 ± 254.13 mg. Diagnostically, SSD cases were split between schizophrenia (65%) and schizoaffective disorder (35%).

The validation cohort (MIMICSS) included 42 individuals with schizophrenia (Table S2). Participants had a mean age of 36.00 ± 12.31 years, were predominantly male (33:9), and 56% were current smokers (23:18). Clinical severity was numerically higher than in CDP SSDs on average (PANSS total 61.62 ± 14.96), and the participants had a mean illness duration of 111.71 ± 123.67 months. Mean chlorpromazine equivalents were 519.57 ± 340.37 mg, and the mean GAF score was 54.29 ± 9.04.

#### A multivariate cerebroventricular signature linking genetic liability, brain morphology, and clinical phenotype

Conditional bootstrap resampling identified a frequently selected LV1 feature set (score threshold ≥0.50) (full feature-level weights and selection frequencies in Table S4). The cerebroventricular signature (LV1) showed a clear cross-pattern coupling (mean absolute cross-pattern correlation [MAC] ≈ 0.24) with pattern-wise variance explained concentrated in the clinical (≈ 45%) and cerebroventricular (≈ 35%) patterns, with additional contributions from the partitioned genetic pattern (≈ 27%), the cerebral pattern (≈ 15%), and the global genetic pattern (≈ 11%). Cross-pattern latent score correlations further indicated that the global genetic pattern covaried with the cerebral and clinical patterns, but not the cerebroventricular pattern. The cerebroventricular pattern covaried with the non-ventricular cerebral pattern.

Of the 13 global scores, only the schizophrenia PRS was selected in LV1. The PRSs for bipolar disorder and major depressive disorder and all ten protein PGSs were not. All 17 partitioned schizophrenia PRSs were selected. Their correlations with the global schizophrenia PRS ranged from $r = 0.23$ to $0.54$ (median correlation among partitioned PRSs, $r = 0.18$), and their LV1 weights scaled with this overlap (Spearman $\rho = 0.79$, $p < 0.001$, $n = 17$). Scores that shared the most variance with the global PRS (neuroinflammation, oxidative stress, glutamate, dopamine, GABA) carried the largest weights, whereas those for the CP, ependymal, and vascular gene sets did not stand out.

A second signature (LV2) did not reach statistical significance in the validation cohort (permutation $p = 0.059$; MAC = 0.203) and was not interpreted (Figure S2; Table S4).

#### Associations of signature patterns with the brain age gap

Brain age estimates were available for 217 of 222 CDP participants (125 HCs, 92 SSDs). In the pooled sample, the age- and sex-adjusted brain age gap was positively associated with the cerebroventricular ($\rho = 0.23$, 95% CI 0.10–0.35, $p = 0.003$) and cerebral patterns ($\rho = 0.19$, 95% CI 0.06–0.32, $p = 0.011$), but not with the genetic ($\rho = -0.06$, $p = 0.516$) or clinical patterns ($\rho = 0.04$, $p = 0.516$) (Table S8; Figure S5). Group × latent score interaction models showed that the association with the cerebral pattern differed between groups ($\beta_{int} = 0.52$, 95% CI 0.25–0.79, $p < 0.001$); it was present in SSDs (slope = 0.49, $p < 0.001$) but not in HCs (slope = −0.03, $p = 0.758$) (Table S9; Figure S6). The association with the cerebroventricular pattern was present in both groups (HCs: slope = 0.21, $p = 0.034$; SSDs: slope = 0.46, $p < 0.001$), and the group difference did not survive FDR correction ($\beta_{int} = 0.25$, $p = 0.071$). The interaction for the clinical pattern ($\beta_{int} = 1.39$, $p = 0.010$) reflected a negative slope in HCs (slope = −1.16, $p = 0.014$), whose clinical latent scores spanned a narrow range, and no association in SSDs (slope = 0.23, $p = 0.129$). It was therefore not interpreted. The genetic pattern showed no group-dependent association ($\beta_{int} = 0.05$, $p = 0.738$).

### Associations of signature patterns with plasma proteins

Plasma protein data were available for 122 participants (121 for β-NGF). Protein concentrations were adjusted for age, sex, BMI, and smoking status in all CDP participants with protein data. In the pooled sample, NT-3 was negatively associated with the cerebral latent score ($\rho = -0.34$, $p = 0.002$). No other pattern–protein correlation survived FDR correction across the 24 tests (all $p \geq 0.080$), and no protein was associated with the cerebroventricular pattern (all $p \geq 0.394$) (Table S10; Figure 4C, Figure S7). Nominal associations before correction involved the genetic pattern with β-NGF ($\rho = -0.25$, $p = 0.007$), NfL ($\rho = -0.18$, $p = 0.046$) and NT-3 ($\rho = 0.18$, $p = 0.049$), and the clinical pattern with NfL ($\rho = 0.19$, $p = 0.033$).

Two of the 24 pattern × group interactions survived FDR correction (Table S11; Figure S8). The association between hsCRP and the cerebral latent score differed between groups ($\beta_{int} = 0.80$, 95% CI 0.46–1.14, $p < 0.001$), with a positive slope in SSDs (slope = 0.77, $p < 0.001$) and none in HCs (slope = −0.03, $p = 0.793$). The association between S100B and the genetic pattern also differed between groups ($\beta_{int} = -0.58$, 95% CI −0.97 to −0.19, $p = 0.046$), with a negative slope in SSDs (slope = −0.40, $p = 0.004$) and no association in HCs (slope = 0.18, $p = 0.216$). No interaction involving the cerebroventricular pattern was significant (all $p \geq 0.385$).

### Supplementary Figures

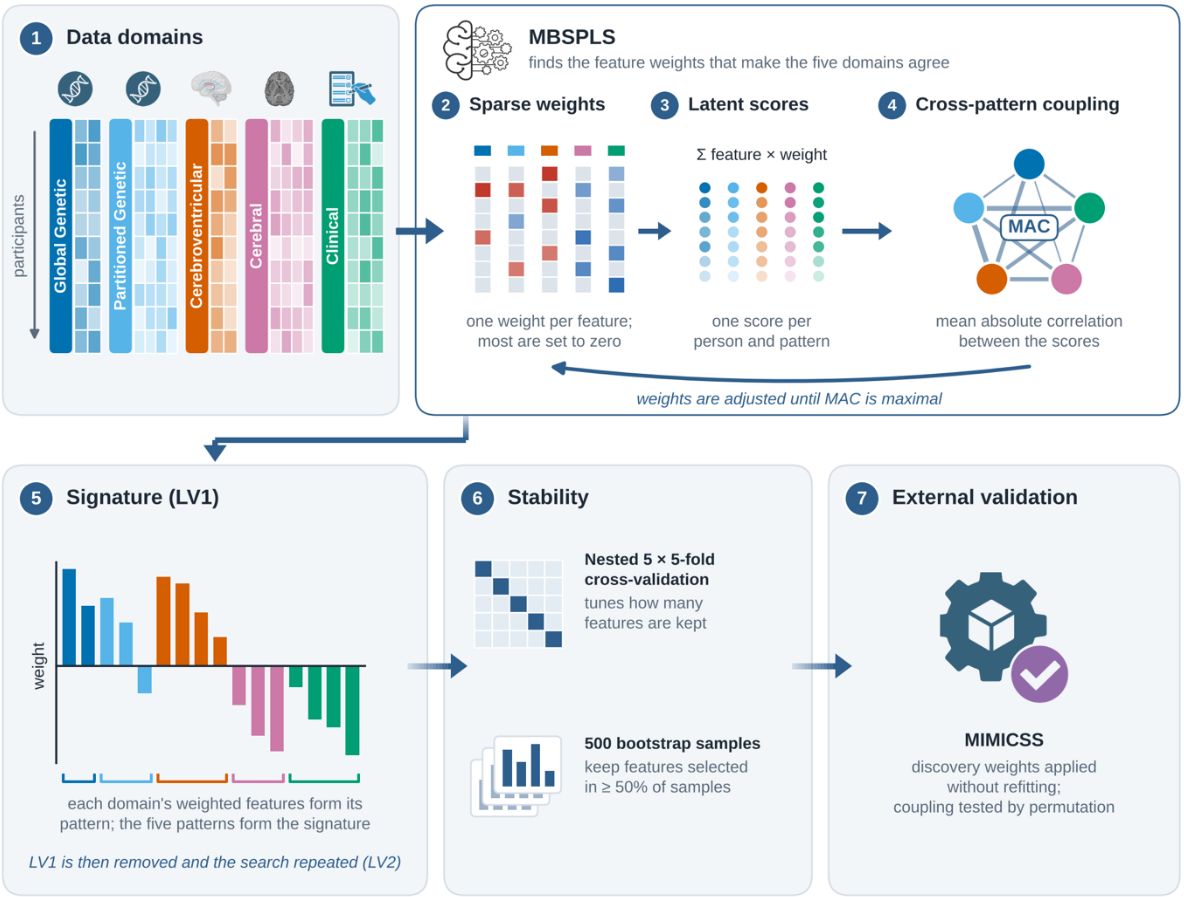


**Figure S1. Schematic overview of the multiblock sparse partial least squares (MBSPLS) analysis.**

(1) Five data domains (global genetic, partitioned genetic, cerebroventricular, cerebral, and clinical) were measured in the same participants, with a different number of features in each domain. (2) MBSPLS assigns each feature a weight, and sparsity constraints set most weights to zero. (3) For each participant, a latent score is calculated per pattern as the sum of their feature values multiplied by the corresponding weights. (4) Cross-pattern coupling is quantified as the mean absolute correlation (MAC) between the latent scores. The weights are adjusted iteratively until MAC is maximal. (5) The weighted features of each domain form its pattern, and together the five patterns form a signature (latent variable, LV). After LV1 is extracted, it is removed from the data, and the search is repeated to identify further signatures (LV2). (6) Sparsity was tuned with nested 5 × 5-fold cross-validation, and feature stability was assessed in 500 bootstrap samples; features selected in at least 50% of samples were considered stable. (7) The discovery preprocessing and weights were applied to the validation cohort (MIMICSS) without refitting, and cross-pattern coupling was tested by permutation. Weights, scores, and bars are schematic and do not show study data. Abbreviations: MBSPLS, multiblock sparse partial least squares; LV, latent variable; MAC, mean absolute correlation; Layout scripted with Claude Opus 5.5 (Anthropic); icons from BioRender.com.

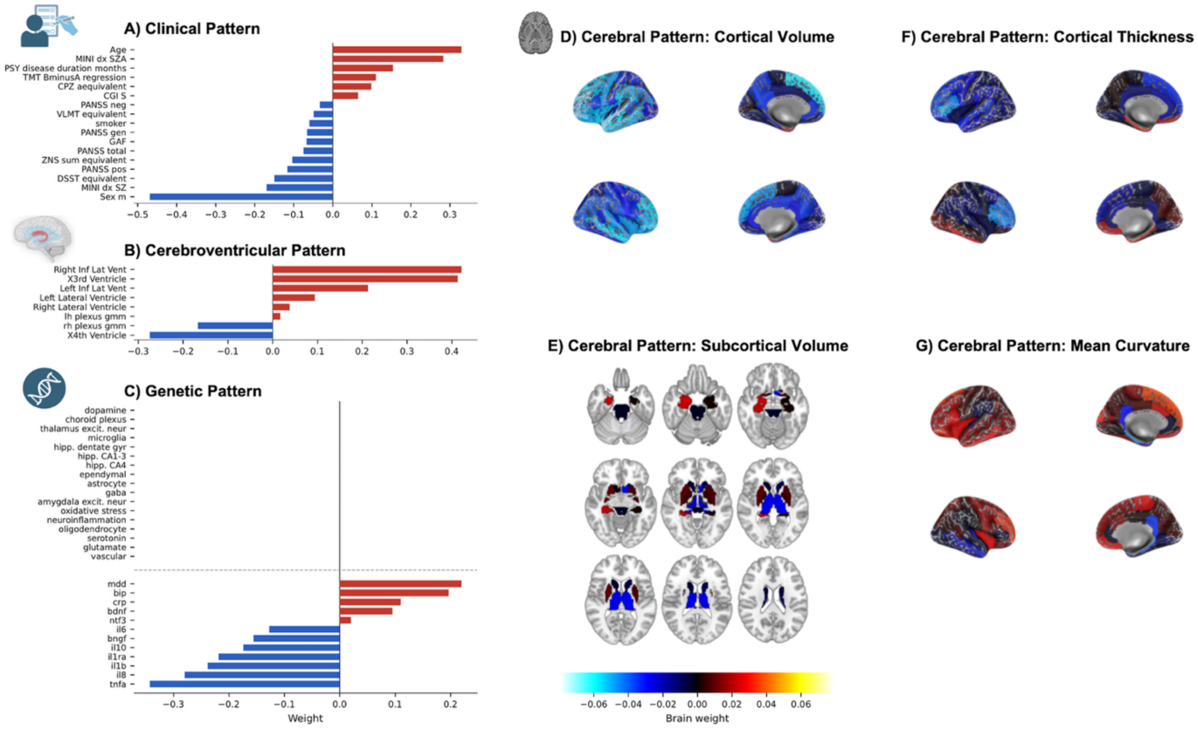


**Figure S2: Second multivariate signature (LV2).**

MBSPLS weights of the second signature (LV2), extracted after the first signature (LV1, Figure 2) was removed, across the five data domains. LV2 did not show significant cross-pattern coupling in the independent validation cohort (MIMICSS). It is therefore shown for completeness only and was not interpreted. Features with a bootstrap selection frequency ≥0.50 are shown. Weight signs show only which features vary together or in opposition. (A) Clinical pattern weights. (B) *Cerebroventricular* pattern weights. (C) Global and partitioned genetic pattern weights. (D–G) Spatial distribution of cerebral pattern weights for cortical volume, subcortical volume, cortical thickness, and mean curvature. Bars show sign-aligned bootstrap mean weights.

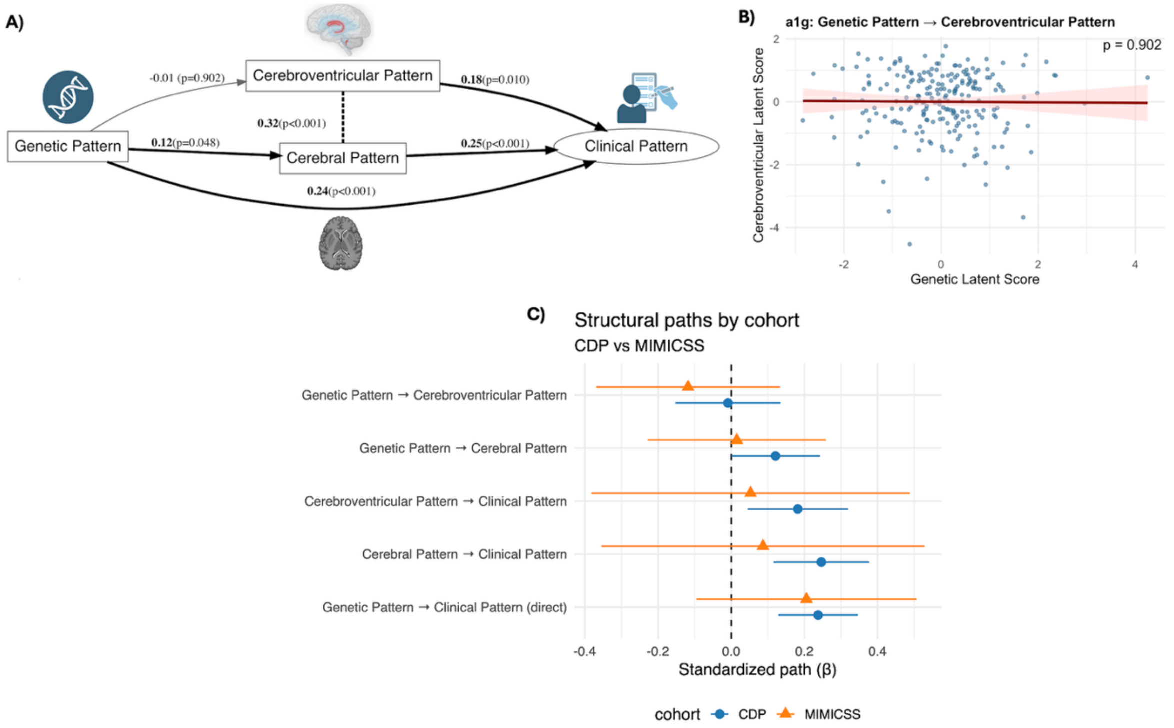


**Figure S3: Structural equation model (SEM) of signature patterns and validation of structural paths.**

(A) Structural equation model fitted to patterns derived from the cerebroventricular signature, summarizing cross-pattern relationships between the genetic, cerebral, cerebroventricular, and clinical patterns in 222 individuals with SSDs and HCs. Solid arrows indicate directional regression paths; the dashed connection indicates residual covariance between the two neuroimaging patterns. Path labels show standardized coefficients ($\beta$) with p-values. Genetic liability was positively associated with structural cerebral alterations (cerebral pattern) and with clinical severity (clinical pattern), but not with structural cerebroventricular abnormalities (cerebroventricular pattern). Both neuroimaging patterns were independently associated with clinical severity (clinical pattern), and the cerebral and cerebroventricular patterns were positively correlated. (B) Regression scatter plot for the corresponding SEM paths (a1g), illustrating the model-implied relationship between the genetic pattern and the cerebroventricular pattern. Lines denote fitted regressions with 95% confidence bands. (C) Forest plot comparing cohort-specific standardized SEM path coefficients ($\beta$) for each structural regression path in the discovery CDP cohort (blue circles) and the independent MIMICSS validation cohort (orange triangles). Points represent standardized estimates and horizontal lines indicate 95% confidence intervals; the vertical dashed line marks the null effect ($\beta = 0$). Overall, path estimates were directionally comparable across cohorts, with wider confidence intervals in MIMICSS, and a robust Wald test indicated no evidence for overall between-cohort differences in structural paths ($\chi^2(5)=1.67$, $p=0.893$). Abbreviations: SEM, structural equation model; MBSPLS, multiblock sparse partial least squares. Created with Biorender.com.

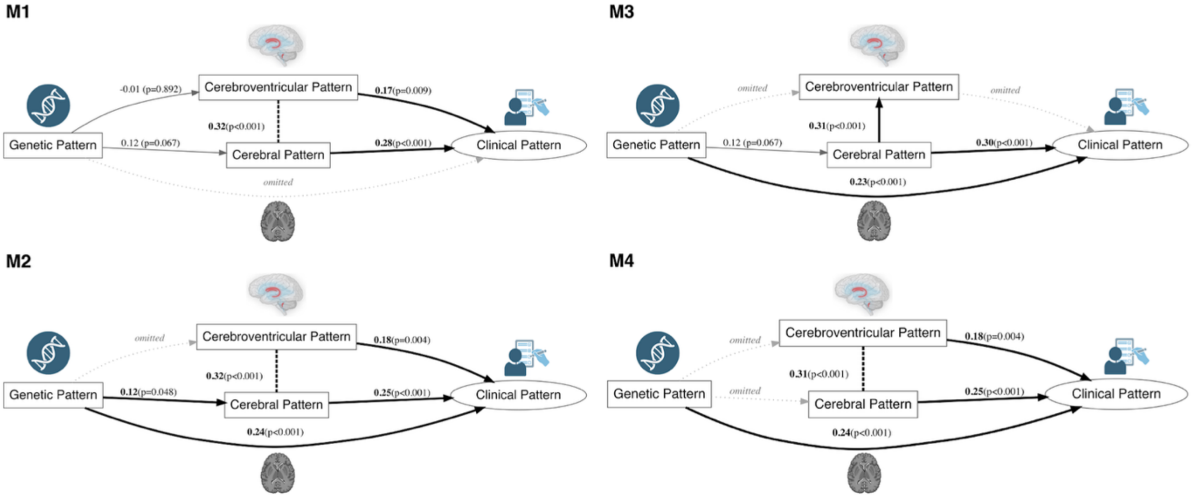


**Figure S4. Alternative structural equation models.**

Each model was derived from the primary model (Figure 3A) by removing paths in accordance with a competing hypothesis (CDP; SSDs and HCs pooled, $n = 222$). M1: the genetic pattern relates to the clinical pattern only via the neuroimaging patterns (direct genetic → clinical path omitted). M2: the cerebroventricular pattern is unrelated to the genetic pattern (genetic → cerebroventricular path omitted). M3: ex vacuo account, in which cerebroventricular alterations are secondary to cerebral volume loss (directed cerebral → cerebroventricular path in place of the residual covariance; genetic → cerebroventricular and cerebroventricular → clinical paths omitted). M4: no genetic–neuroimaging association (both genetic → neuroimaging paths omitted). Values are standardized path coefficients with p-values based on maximum likelihood standard errors. Bold lines indicate $p < 0.05$, dashed lines residual covariances, and dotted grey lines omitted paths. Parameter estimates are given in Table S5.2, and model fit and likelihood-ratio tests against the primary model in Table S5.3.

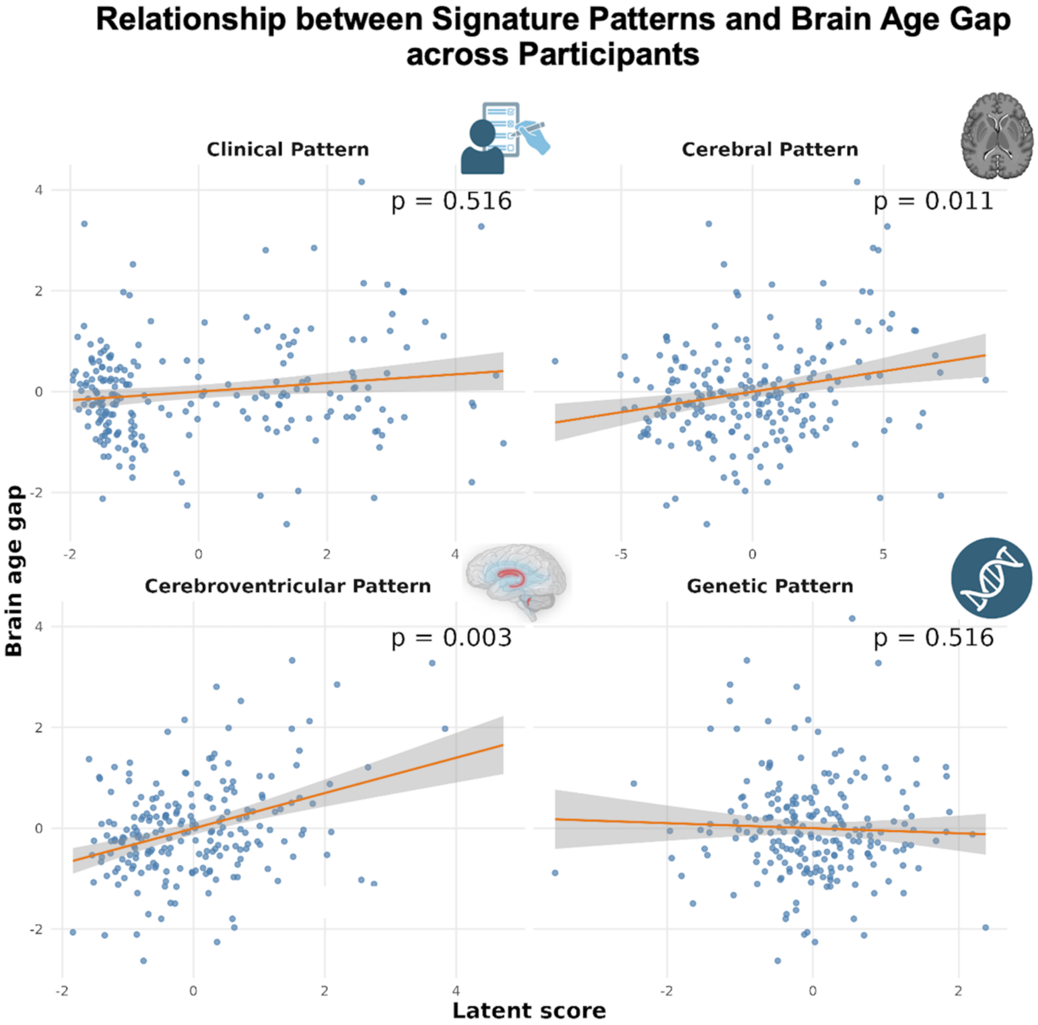


**Figure S5: Associations between signature patterns and the brain age gap across participants.** Scatterplots of the age- and sex-adjusted brain age gap (z-standardized) against MBSPLS-derived patterns in the pooled sample (SSDs and HCs; $n = 217$). Lines show linear fits with 95% confidence intervals. P values refer to Spearman rank correlations, FDR-corrected across the four patterns. Created with BioRender.com.

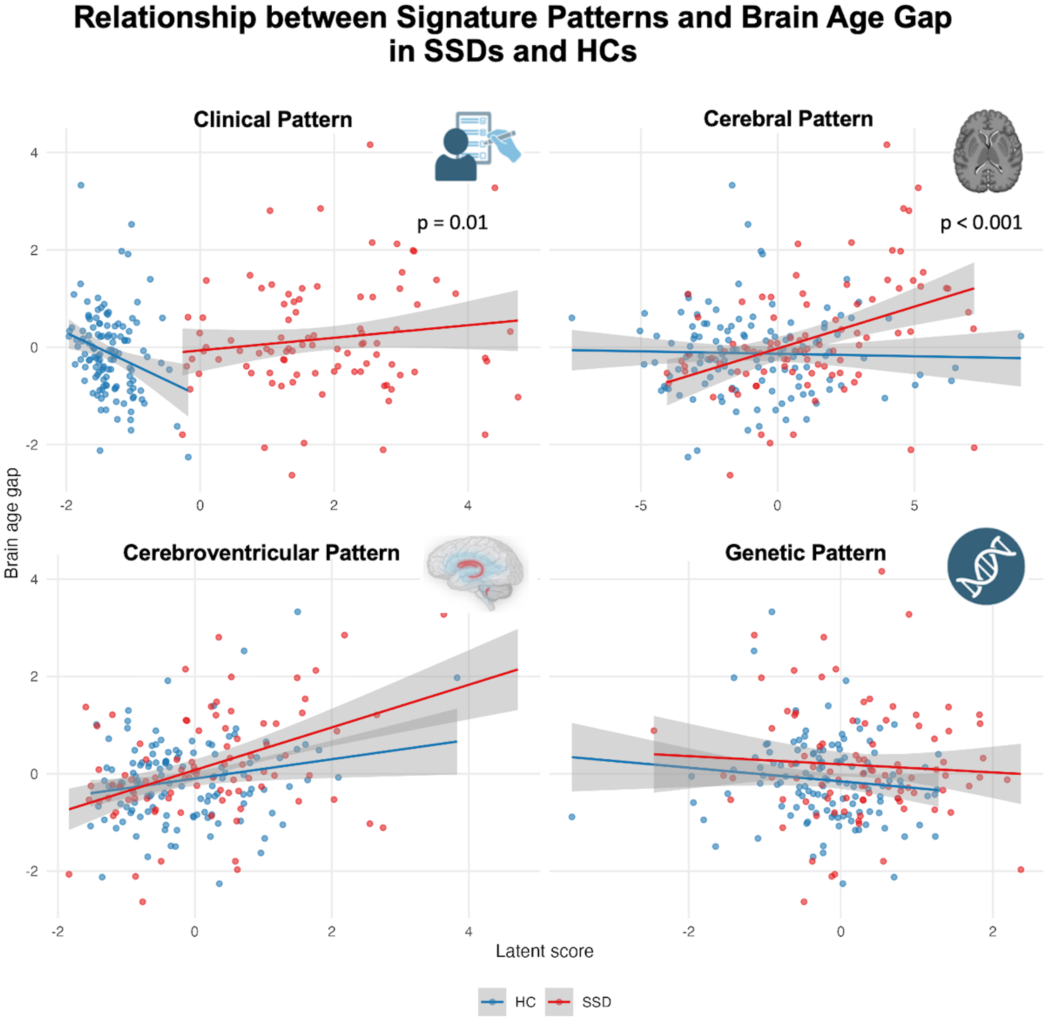


**Figure S6: Group-specific associations between signature patterns and the brain age gap.**
Scatterplots of the age- and sex-adjusted brain age gap (z-standardized) against MBSPLS-derived patterns in HCs (blue; $n = 125$) and SSDs (red; $n = 92$). Lines show group-specific linear fits with 95% confidence intervals. P values refer to FDR-corrected group × latent score interaction terms and are shown where significant. Created with Biorender.com.

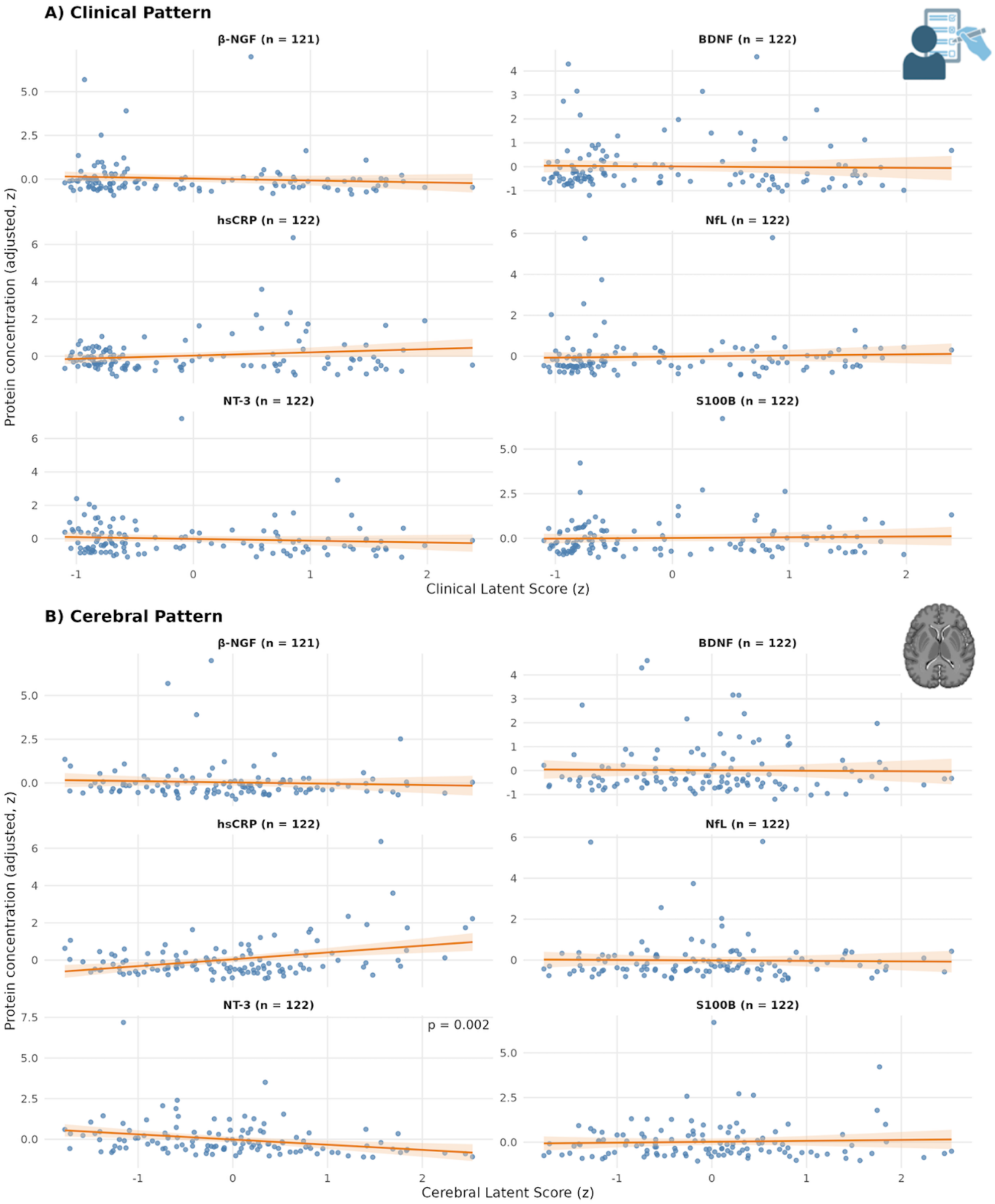

A) Clinical Pattern
Protein concentration (adjusted, z)
β-NGF (n = 121)
0.0 2.5 5.0
BDNF (n = 122)
-1 0 1 2 3 4
hsCRP (n = 122)
0 2 4 6
NfL (n = 122)
0 2 4 6
NT-3 (n = 122)
0 2 4 6
-1 0 1 2
S100B (n = 122)
0.0 2.5 5.0
-1 0 1 2
Clinical Latent Score (z)
B) Cerebral Pattern
Protein concentration (adjusted, z)
β-NGF (n = 121)
0.0 2.5 5.0
BDNF (n = 122)
-1 0 1 2 3 4
hsCRP (n = 122)
0 2 4 6
NfL (n = 122)
0 2 4 6
NT-3 (n = 122)
p = 0.002
0.0 2.5 5.0 7.5
-1 0 1 2
S100B (n = 122)
0.0 2.5 5.0
-1 0 1 2
Cerebral Latent Score (z)

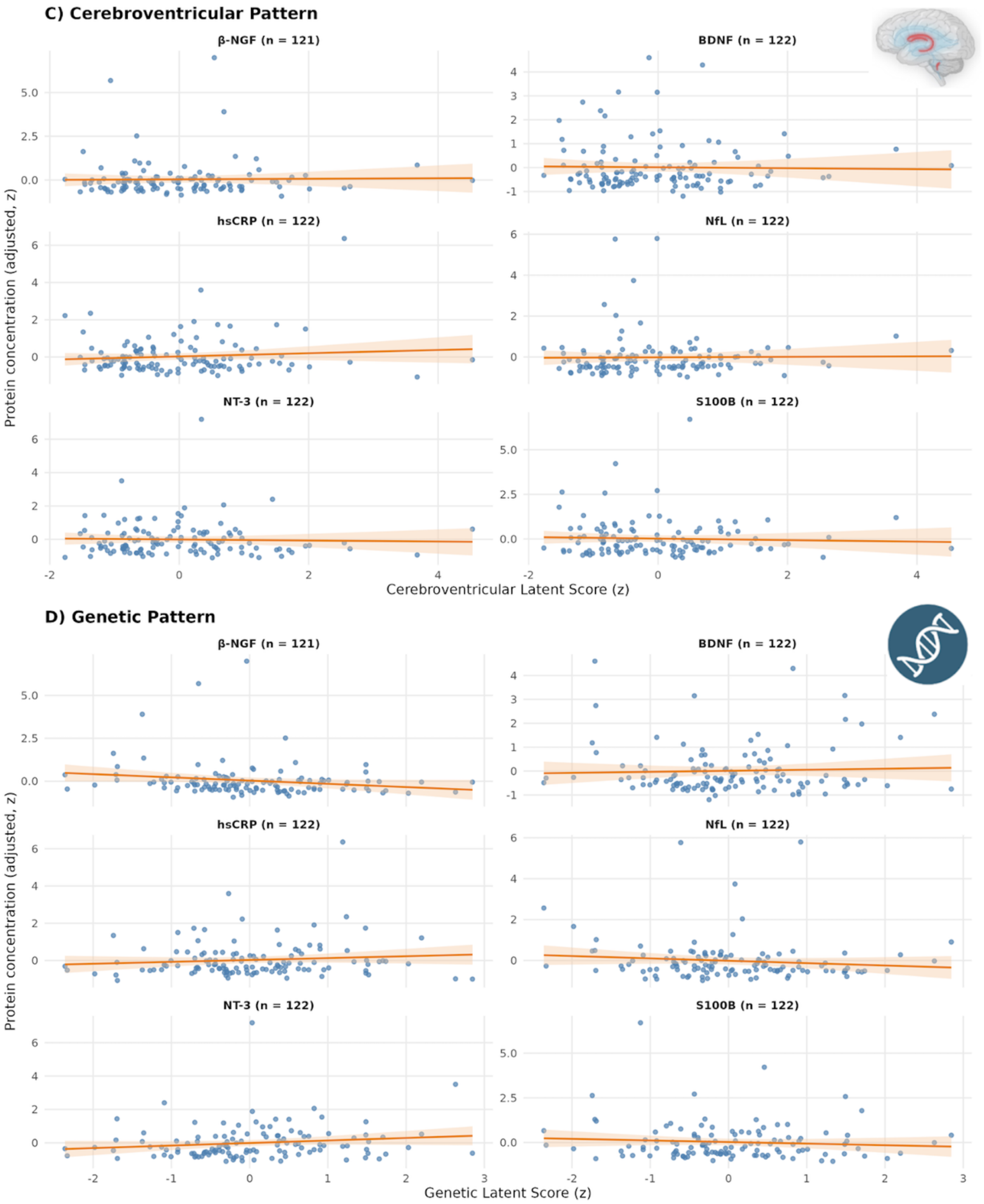


**Figure S7: Whole-cohort associations between plasma biomarkers and signature patterns.**

Scatter plots show relationships between plasma protein concentrations (B_NGF, BDNF, hsCRP, NfL, NT-3, S100B) and signature latent scores for each pattern: (A) clinical pattern, (B) cerebral pattern, (C) cerebroventricular pattern, and (D) genetic pattern, in the pooled sample (SSDs+HCs). In each subplot, dots represent individual participants, the solid line denotes the fitted linear regression, and the shaded band indicates the 95% confidence interval. Sample sizes per biomarker are shown in each subplot title and vary due to missingness. P-values indicate FDR-corrected significance of Spearman correlations across all biomarker-pattern tests. Abbreviations: MBSPLS, multiblock sparse partial least squares;

BDNF, brain-derived neurotrophic factor; NGF, nerve growth factor; hsCRP, high-sensitivity C-reactive protein; NfL, neurofilament light; NT-3, neurotrophin-3. Created with Biorender.com.

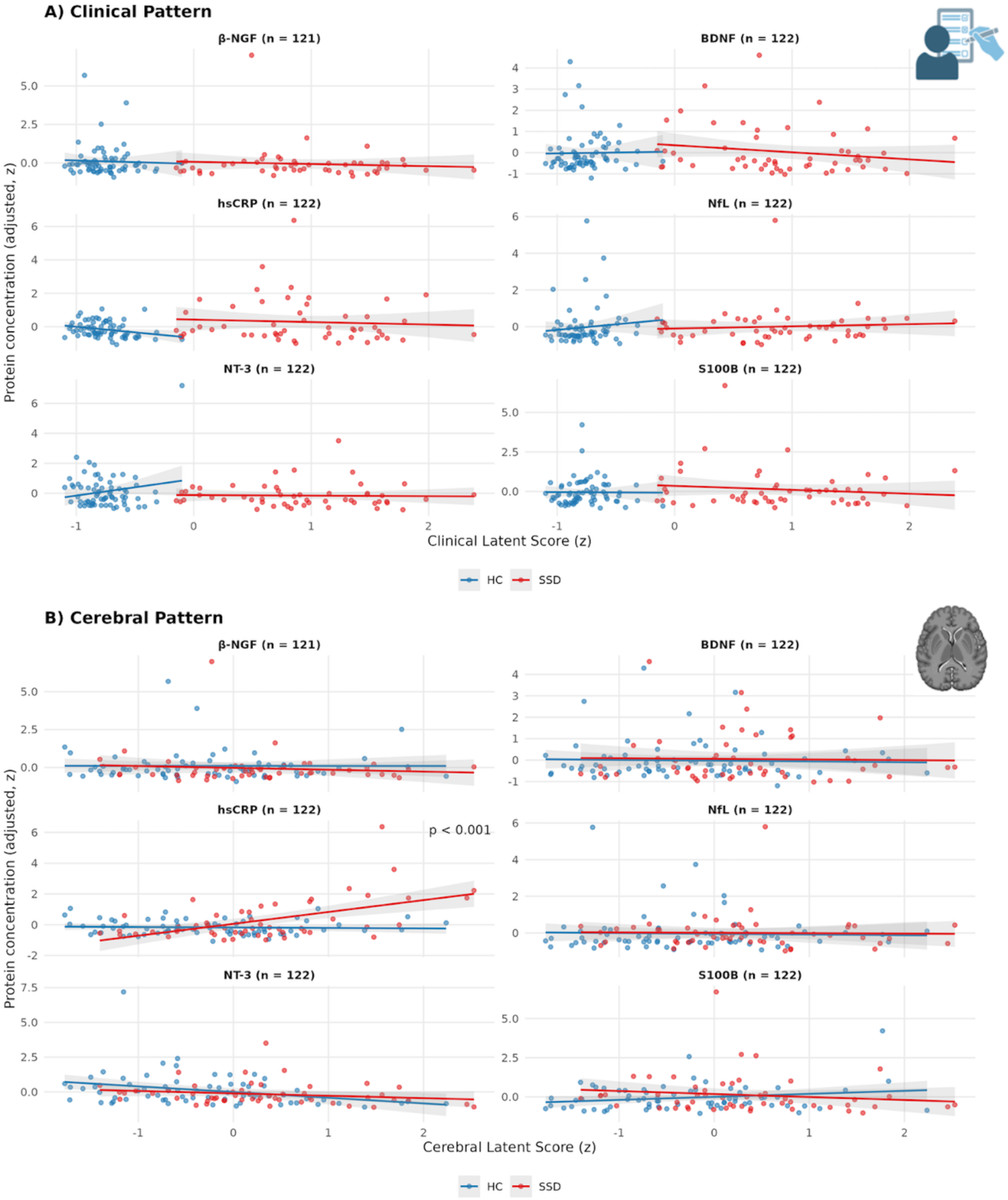

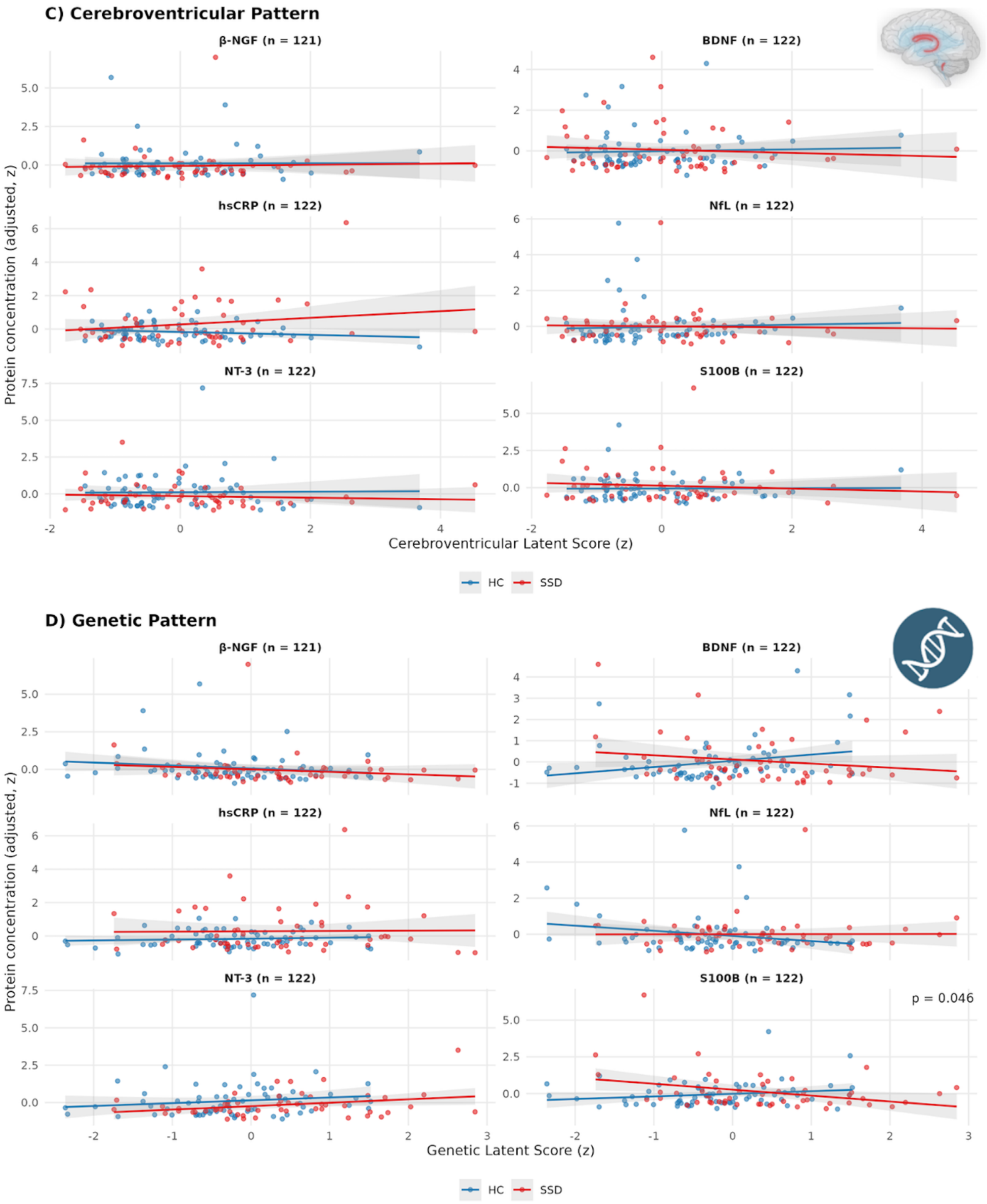


**Figure S8: Group-stratified associations between plasma biomarkers and signature patterns.** Scatter plots show relationships between plasma protein concentrations (B_NGF, BDNF, hsCRP, NfL, NT-3, S100B) and signature patterns: A) clinical, B) cerebral, C) cerebroventricular, D) genetic, displayed separately for healthy controls (HC; blue) and individuals with schizophrenia spectrum disorders (SSD; red). In each subplot, dots represent individual participants, solid lines denote within-group fitted linear regressions, and shaded bands indicate 95% confidence intervals. Total sample sizes are reported in each subplot title and vary due to missingness. Abbreviations: MBSPLS, multiblock sparse partial least squares; HC, healthy control; SSD, schizophrenia spectrum disorder; BDNF, brain-derived neurotrophic factor; NGF, nerve growth factor; hsCRP, high-sensitivity C-reactive protein; NfL, neurofilament light; NT-3, neurotrophin-3. Created with Biorender.com.

### Supplementary Tables

**Table S1. The Strengthening the Reporting of Observational Studies in Epidemiology (STROBE) Statement**

| | Item No. | Recommendation | Page No. |
|---|---|---|---|
| **Title and Abstract** | 1 | (*a*) Indicate the study’s design with a commonly used term in the title or the abstract<br>(*b*) Provide in the abstract an informative and balanced summary of what was done and what was found | 1, 4,5 |
| **Introduction** | | | |
| Background/Rationale | 2 | Explain the scientific background and rationale for the investigation being reported | 6-7 |
| Objectives | 3 | State specific objectives, including any prespecified hypotheses | 6-8 |
| **Methods** | | | |
| Study design | 4 | Present key elements of study design early in the paper | 8 |
| Setting | 5 | Describe the setting, locations, and relevant dates, including periods of recruitment, exposure, follow-up, and data collection | 8, Supplement |
| Participants | 6 | *Cohort study*—Give the eligibility criteria, and the sources and methods of selection of participants. Describe methods of follow-up<br>*Case-control study*—Give the eligibility criteria, and the sources and methods of case ascertainment and control selection. Give the rationale for the choice of cases and controls | |
| | | *Cross-sectional study*—Give the eligibility criteria, and the sources and methods of selection of participants | 8, Supplement |
| Variables | 7 | Clearly define all outcomes, exposures, predictors, potential confounders, and effect modifiers. Give diagnostic criteria, if applicable | 8-10, Supplement |
| Data sources/ measurement | 8 | For each variable of interest, give sources of data and details of methods of assessment (measurement). Describe comparability of assessment methods if there is more than one group | 8-10, Supplement |

| | | | |
|---|---|---|---|
| Bias | 9 | Describe any efforts to address potential sources of bias | 9-13, Supplement |
| Study size | 10 | Explain how the study size was arrived at | 8, Supplement |
| Quantitative variables | 11 | Explain how quantitative variables were handled in the analyses. If applicable, describe which groupings were chosen and why | 9-13, Supplement |
| Statistical Methods | 12 | (*a*) Describe all statistical methods, including those used to control for confounding<br>(*b*) Describe any methods used to examine subgroups and interactions<br>(*c*) Explain how missing data were addressed<br>(*d*) *Cohort study*—If applicable, explain how loss to follow-up was addressed<br>*Case-control study*—If applicable, explain how matching of cases and controls was addressed<br>*Cross-sectional study*—If applicable, describe analytical methods taking account of sampling strategy<br>(*e*) Describe any sensitivity analyses | 11-13, Supplement |
| **Results** | | | |
| Participants | 13 | (a) Report numbers of individuals at each stage of study—eg numbers potentially eligible, examined for eligibility, confirmed eligible, included in the study, completing follow-up, and analysed<br>(b) Give reasons for non-participation at each stage<br>(c) Consider use of a flow diagram | Supplement |
| Descriptive Data | 14 | (a) Give characteristics of study participants (eg demographic, clinical, social) and information on exposures and potential confounders<br>(b) Indicate number of participants with missing data for each variable of interest<br>(c) *Cohort study*—Summarise follow-up time (eg, average and total amount) | Tables 1, S2, Supplement |
| Outcome Data | 15 | *Cohort study*—Report numbers of outcome events or summary measures over time<br>*Case-control study*—Report numbers in each exposure category, or summary measures of exposure<br>*Cross-sectional study*—Report numbers of outcome events or summary measures | 13-16, Supplement |
| Main Results | 16 | (*a*) Give unadjusted estimates and, if applicable, confounder-adjusted estimates and their precision (eg, 95% confidence interval). Make clear which confounders were adjusted for and why they were included | 13-16, Supplement |

| | | | |
|---|---|---|---|
| | | (*b*) Report category boundaries when continuous variables were categorized | |
| | | (*c*) If relevant, consider translating estimates of relative risk into absolute risk for a meaningful time period | |
| Other analyses | 17 | Report other analyses done – eg analyses of subgroups and interactions, and sensitivity analyses | 15-16, Supplement |
| **Discussion** | | | |
| Key Results | 18 | Summarise key results with reference to study objectives | 16-17 |
| Limitations | 19 | Discuss limitations of the study, taking into account sources of potential bias or imprecision. Discuss both direction and magnitude of any potential bias | 20 |
| Interpretation | 20 | Give a cautious overall interpretation of results considering objectives, limitations, multiplicity of analyses, results from similar studies, and other relevant evidence | 16-21 |
| Generalisability | 21 | Discuss the generalisability (external validity) of the study results | 17, 20 |
| **Other Information** | | | |
| Funding | 22 | Give the source of funding and the role of the funders for the present study and, if applicable, for the original study on which the present article is based | 21-22 |

#### Table S2. Validation (MIMICSS) sample characteristics.

| | **Schizophrenia** | |
| --- | --- | --- |
| **Demographic characteristics** | *Mean ± SD* | *N* |
| Age, years | 36.00 ± 12.31 | 42 |
| | *n* (%) | |
| Sex, male:female | 33:9 (79%) | |
| Current smoking, yes:no | 23:18 (56%) | |
| **Disease characteristics** | *Mean ± SD* | *N* |
| Duration of illness, months | 111.71 ± 123.67 | 42 |
| PANSS positive symptoms | 13.79 ± 4.91 | 42 |
| PANSS negative symptoms | 16.90 ± 4.60 | 42 |
| PANSS general symptoms | 30.93 ± 8.33 | 42 |
| PANSS total score | 61.62 ± 14.96 | 42 |
| CPZeq, mg | 519.57 ± 340.37 | 41 |
| GAF score | 54.29 (9.04) | 42 |
| Diagnosis (ICD-10) | *N (%)* | |
| Schizophrenia | 42 (100%) | |

Continuous variables are reported as mean ± standard deviation; categorical variables are reported as counts or percentages.

CPZeq, chlorpromazine equivalent doses; GAF, Global Assessment of Functioning; *N*, number of participants; PANSS, Positive and Negative Syndrome Scale; *SD*, standard deviation.

#### Table S3. Scanning protocols for discovery (CDP) and validation (MIMICSS) datasets

| study | head coil | resolution | TR | TE | FA | slices |
| --- | --- | --- | --- | --- | --- | --- |
| CDP | 32-channel | 0.8 x 0.8 x 0.8 $mm^3$ | 2500 | 2.2 | 8° | 208 |
| MIMICSS | 20-channel | 0.8 x 0.8 x 0.8 $mm^3$ | 2060 | 2.2 | 12° | 256 |

CDP, Clinical Deep Phenotyping study; MIMICSS, Multimodal Imaging in Chronic Schizophrenia Study; FA, flip angle; slices, number of acquired slices; TE, echo time; TR, time of repetition.

### Table S4. Bootstrap-stable feature weights of LV1 (cerebroventricular signature) and LV2

| component | pattern | feature | freq | boot_mean_oriented | ci_low_oriented | ci_up_oriented |
|---|---|---|---|---|---|---|
| **LC_01** | clinical | CGI_S | 0.986 | 0.360314 | 0.031569 | 0.615336 |
| **LC_01** | clinical | GAF | 0.98 | -0.314568 | -0.552863 | -0.001896 |
| **LC_01** | clinical | PANSS_total | 0.95 | 0.283292 | 0.0 | 0.518548 |
| **LC_01** | clinical | PANSS_gen | 0.918 | 0.255142 | 0.0 | 0.502565 |
| **LC_01** | clinical | PANSS_neg | 0.838 | 0.205867 | 0.0 | 0.517891 |
| **LC_01** | clinical | DSST.equivalent | 0.764 | -0.157356 | -0.512226 | 0.0 |
| **LC_01** | clinical | PANSS_pos | 0.666 | 0.141785 | 0.0 | 0.501267 |
| **LC_01** | clinical | MINI_dx.SZ | 0.568 | 0.134316 | 0.0 | 0.552697 |
| **LC_01** | clinical | PSY_disease_duration_months | 0.522 | 0.099832 | -0.063929 | 0.521105 |
| **LC_01** | clinical | CPZ_aequivalent | 0.652 | 0.099689 | 0.0 | 0.443582 |
| **LC_01** | clinical | Age | 0.5 | 0.120444 | -0.319068 | 0.722147 |
| **LC_01** | global genetic | prs_global_scz | 0.86 | 0.831641 | 0.0 | 1.0 |
| **LC_01** | partitioned genetic | prs_scz_glutamate | 0.94 | 0.270032 | -0.075801 | 0.460884 |
| **LC_01** | partitioned genetic | prs_scz_neuroinflammation | 0.944 | 0.268177 | -0.166755 | 0.470734 |
| **LC_01** | partitioned genetic | prs_scz_gaba | 0.942 | 0.25827 | -0.032145 | 0.413148 |
| **LC_01** | partitioned genetic | prs_scz_dopamine | 0.938 | 0.240831 | -0.051072 | 0.407395 |
| **LC_01** | partitioned genetic | prs_scz_thalamus_excit_neur | 0.94 | 0.238638 | -0.046227 | 0.46126 |
| **LC_01** | partitioned genetic | prs_scz_hippocampus_ca4 | 0.928 | 0.22865 | -0.017498 | 0.405068 |
| **LC_01** | partitioned genetic | prs_scz_choroid_plexus | 0.938 | 0.214011 | -0.080563 | 0.422412 |
| **LC_01** | partitioned genetic | prs_scz_oxidative_stress | 0.942 | 0.207948 | -0.104837 | 0.40661 |
| **LC_01** | partitioned genetic | prs_scz_hippocampus_dental_gyr | 0.928 | 0.19981 | -0.071212 | 0.391243 |
| **LC_01** | partitioned genetic | prs_scz_hippocampus_ca1_3 | 0.932 | 0.19821 | -0.116104 | 0.449874 |
| **LC_01** | partitioned genetic | prs_scz_ependymal | 0.95 | 0.178353 | -0.158898 | 0.430463 |
| **LC_01** | partitioned genetic | prs_scz_serotonin | 0.924 | 0.141484 | -0.128064 | 0.38589 |
| **LC_01** | partitioned genetic | prs_scz_amygdala_excit_neur | 0.914 | 0.137074 | -0.077692 | 0.328899 |
| **LC_01** | partitioned genetic | prs_scz_oligodendrocyte | 0.908 | 0.131557 | -0.236755 | 0.38897 |
| **LC_01** | partitioned genetic | prs_scz_microglia | 0.932 | 0.128056 | -0.172079 | 0.328759 |
| **LC_01** | partitioned genetic | prs_scz_astrocyte | 0.884 | 0.090797 | -0.30146 | 0.404818 |
| **LC_01** | partitioned genetic | prs_scz_vascular | 0.876 | 0.088109 | -0.211234 | 0.333972 |
| **LC_01** | cerebroventricular | Left.Lateral.Ventricle | 0.982 | 0.433362 | -0.09216 | 0.69535 |
| **LC_01** | cerebroventricular | Right.Lateral.Ventricle | 0.988 | 0.35328 | -0.143602 | 0.613398 |
| **LC_01** | cerebroventricular | rh_plexus_gmm | 0.954 | 0.262344 | -0.056479 | 0.684719 |
| **LC_01** | cerebroventricular | X3rd.Ventricle | 0.958 | 0.211501 | -0.435585 | 0.709231 |
| **LC_01** | cerebroventricular | Right.Inf.Lat.Vent | 0.888 | -0.199229 | -0.782166 | 0.503775 |
| **LC_01** | cerebroventricular | X4th.Ventricle | 0.854 | 0.048815 | -0.541933 | 0.594252 |
| **LC_01** | cerebroventricular | Left.Inf.Lat.Vent | 0.886 | 0.045246 | -0.527496 | 0.561204 |
| **LC_01** | cerebroventricular | lh_plexus_gmm | 0.844 | 0.02152 | -0.43246 | 0.402361 |

| | | | | | | |
|---|---|---|---|---|---|---|
| **LC_01** | cerebral | rh_caudalanteriorcingulate_thickness | 0.85 | -0.117804 | -0.295149 | 0.0 |
| **LC_01** | cerebral | lh_insula_thickness | 0.94 | -0.113079 | -0.239227 | 0.0 |
| **LC_01** | cerebral | lh_parsorbitalis_volume | 0.83 | -0.097917 | -0.26926 | 0.000769 |
| **LC_01** | cerebral | lh_parahippocampal_thickness | 0.9 | -0.096902 | -0.211059 | 0.0 |
| **LC_01** | cerebral | lh_lateralorbitofrontal_thickness | 0.904 | -0.092238 | -0.207923 | 0.0 |
| **LC_01** | cerebral | Right.Whole_hippocampal_head | 0.752 | -0.082494 | -0.212758 | 0.0 |
| **LC_01** | cerebral | rh_transversetemporal_thickness | 0.852 | -0.081037 | -0.224399 | 0.0 |
| **LC_01** | cerebral | Right.molecular_layer_HP.head | 0.726 | -0.080977 | -0.217786 | 0.0 |
| **LC_01** | cerebral | lh_parsorbitalis_thickness | 0.88 | -0.080349 | -0.194462 | 0.0 |
| **LC_01** | cerebral | Right.CA1.head | 0.748 | -0.080136 | -0.219223 | 0.0 |
| **LC_01** | cerebral | Left.Pallidum | 0.778 | -0.077435 | -0.202778 | 0.0 |
| **LC_01** | cerebral | Left.GC.ML.DG.head | 0.754 | -0.073572 | -0.227229 | 0.0 |
| **LC_01** | cerebral | Left.Accumbens.area | 0.708 | -0.073003 | -0.239488 | 0.026962 |
| **LC_01** | cerebral | Right.GC.ML.DG.head | 0.728 | -0.072215 | -0.201815 | 0.0 |
| **LC_01** | cerebral | Left.CA4.head | 0.738 | -0.07146 | -0.224575 | 0.0 |
| **LC_01** | cerebral | Left.Putamen | 0.778 | -0.070319 | -0.19527 | 0.0 |
| **LC_01** | cerebral | CC_Mid_Posterior | 0.722 | -0.069508 | -0.22711 | 0.0 |
| **LC_01** | cerebral | rh_parafascicular | 0.782 | -0.069089 | -0.197484 | 0.0 |
| **LC_01** | cerebral | rh_parahippocampal_thickness | 0.808 | -0.068571 | -0.179341 | 0.0 |
| **LC_01** | cerebral | Right.Anterior.amygdaloid.area.AAA | 0.75 | -0.067718 | -0.207188 | 0.0 |
| **LC_01** | cerebral | Left.HATA | 0.764 | -0.06714 | -0.199773 | 0.0 |
| **LC_01** | cerebral | lh_parstriangularis_thickness | 0.748 | -0.066991 | -0.235424 | 0.011184 |
| **LC_01** | cerebral | Right.Whole_hippocampus | 0.682 | -0.065883 | -0.187705 | 0.0 |
| **LC_01** | cerebral | rh_posteriorcingulate_thickness | 0.798 | -0.064742 | -0.20012 | 0.0 |
| **LC_01** | cerebral | Left.presubiculum.head | 0.644 | -0.063194 | -0.223194 | 0.001351 |
| **LC_01** | cerebral | Right.HATA | 0.746 | -0.06288 | -0.220465 | 0.0 |
| **LC_01** | cerebral | Left.Whole_hippocampal_head | 0.734 | -0.06262 | -0.177405 | 0.0 |
| **LC_01** | cerebral | Right.CA4.head | 0.688 | -0.062028 | -0.186011 | 0.0 |
| **LC_01** | cerebral | Right.subiculum.head | 0.646 | -0.061138 | -0.197655 | 0.0 |
| **LC_01** | cerebral | rh_bankssts_thickness | 0.758 | -0.06029 | -0.19143 | 0.0 |
| **LC_01** | cerebral | Left.Whole_hippocampus | 0.73 | -0.060132 | -0.177146 | 0.0 |
| **LC_01** | cerebral | Right.Basal.nucleus | 0.614 | -0.058726 | -0.191102 | 0.0 |
| **LC_01** | cerebral | lh_parafascicular | 0.758 | -0.056985 | -0.17449 | 0.0 |
| **LC_01** | cerebral | lh_inferiortemporal_volume | 0.72 | -0.056757 | -0.180622 | 0.00283 |
| **LC_01** | cerebral | Right.Paralaminar.nucleus | 0.574 | -0.055815 | -0.212305 | 0.02005 |
| **LC_01** | cerebral | lh_parsopercularis_thickness | 0.694 | -0.055479 | -0.19662 | 0.0 |
| **LC_01** | cerebral | lh_caudalanteriorcingulate_thickness | 0.596 | -0.055335 | -0.236847 | 0.013049 |
| **LC_01** | cerebral | Left.molecular_layer_HP.head | 0.68 | -0.055106 | -0.167578 | 0.0 |

| | | | | | | |
|---|---|---|---|---|---|---|
| **LC_01** | cerebral | Left.Accessory.Basal.nucleus | 0.726 | -0.054775 | -0.179397 | 0.0 |
| **LC_01** | cerebral | rh_parsorbitalis_volume | 0.656 | -0.054404 | -0.192768 | 0.022451 |
| **LC_01** | cerebral | Left.molecular_layer_HP.body | 0.712 | -0.053784 | -0.169024 | 0.0 |
| **LC_01** | cerebral | CC_Central | 0.74 | -0.053465 | -0.20113 | 0.121868 |
| **LC_01** | cerebral | Right.presubiculum.head | 0.574 | -0.053173 | -0.229305 | 0.045014 |
| **LC_01** | cerebral | lh_parahippocampal_meancurv | 0.65 | 0.052254 | -0.030001 | 0.197315 |
| **LC_01** | cerebral | lh_parstriangularis_volume | 0.62 | -0.050727 | -0.208411 | 0.014446 |
| **LC_01** | cerebral | lh_transversetemporal_meancurv | 0.654 | -0.050187 | -0.197424 | 0.0 |
| **LC_01** | cerebral | lh_superiortemporal_thickness | 0.66 | -0.050095 | -0.186532 | 0.0 |
| **LC_01** | cerebral | lh_temporalpole_meancurv | 0.612 | 0.049223 | 0.0 | 0.190127 |
| **LC_01** | cerebral | rh_precentral_meancurv | 0.698 | 0.048702 | -0.023512 | 0.178357 |
| **LC_01** | cerebral | Right.Accessory.Basal.nucleus | 0.576 | -0.048486 | -0.170434 | 0.0 |
| **LC_01** | cerebral | Right.Whole_amygdala | 0.582 | -0.048195 | -0.169427 | 0.0 |
| **LC_01** | cerebral | Left.CA1.head | 0.668 | -0.047529 | -0.158841 | 0.0 |
| **LC_01** | cerebral | rh_middletemporal_volume | 0.606 | -0.047142 | -0.193305 | 0.004632 |
| **LC_01** | cerebral | Right.Putamen | 0.644 | -0.046227 | -0.167539 | 0.0 |
| **LC_01** | cerebral | rh_parsorbitalis_thickness | 0.696 | -0.045362 | -0.159666 | 0.0 |
| **LC_01** | cerebral | Left.Whole_hippocampal_body | 0.654 | -0.045219 | -0.164542 | 0.0 |
| **LC_01** | cerebral | Right.CA3.head | 0.592 | -0.045209 | -0.153073 | 0.0 |
| **LC_01** | cerebral | lh_middletemporal_volume | 0.574 | -0.043685 | -0.187128 | 0.026071 |
| **LC_01** | cerebral | Left.Basal.nucleus | 0.636 | -0.041716 | -0.145867 | 0.0 |
| **LC_01** | cerebral | Left.Central.nucleus | 0.588 | -0.041327 | -0.15316 | 0.0 |
| **LC_01** | cerebral | Left.Cortical.nucleus | 0.574 | -0.041241 | -0.159015 | 0.0 |
| **LC_01** | cerebral | rh_lateralorbitofrontal_thickness | 0.698 | -0.04117 | -0.138483 | 0.0 |
| **LC_01** | cerebral | Right.Corticoamygdaloid.transitio | 0.616 | -0.040448 | -0.161482 | 0.0 |
| **LC_01** | cerebral | Left.GC.ML.DG.body | 0.6 | -0.040018 | -0.149672 | 0.0 |
| **LC_01** | cerebral | lh_posteriorcingulate_thickness | 0.576 | -0.039582 | -0.165736 | 0.0 |
| **LC_01** | cerebral | rh_insula_thickness | 0.608 | -0.037755 | -0.145154 | 0.0 |
| **LC_01** | cerebral | lh_fusiform_thickness | 0.656 | -0.037657 | -0.142343 | 0.0 |
| **LC_01** | cerebral | Left.CA1.body | 0.55 | -0.037514 | -0.173858 | 0.0 |
| **LC_01** | cerebral | rh_isthmuscingulate_thickness | 0.646 | -0.037467 | -0.142138 | 0.0 |
| **LC_01** | cerebral | Right.molecular_layer_HP.body | 0.572 | -0.037426 | -0.148553 | 0.0 |
| **LC_01** | cerebral | Left.subiculum.head | 0.54 | -0.037104 | -0.149367 | 0.0 |
| **LC_01** | cerebral | lh_lingual_thickness | 0.658 | -0.036826 | -0.145253 | 0.0 |
| **LC_01** | cerebral | Right.Cerebellum.Cortex | 0.546 | -0.036808 | -0.187102 | 0.016469 |
| **LC_01** | cerebral | lh_superiorfrontal_thickness | 0.57 | -0.036224 | -0.157193 | 0.0 |
| **LC_01** | cerebral | lh_rostralmiddlefrontal_thickness | 0.58 | -0.036049 | -0.149632 | 0.0 |
| **LC_01** | cerebral | lh_lateralorbitofrontal_meancurv | 0.544 | 0.034935 | -0.015053 | 0.179967 |

| | | | | | | |
|---|---|---|---|---|---|---|
| **LC_01** | cerebral | lh_isthmuscingulate_thickness | 0.612 | -0.034867 | -0.149312 | 0.0 |
| **LC_01** | cerebral | lh_bankssts_volume | 0.598 | -0.034728 | -0.151524 | 0.012467 |
| **LC_01** | cerebral | Right.parasubiculum | 0.522 | -0.034019 | -0.21329 | 0.051371 |
| **LC_01** | cerebral | Right.Lateral.nucleus | 0.514 | -0.033808 | -0.159091 | 0.002041 |
| **LC_01** | cerebral | Right.Whole_hippocampal_body | 0.552 | -0.033657 | -0.148115 | 0.0 |
| **LC_01** | cerebral | CC_Mid_Anterior | 0.56 | -0.033615 | -0.170444 | 0.026552 |
| **LC_01** | cerebral | rh_fusiform_thickness | 0.64 | -0.03333 | -0.139297 | 0.0 |
| **LC_01** | cerebral | rh_insula_volume | 0.542 | -0.033319 | -0.164763 | 0.016748 |
| **LC_01** | cerebral | lh_bankssts_thickness | 0.59 | -0.033193 | -0.148736 | 0.0 |
| **LC_01** | cerebral | lh_fusiform_volume | 0.578 | -0.033035 | -0.151671 | 0.0 |
| **LC_01** | cerebral | Left.CA4.body | 0.534 | -0.032553 | -0.143057 | 0.0 |
| **LC_01** | cerebral | lh_parsopercularis_volume | 0.546 | -0.032073 | -0.153859 | 0.014196 |
| **LC_01** | cerebral | rh_inferiortemporal_volume | 0.594 | -0.031898 | -0.144749 | 0.0 |
| **LC_01** | cerebral | lh_MeanThickness_thickness | 0.562 | -0.031554 | -0.129483 | 0.0 |
| **LC_01** | cerebral | rh_supramarginal_thickness | 0.614 | -0.030907 | -0.119023 | 0.0 |
| **LC_01** | cerebral | rh_inferiorparietal_thickness | 0.586 | -0.030898 | -0.134772 | 0.0 |
| **LC_01** | cerebral | lh_temporalpole_thickness | 0.576 | -0.030498 | -0.143372 | 0.0 |
| **LC_01** | cerebral | rh_temporalpole_volume | 0.584 | -0.030015 | -0.115506 | 0.0 |
| **LC_01** | cerebral | lh_postcentral_meancurv | 0.528 | 0.029762 | -0.045802 | 0.185962 |
| **LC_01** | cerebral | Left.subiculum.body | 0.544 | -0.029381 | -0.139734 | 0.005229 |
| **LC_01** | cerebral | Left.Whole_amygdala | 0.56 | -0.028867 | -0.136177 | 0.0 |
| **LC_01** | cerebral | rh_superiortemporal_thickness | 0.508 | -0.027929 | -0.138097 | 0.0 |
| **LC_01** | cerebral | rh_superiortemporal_volume | 0.512 | -0.027358 | -0.144591 | 0.018199 |
| **LC_01** | cerebral | lh_caudalmiddlefrontal_thickness | 0.538 | -0.027125 | -0.129374 | 0.001532 |
| **LC_01** | cerebral | rh_MeanThickness_thickness | 0.506 | -0.025649 | -0.117834 | 0.0 |
| **LC_01** | cerebral | lh_medialorbitofrontal_thickness | 0.552 | -0.02514 | -0.120121 | 0.0 |
| **LC_01** | cerebral | Right.fimbria | 0.514 | -0.023304 | -0.132196 | 0.0418 |
| **LC_01** | cerebral | lh_reuniens | 0.528 | -0.013205 | -0.163411 | 0.112872 |
| **LC_01** | cerebral | rh_reuniens | 0.526 | -0.012671 | -0.153337 | 0.123517 |
| **LC_01** | cerebral | rh_rostralmiddlefrontal_thickness | 0.5 | -0.027006 | -0.135011 | 0.0 |
| **LC_02** | clinical | Sex.m | 0.978 | -0.468682 | -0.787884 | 0.0 |
| **LC_02** | clinical | Age | 0.994 | 0.329679 | -0.164835 | 0.705429 |
| **LC_02** | clinical | MINI_dx.SZA | 0.992 | 0.282968 | -0.076363 | 0.533971 |
| **LC_02** | clinical | MINI_dx.SZ | 0.94 | -0.169418 | -0.487803 | 0.202968 |
| **LC_02** | clinical | PSY_disease_duration_months | 0.982 | 0.153578 | -0.168445 | 0.461907 |
| **LC_02** | clinical | DSST.equivalent | 0.986 | -0.149742 | -0.428604 | 0.183854 |
| **LC_02** | clinical | PANSS_pos | 0.944 | -0.116026 | -0.404764 | 0.146559 |
| **LC_02** | clinical | TMT_BminusA_regression | 0.966 | 0.110222 | -0.291235 | 0.423459 |
| **LC_02** | clinical | ZNS.sum.equivalent | 0.968 | -0.103561 | -0.370245 | 0.181261 |
| **LC_02** | clinical | CPZ_aequivalent | 0.98 | 0.098681 | -0.189199 | 0.375759 |

| | | | | | | |
|---|---|---|---|---|---|---|
| **LC_02** | clinical | PANSS_total | 0.966 | -0.075018 | -0.321987 | 0.167433 |
| **LC_02** | clinical | GAF | 0.992 | -0.067254 | -0.309043 | 0.228831 |
| **LC_02** | clinical | PANSS_gen | 0.966 | -0.066202 | -0.310583 | 0.190511 |
| **LC_02** | clinical | CGI_S | 0.994 | 0.065008 | -0.211036 | 0.325033 |
| **LC_02** | clinical | smoker | 0.958 | -0.059643 | -0.377699 | 0.318406 |
| **LC_02** | clinical | VLMT.equivalent | 0.97 | -0.049288 | -0.327349 | 0.27087 |
| **LC_02** | clinical | PANSS_neg | 0.97 | -0.033055 | -0.25674 | 0.19926 |
| **LC_02** | global genetic | prs_global_tnfa | 0.928 | -0.342683 | -0.606453 | 0.0 |
| **LC_02** | global genetic | prs_global_il8 | 0.92 | -0.27979 | -0.620966 | 0.174372 |
| **LC_02** | global genetic | prs_global_il1b | 0.916 | -0.238357 | -0.496268 | 0.083974 |
| **LC_02** | global genetic | prs_global_mdd | 0.92 | 0.219665 | -0.19199 | 0.598558 |
| **LC_02** | global genetic | prs_global_il1ra | 0.92 | -0.218566 | -0.46396 | 0.19345 |
| **LC_02** | global genetic | prs_global_bip | 0.912 | 0.196532 | -0.226434 | 0.524053 |
| **LC_02** | global genetic | prs_global_il10 | 0.918 | -0.174243 | -0.524744 | 0.338882 |
| **LC_02** | global genetic | prs_global_bngf | 0.916 | -0.155845 | -0.541964 | 0.274391 |
| **LC_02** | global genetic | prs_global_il6 | 0.91 | -0.127367 | -0.475221 | 0.367744 |
| **LC_02** | global genetic | prs_global_crp | 0.914 | 0.109806 | -0.40138 | 0.503571 |
| **LC_02** | global genetic | prs_global_bdnf | 0.908 | 0.094672 | -0.333807 | 0.475454 |
| **LC_02** | global genetic | prs_global_ntf3 | 0.92 | 0.019934 | -0.361427 | 0.432279 |
| **LC_02** | cerebroventricular | Right.Inf.Lat.Vent | 0.988 | 0.421487 | -0.140959 | 0.769801 |
| **LC_02** | cerebroventricular | X3rd.Ventricle | 0.99 | 0.413169 | -0.14942 | 0.783502 |
| **LC_02** | cerebroventricular | X4th.Ventricle | 0.984 | -0.274212 | -0.817084 | 0.302571 |
| **LC_02** | cerebroventricular | Left.Inf.Lat.Vent | 0.994 | 0.212671 | -0.353878 | 0.600372 |
| **LC_02** | cerebroventricular | rh_plexus_gmm | 0.988 | -0.166987 | -0.600293 | 0.295712 |
| **LC_02** | cerebroventricular | Left.Lateral.Ventricle | 0.992 | 0.094144 | -0.330612 | 0.583365 |
| **LC_02** | cerebroventricular | Right.Lateral.Ventricle | 0.996 | 0.037498 | -0.362146 | 0.505852 |
| **LC_02** | cerebroventricular | lh_plexus_gmm | 0.974 | 0.017003 | -0.461378 | 0.410558 |
| **LC_02** | cerebral | Optic.Chiasm | 0.984 | 0.106243 | 0.0 | 0.177665 |
| **LC_02** | cerebral | lh_lateralgeniculate | 0.978 | -0.086028 | -0.138721 | 0.0 |
| **LC_02** | cerebral | Right.Paralaminar.nucleus | 0.978 | 0.084228 | -0.012098 | 0.150694 |
| **LC_02** | cerebral | lh_reuniens | 0.988 | -0.08145 | -0.140279 | 0.0 |
| **LC_02** | cerebral | Right.Central.nucleus | 0.968 | 0.080761 | -0.008992 | 0.151472 |
| **LC_02** | cerebral | Right.CA3.body | 0.976 | 0.079779 | 0.0 | 0.139384 |
| **LC_02** | cerebral | Left.Accumbens.area | 0.986 | -0.079402 | -0.16625 | 0.019883 |
| **LC_02** | cerebral | rh_lateralgeniculate | 0.976 | -0.079282 | -0.133385 | 0.010606 |
| **LC_02** | cerebral | Right.Basal.nucleus | 0.96 | 0.078853 | -0.020607 | 0.148855 |
| **LC_02** | cerebral | rh_medialgeniculate | 0.968 | -0.078169 | -0.146107 | 0.019494 |
| **LC_02** | cerebral | lh_mediodorsal_magnocell | 0.966 | -0.077854 | -0.129243 | 0.0 |
| **LC_02** | cerebral | Right.Accessory.Basal.nucleus | 0.962 | 0.077101 | -0.027701 | 0.157006 |
| **LC_02** | cerebral | lh_mediodorsal_parvocell | 0.98 | -0.075524 | -0.13567 | 0.0 |
| **LC_02** | cerebral | lh_ventralanterior | 0.97 | -0.073873 | -0.129051 | 0.009425 |
| **LC_02** | cerebral | rh_pulvinaranterior | 0.978 | -0.073443 | -0.128268 | 0.007542 |
| **LC_02** | cerebral | lh_centralmedial | 0.978 | -0.073339 | -0.127206 | 0.000466 |
| **LC_02** | cerebral | lh_ventralateral_ant | 0.974 | -0.07326 | -0.128893 | 0.000726 |

| | | | | | | |
|---|---|---|---|---|---|---|
| **LC_02** | cerebral | lh_whole_thalamus | 0.972 | -0.072874 | -0.124958 | 0.001914 |
| **LC_02** | cerebral | rh_whole_thalamus | 0.978 | -0.072395 | -0.122424 | 0.00636 |
| **LC_02** | cerebral | rh_mediodorsal_parvocell | 0.982 | -0.072307 | -0.125795 | 0.001029 |
| **LC_02** | cerebral | lh_rostralmiddlefrontal_volume | 0.98 | -0.071688 | -0.138517 | 0.003292 |
| **LC_02** | cerebral | rh_pulvinarinferior | 0.97 | -0.071105 | -0.123589 | 0.016309 |
| **LC_02** | cerebral | lh_ventralanteriormc | 0.97 | -0.070865 | -0.126962 | 0.010661 |
| **LC_02** | cerebral | lh_superiortemporal_volume | 0.97 | -0.070847 | -0.150893 | 0.014159 |
| **LC_02** | cerebral | rh_mediodorsal_magnocell | 0.968 | -0.070318 | -0.123837 | 0.0 |
| **LC_02** | cerebral | lh_ventralateral_post | 0.97 | -0.069353 | -0.123355 | 0.005626 |
| **LC_02** | cerebral | rh_pulvinarmedial | 0.966 | -0.0691 | -0.121212 | 0.015715 |
| **LC_02** | cerebral | lh_paratenial | 0.962 | -0.068947 | -0.139509 | 0.026237 |
| **LC_02** | cerebral | Right.Cortical.nucleus | 0.972 | 0.068552 | -0.044435 | 0.152406 |
| **LC_02** | cerebral | Right.Whole_hippocampal_head | 0.966 | 0.067832 | -0.037011 | 0.147357 |
| **LC_02** | cerebral | rh_ventromedial | 0.978 | -0.067819 | -0.133923 | 0.006816 |
| **LC_02** | cerebral | lh_pulvinaranterior | 0.974 | -0.067246 | -0.121268 | 0.003006 |
| **LC_02** | cerebral | rh_ventralanterior | 0.97 | -0.067099 | -0.118681 | 0.007363 |
| **LC_02** | cerebral | Right.molecular_layer_HP.head | 0.968 | 0.06595 | -0.040228 | 0.146884 |
| **LC_02** | cerebral | Right.Whole_amygdala | 0.96 | 0.065949 | -0.032839 | 0.139986 |
| **LC_02** | cerebral | Right.presubiculum.head | 0.966 | 0.065938 | -0.018122 | 0.142168 |
| **LC_02** | cerebral | rh_ventralateral_ant | 0.972 | -0.065938 | -0.117229 | 0.006886 |
| **LC_02** | cerebral | Right.CA4.head | 0.962 | 0.065798 | -0.030052 | 0.142856 |
| **LC_02** | cerebral | rh_ventralposteriorlateral | 0.972 | -0.064666 | -0.118911 | 0.014647 |
| **LC_02** | cerebral | Right.hippocampal.fissure | 0.97 | 0.064109 | -0.023872 | 0.142155 |
| **LC_02** | cerebral | lh_ventromedial | 0.972 | -0.063812 | -0.117423 | 0.00441 |
| **LC_02** | cerebral | lh_ventralposteriorlateral | 0.97 | -0.063395 | -0.1207 | 0.010134 |
| **LC_02** | cerebral | rh_reuniens | 0.988 | -0.063309 | -0.126863 | 0.009261 |
| **LC_02** | cerebral | lh_parsorbitalis_volume | 0.988 | -0.063294 | -0.167307 | 0.041444 |
| **LC_02** | cerebral | rh_ventralateral_post | 0.966 | -0.062951 | -0.114897 | 0.011018 |
| **LC_02** | cerebral | Right.CA3.head | 0.962 | 0.062586 | -0.026783 | 0.13365 |
| **LC_02** | cerebral | lh_superiorfrontal_volume | 0.974 | -0.062466 | -0.141628 | 0.020646 |
| **LC_02** | cerebral | Right.Whole_hippocampus | 0.958 | 0.061845 | -0.034623 | 0.136677 |
| **LC_02** | cerebral | Right.CA4.body | 0.962 | 0.061478 | -0.006378 | 0.116935 |
| **LC_02** | cerebral | lh_middletemporal_volume | 0.982 | -0.060991 | -0.141653 | 0.043308 |
| **LC_02** | cerebral | lh_centrallateral | 0.95 | -0.060977 | -0.121685 | 0.021046 |
| **LC_02** | cerebral | Midbrain | 0.954 | -0.060615 | -0.129668 | 0.013641 |
| **LC_02** | cerebral | lh_medialgeniculate | 0.964 | -0.060521 | -0.120023 | 0.032297 |
| **LC_02** | cerebral | rh_parsorbitalis_volume | 0.984 | -0.060367 | -0.142357 | 0.030994 |
| **LC_02** | cerebral | lh_pulvinarmedial | 0.956 | -0.06008 | -0.112568 | 0.014777 |
| **LC_02** | cerebral | Right.CA1.head | 0.958 | 0.059972 | -0.040759 | 0.139972 |
| **LC_02** | cerebral | Right.GC.ML.DG.head | 0.964 | 0.059111 | -0.038031 | 0.137367 |
| **LC_02** | cerebral | Right.GC.ML.DG.body | 0.96 | 0.058243 | -0.008933 | 0.115392 |
| **LC_02** | cerebral | rh_rostralmiddlefrontal_volume | 0.962 | -0.058234 | -0.119429 | 0.013177 |
| **LC_02** | cerebral | Right.subiculum.head | 0.96 | 0.05793 | -0.033416 | 0.133848 |

| | | | | | | |
|---|---|---|---|---|---|---|
| **LC_02** | cerebral | rh_paratenial | 0.962 | -0.057925 | -0.142005 | 0.050163 |
| **LC_02** | cerebral | Right.Medial.nucleus | 0.968 | 0.057659 | -0.030144 | 0.119212 |
| **LC_02** | cerebral | rh_middletemporal_volume | 0.974 | -0.057326 | -0.146081 | 0.048701 |
| **LC_02** | cerebral | lh_pulvinarinferior | 0.964 | -0.056772 | -0.117689 | 0.024275 |
| **LC_02** | cerebral | Left.fimbria | 0.964 | -0.05575 | -0.125018 | 0.004315 |
| **LC_02** | cerebral | rh_centralmedial | 0.974 | -0.055564 | -0.107348 | 0.024374 |
| **LC_02** | cerebral | lh_supramarginal_volume | 0.966 | -0.055377 | -0.12243 | 0.019351 |
| **LC_02** | cerebral | lh_caudalmiddlefrontal_volume | 0.95 | -0.055262 | -0.121418 | 0.016861 |
| **LC_02** | cerebral | lh_insula_volume | 0.962 | -0.054969 | -0.118101 | 0.020785 |
| **LC_02** | cerebral | lh_parstriangularis_thickness | 0.984 | -0.054245 | -0.139922 | 0.039601 |
| **LC_02** | cerebral | Right.VentralDC | 0.964 | -0.053908 | -0.118518 | 0.015605 |
| **LC_02** | cerebral | lh_inferiortemporal_volume | 0.982 | -0.053338 | -0.131071 | 0.040564 |
| **LC_02** | cerebral | rh_limitans | 0.958 | -0.052089 | -0.107937 | 0.032956 |
| **LC_02** | cerebral | lh_parstriangularis_volume | 0.98 | -0.052037 | -0.129112 | 0.022847 |
| **LC_02** | cerebral | rh_parstriangularis_volume | 0.964 | -0.05167 | -0.124536 | 0.017174 |
| **LC_02** | cerebral | lh_lateralorbitofrontal_volume | 0.97 | -0.051092 | -0.139074 | 0.033087 |
| **LC_02** | cerebral | rh_superiorfrontal_volume | 0.964 | -0.050637 | -0.126388 | 0.021961 |
| **LC_02** | cerebral | rh_ventralanteriormc | 0.956 | -0.050474 | -0.108434 | 0.027342 |
| **LC_02** | cerebral | lh_precentral_volume | 0.958 | -0.050098 | -0.115026 | 0.019372 |
| **LC_02** | cerebral | lh_anteroventral | 0.95 | -0.049953 | -0.114219 | 0.026931 |
| **LC_02** | cerebral | lh_limitans | 0.94 | -0.048932 | -0.10871 | 0.019623 |
| **LC_02** | cerebral | lh_parahippocampal_meancurv | 0.946 | -0.048705 | -0.118915 | 0.025599 |
| **LC_02** | cerebral | rh_parstriangularis_thickness | 0.964 | -0.048611 | -0.134676 | 0.03331 |
| **LC_02** | cerebral | rh_insula_volume | 0.968 | -0.048555 | -0.104184 | 0.019865 |
| **LC_02** | cerebral | rh_parsopercularis_thickness | 0.968 | -0.048492 | -0.117865 | 0.024519 |
| **LC_02** | cerebral | rh_lateralorbitofrontal_volume | 0.968 | -0.048484 | -0.125389 | 0.029599 |
| **LC_02** | cerebral | Left.Central.nucleus | 0.956 | 0.048473 | -0.036381 | 0.115683 |
| **LC_02** | cerebral | Left.Cerebellum.White.Matter | 0.938 | -0.04843 | -0.109688 | 0.017121 |
| **LC_02** | cerebral | Right.CA1.body | 0.952 | 0.048111 | -0.025435 | 0.114907 |
| **LC_02** | cerebral | rh_superiortemporal_volume | 0.972 | -0.048102 | -0.124839 | 0.02867 |
| **LC_02** | cerebral | lh_inferiorparietal_volume | 0.964 | -0.047916 | -0.110942 | 0.022776 |
| **LC_02** | cerebral | Right.Lateral.nucleus | 0.946 | 0.047207 | -0.037661 | 0.111888 |
| **LC_02** | cerebral | lh_parsopercularis_thickness | 0.976 | -0.046788 | -0.138337 | 0.037886 |
| **LC_02** | cerebral | Right.molecular_layer_HP.body | 0.952 | 0.045805 | -0.031829 | 0.115854 |
| **LC_02** | cerebral | Right.Hippocampal_tail | 0.954 | 0.045253 | -0.033363 | 0.110015 |
| **LC_02** | cerebral | rh_lateroposterior | 0.952 | -0.045104 | -0.103692 | 0.025977 |
| **LC_02** | cerebral | Left.Corticoamygdaloid.transitio | 0.954 | -0.044679 | -0.112517 | 0.018857 |
| **LC_02** | cerebral | Right.parasubiculum | 0.944 | 0.043811 | -0.016564 | 0.107073 |
| **LC_02** | cerebral | rh_rostralmiddlefrontal_thickness | 0.964 | -0.04367 | -0.114687 | 0.022919 |
| **LC_02** | cerebral | Left.Cerebellum.Cortex | 0.948 | -0.042927 | -0.121778 | 0.033814 |
| **LC_02** | cerebral | Left.VentralDC | 0.956 | -0.042461 | -0.117734 | 0.032703 |

| | | | | | | |
|---|---|---|---|---|---|---|
| **LC_02** | cerebral | lh_centroMedian | 0.954 | -0.042266 | -0.103791 | 0.030072 |
| **LC_02** | cerebral | rh_inferiorparietal_volume | 0.952 | -0.042098 | -0.095268 | 0.014604 |
| **LC_02** | cerebral | lh_paracentral | 0.95 | -0.0417 | -0.102042 | 0.028293 |
| **LC_02** | cerebral | rh_parahippocampal_volume | 0.974 | -0.040969 | -0.118546 | 0.034523 |
| **LC_02** | cerebral | lh_laterodorsal | 0.96 | -0.0408 | -0.118249 | 0.033614 |
| **LC_02** | cerebral | rh_centroMedian | 0.948 | -0.040561 | -0.101403 | 0.030412 |
| **LC_02** | cerebral | SupCerebPedunc | 0.948 | -0.040541 | -0.127854 | 0.064027 |
| **LC_02** | cerebral | Right.fimbria | 0.962 | -0.040461 | -0.114002 | 0.032598 |
| **LC_02** | cerebral | rh_parahippocampal_meancurv | 0.948 | -0.040443 | -0.114717 | 0.026988 |
| **LC_02** | cerebral | rh_lateraloccipital_volume | 0.938 | -0.040295 | -0.091414 | 0.013166 |
| **LC_02** | cerebral | lh_bankssts_volume | 0.962 | -0.040194 | -0.109438 | 0.027329 |
| **LC_02** | cerebral | lh_rostralmiddlefrontal_thickness | 0.964 | -0.040063 | -0.114702 | 0.031966 |
| **LC_02** | cerebral | rh_supramarginal_volume | 0.952 | -0.039922 | -0.107516 | 0.021961 |
| **LC_02** | cerebral | Left.Anterior.amygdaloid.area.AAA | 0.946 | -0.039837 | -0.109026 | 0.02853 |
| **LC_02** | cerebral | Left.Cortical.nucleus | 0.958 | 0.038559 | -0.065693 | 0.118651 |
| **LC_02** | cerebral | Left.Paralaminar.nucleus | 0.948 | 0.038432 | -0.045325 | 0.103889 |
| **LC_02** | cerebral | rh_parafascicular | 0.946 | 0.038137 | -0.053406 | 0.113074 |
| **LC_02** | cerebral | Left.subiculum.head | 0.956 | 0.037448 | -0.069564 | 0.121494 |
| **LC_02** | cerebral | lh_superiorfrontal_meancurv | 0.946 | 0.037088 | -0.026784 | 0.105828 |
| **LC_02** | cerebral | Right.Whole_hippocampal_body | 0.946 | 0.036875 | -0.027714 | 0.10138 |
| **LC_02** | cerebral | lh_parsorbitalis_meancurv | 0.936 | 0.036511 | -0.016667 | 0.090429 |
| **LC_02** | cerebral | rh_parsopercularis_volume | 0.946 | -0.036355 | -0.097312 | 0.029422 |
| **LC_02** | cerebral | rh_postcentral_volume | 0.954 | -0.036277 | -0.09743 | 0.027996 |
| **LC_02** | cerebral | lh_parsopercularis_volume | 0.964 | -0.035983 | -0.11204 | 0.036102 |
| **LC_02** | cerebral | rh_entorhinal_thickness | 0.96 | 0.035625 | -0.052029 | 0.102054 |
| **LC_02** | cerebral | rh_precuneus_volume | 0.942 | -0.035361 | -0.091905 | 0.030844 |
| **LC_02** | cerebral | lh_bankssts_thickness | 0.966 | -0.035144 | -0.110257 | 0.04061 |
| **LC_02** | cerebral | Right.Cerebellum.Cortex | 0.944 | -0.034854 | -0.11479 | 0.043217 |
| **LC_02** | cerebral | lh_precuneus_volume | 0.946 | -0.034846 | -0.093698 | 0.029891 |
| **LC_02** | cerebral | rh_rostralmiddlefrontal_meancurv | 0.938 | 0.034601 | -0.019017 | 0.098424 |
| **LC_02** | cerebral | Left.Medial.nucleus | 0.958 | 0.0342 | -0.057073 | 0.098974 |
| **LC_02** | cerebral | lh_entorhinal_thickness | 0.948 | 0.033728 | -0.047327 | 0.101581 |
| **LC_02** | cerebral | rh_posteriorcingulate_volume | 0.952 | -0.033707 | -0.111887 | 0.045618 |
| **LC_02** | cerebral | lh_isthmuscingulate_volume | 0.94 | -0.033643 | -0.09855 | 0.024339 |
| **LC_02** | cerebral | rh_isthmuscingulate_meancurv | 0.95 | -0.033628 | -0.112489 | 0.050844 |
| **LC_02** | cerebral | rh_caudalmiddlefrontal_volume | 0.938 | -0.033384 | -0.093031 | 0.022868 |
| **LC_02** | cerebral | lh_superiorfrontal_thickness | 0.966 | -0.033254 | -0.109255 | 0.034853 |
| **LC_02** | cerebral | lh_rostralanteriorcingulate_volume | 0.958 | -0.033072 | -0.09753 | 0.025605 |
| **LC_02** | cerebral | rh_fusiform_volume | 0.948 | -0.032892 | -0.105028 | 0.04671 |
| **LC_02** | cerebral | lh_superiorparietal_volume | 0.938 | -0.032464 | -0.090827 | 0.02816 |

| | | | | | | |
|---|---|---|---|---|---|---|
| **LC_02** | cerebral | rh_centrallateral | 0.942 | -0.032436 | -0.118566 | 0.053919 |
| **LC_02** | cerebral | lh_lateroposterior | 0.948 | -0.032095 | -0.092178 | 0.049571 |
| **LC_02** | cerebral | lh_parsorbitalis_thickness | 0.968 | -0.031995 | -0.111236 | 0.04423 |
| **LC_02** | cerebral | lh_postcentral_volume | 0.946 | -0.031902 | -0.09923 | 0.043013 |
| **LC_02** | cerebral | rh_bankssts_volume | 0.952 | -0.031796 | -0.115036 | 0.042726 |
| **LC_02** | cerebral | lh_caudalmiddlefrontal_thickness | 0.962 | -0.031568 | -0.094947 | 0.035365 |
| **LC_02** | cerebral | rh_caudalanteriorcingulate_volume | 0.95 | -0.031522 | -0.108327 | 0.035805 |
| **LC_02** | cerebral | lh_superiortemporal_thickness | 0.974 | -0.031413 | -0.123792 | 0.051195 |
| **LC_02** | cerebral | lh_parahippocampal_thickness | 0.966 | 0.031044 | -0.081415 | 0.117291 |
| **LC_02** | cerebral | lh_cuneus_meancurv | 0.934 | 0.030387 | -0.026775 | 0.086666 |
| **LC_02** | cerebral | Right.HATA | 0.942 | 0.030251 | -0.050922 | 0.098805 |
| **LC_02** | cerebral | rh_transversetemporal_volume | 0.94 | -0.030071 | -0.092728 | 0.030117 |
| **LC_02** | cerebral | rh_laterodorsal | 0.956 | -0.030065 | -0.099875 | 0.034025 |
| **LC_02** | cerebral | Left.presubiculum.head | 0.95 | 0.029796 | -0.060395 | 0.103352 |
| **LC_02** | cerebral | lh_inferiortemporal_meancurv | 0.95 | 0.02969 | -0.037721 | 0.105418 |
| **LC_02** | cerebral | lh_isthmuscingulate_meancurv | 0.942 | -0.029599 | -0.0924 | 0.042003 |
| **LC_02** | cerebral | rh_precentral_volume | 0.938 | -0.029265 | -0.081267 | 0.029725 |
| **LC_02** | cerebral | Right.Putamen | 0.952 | 0.029258 | -0.093364 | 0.124704 |
| **LC_02** | cerebral | rh_rostralanteriorcingulate_volume | 0.938 | -0.029187 | -0.089115 | 0.017562 |
| **LC_02** | cerebral | rh_anteroventral | 0.942 | -0.028891 | -0.09456 | 0.044245 |
| **LC_02** | cerebral | rh_temporalpole_thickness | 0.948 | 0.028668 | -0.035599 | 0.092344 |
| **LC_02** | cerebral | rh_medialorbitofrontal_meancurv | 0.944 | 0.028467 | -0.026055 | 0.100121 |
| **LC_02** | cerebral | lh_insula_meancurv | 0.934 | 0.028298 | -0.038733 | 0.105712 |
| **LC_02** | cerebral | rh_temporalpole_meancurv | 0.938 | -0.027782 | -0.09002 | 0.042768 |
| **LC_02** | cerebral | lh_parsopercularis_meancurv | 0.932 | 0.027603 | -0.038043 | 0.085082 |
| **LC_02** | cerebral | rh_insula_meancurv | 0.936 | 0.027423 | -0.040154 | 0.105903 |
| **LC_02** | cerebral | rh_isthmuscingulate_volume | 0.932 | -0.026841 | -0.084814 | 0.038466 |
| **LC_02** | cerebral | lh_lateraloccipital_volume | 0.936 | -0.026693 | -0.077642 | 0.025725 |
| **LC_02** | cerebral | rh_frontalpole_meancurv | 0.936 | 0.026684 | -0.05138 | 0.087788 |
| **LC_02** | cerebral | rh_parahippocampal_thickness | 0.968 | 0.026349 | -0.077277 | 0.103789 |
| **LC_02** | cerebral | rh_temporalpole_volume | 0.944 | 0.026298 | -0.038843 | 0.090752 |
| **LC_02** | cerebral | rh_paracentral_meancurv | 0.946 | 0.025558 | -0.04798 | 0.100743 |
| **LC_02** | cerebral | rh_inferiortemporal_thickness | 0.948 | 0.024722 | -0.057864 | 0.097014 |
| **LC_02** | cerebral | lh_precentral_thickness | 0.948 | -0.024359 | -0.085932 | 0.034069 |
| **LC_02** | cerebral | lh_parafascicular | 0.936 | 0.02423 | -0.055397 | 0.10241 |
| **LC_02** | cerebral | lh_parahippocampal_volume | 0.952 | -0.02414 | -0.091888 | 0.032052 |
| **LC_02** | cerebral | lh_caudalanteriorcingulate_meancurv | 0.934 | 0.023812 | -0.030224 | 0.079241 |
| **LC_02** | cerebral | lh_entorhinal_volume | 0.946 | 0.023764 | -0.048369 | 0.086191 |
| **LC_02** | cerebral | rh_inferiortemporal_volume | 0.952 | -0.023674 | -0.098818 | 0.055106 |

| | | | | | | |
|---|---|---|---|---|---|---|
| **LC_02** | cerebral | CC_Central | 0.972 | -0.023653 | -0.124434 | 0.068155 |
| **LC_02** | cerebral | lh_supramarginal_thickness | 0.95 | -0.023644 | -0.091004 | 0.04273 |
| **LC_02** | cerebral | Left.Putamen | 0.95 | 0.023642 | -0.094434 | 0.114356 |
| **LC_02** | cerebral | rh_medialorbitofrontal_thickness | 0.94 | 0.02349 | -0.044603 | 0.086348 |
| **LC_02** | cerebral | lh_middletemporal_thickness | 0.958 | -0.023255 | -0.099467 | 0.045134 |
| **LC_02** | cerebral | Left.Caudate | 0.938 | -0.023002 | -0.095789 | 0.04893 |
| **LC_02** | cerebral | rh_transversetemporal_meancurv | 0.954 | -0.022704 | -0.081973 | 0.044845 |
| **LC_02** | cerebral | lh_MeanThickness_thickness | 0.962 | -0.022625 | -0.097217 | 0.047373 |
| **LC_02** | cerebral | lh_caudalmiddlefrontal_meancurv | 0.946 | 0.022224 | -0.037366 | 0.095936 |
| **LC_02** | cerebral | lh_parstriangularis_meancurv | 0.926 | 0.022154 | -0.037362 | 0.074189 |
| **LC_02** | cerebral | Left.parasubiculum | 0.946 | 0.021973 | -0.038665 | 0.086399 |
| **LC_02** | cerebral | rh_middletemporal_meancurv | 0.928 | -0.021519 | -0.079199 | 0.04651 |
| **LC_02** | cerebral | lh_lateralorbitofrontal_meancurv | 0.956 | 0.021057 | -0.049958 | 0.10297 |
| **LC_02** | cerebral | rh_cuneus_volume | 0.942 | -0.020881 | -0.06907 | 0.02971 |
| **LC_02** | cerebral | rh_caudalanteriorcingulate_thickness | 0.966 | -0.020581 | -0.105531 | 0.058613 |
| **LC_02** | cerebral | Left.molecular_layer_HP.head | 0.934 | 0.019809 | -0.069454 | 0.097295 |
| **LC_02** | cerebral | lh_rostralmiddlefrontal_meancurv | 0.934 | 0.019634 | -0.056673 | 0.10372 |
| **LC_02** | cerebral | lh_entorhinal_meancurv | 0.94 | -0.019599 | -0.093022 | 0.07026 |
| **LC_02** | cerebral | lh_transversetemporal_volume | 0.944 | -0.019422 | -0.084332 | 0.048593 |
| **LC_02** | cerebral | rh_lingual_volume | 0.94 | -0.01926 | -0.079267 | 0.041401 |
| **LC_02** | cerebral | lh_medialorbitofrontal_meancurv | 0.936 | 0.019166 | -0.028861 | 0.080164 |
| **LC_02** | cerebral | Left.Basal.nucleus | 0.934 | 0.019158 | -0.052102 | 0.088092 |
| **LC_02** | cerebral | lh_caudalanteriorcingulate_thickness | 0.962 | -0.018766 | -0.110561 | 0.060191 |
| **LC_02** | cerebral | rh_superiorfrontal_thickness | 0.95 | -0.018459 | -0.089212 | 0.043709 |
| **LC_02** | cerebral | Medulla | 0.948 | 0.018312 | -0.057003 | 0.084868 |
| **LC_02** | cerebral | Left.Accessory.Basal.nucleus | 0.946 | 0.01815 | -0.066973 | 0.089036 |
| **LC_02** | cerebral | Right.subiculum.body | 0.932 | 0.018104 | -0.03788 | 0.074837 |
| **LC_02** | cerebral | lh_medialorbitofrontal_thickness | 0.952 | 0.017887 | -0.062897 | 0.079064 |
| **LC_02** | cerebral | rh_superiorparietal_volume | 0.934 | -0.017719 | -0.072852 | 0.037715 |
| **LC_02** | cerebral | Left.Whole_hippocampal_head | 0.932 | 0.017675 | -0.064624 | 0.09253 |
| **LC_02** | cerebral | lh_rostralanteriorcingulate_thickness | 0.968 | -0.01757 | -0.094574 | 0.047243 |
| **LC_02** | cerebral | Left.Pallidum | 0.944 | 0.017219 | -0.102322 | 0.110068 |
| **LC_02** | cerebral | lh_inferiorparietal_thickness | 0.946 | -0.017168 | -0.082149 | 0.050925 |
| **LC_02** | cerebral | rh_caudalmiddlefrontal_meancurv | 0.938 | 0.017159 | -0.03422 | 0.068927 |
| **LC_02** | cerebral | rh_caudalmiddlefrontal_thickness | 0.942 | -0.017076 | -0.075062 | 0.038053 |
| **LC_02** | cerebral | rh_frontalpole_volume | 0.944 | -0.016975 | -0.091695 | 0.049253 |

| | | | | | | |
|---|---|---|---|---|---|---|
| **LC_02** | cerebral | Left.CA1.head | 0.932 | 0.016943 | -0.059865 | 0.089 |
| **LC_02** | cerebral | Right.Corticoamygdaloid.transitio | 0.942 | 0.016837 | -0.067308 | 0.094699 |
| **LC_02** | cerebral | Right.Pallidum | 0.946 | 0.016699 | -0.076781 | 0.098425 |
| **LC_02** | cerebral | lh_lateraloccipital_meancurv | 0.938 | 0.016679 | -0.038294 | 0.077031 |
| **LC_02** | cerebral | Right.Anterior.amygdaloid.area.AAA | 0.956 | 0.016533 | -0.076454 | 0.095523 |
| **LC_02** | cerebral | Right.Caudate | 0.94 | -0.016472 | -0.086135 | 0.044017 |
| **LC_02** | cerebral | lh_paracentral_meancurv | 0.938 | 0.016071 | -0.039721 | 0.088325 |
| **LC_02** | cerebral | CC_Anterior | 0.934 | 0.016059 | -0.044938 | 0.073535 |
| **LC_02** | cerebral | rh_parsorbitalis_thickness | 0.966 | -0.01576 | -0.097079 | 0.062339 |
| **LC_02** | cerebral | CC_Posterior | 0.934 | 0.01552 | -0.037431 | 0.07571 |
| **LC_02** | cerebral | rh_precentral_meancurv | 0.946 | 0.015032 | -0.0541 | 0.082957 |
| **LC_02** | cerebral | Left.GC.ML.DG.body | 0.936 | 0.01498 | -0.055109 | 0.087685 |
| **LC_02** | cerebral | CC_Mid_Posterior | 0.956 | -0.014975 | -0.101427 | 0.06911 |
| **LC_02** | cerebral | lh_middletemporal_meancurv | 0.942 | 0.014873 | -0.040421 | 0.096369 |
| **LC_02** | cerebral | rh_caudalanteriorcingulate_meancurv | 0.934 | 0.014726 | -0.038876 | 0.072264 |
| **LC_02** | cerebral | lh_frontalpole_volume | 0.956 | -0.014547 | -0.085896 | 0.051475 |
| **LC_02** | cerebral | Left.CA3.body | 0.942 | 0.014494 | -0.038128 | 0.073168 |
| **LC_02** | cerebral | rh_superiorfrontal_meancurv | 0.932 | 0.014363 | -0.048824 | 0.075877 |
| **LC_02** | cerebral | lh_lateralorbitofrontal_thickness | 0.97 | -0.014267 | -0.105598 | 0.060772 |
| **LC_02** | cerebral | Left.CA3.head | 0.938 | -0.014149 | -0.085637 | 0.043918 |
| **LC_02** | cerebral | lh_fusiform_meancurv | 0.928 | 0.013752 | -0.051074 | 0.082376 |
| **LC_02** | cerebral | Left.CA4.body | 0.934 | 0.013697 | -0.049932 | 0.085988 |
| **LC_02** | cerebral | rh_medialorbitofrontal_volume | 0.932 | -0.013676 | -0.075632 | 0.052303 |
| **LC_02** | cerebral | rh_pulvinarlateral | 0.926 | -0.013673 | -0.072083 | 0.057444 |
| **LC_02** | cerebral | rh_superiorparietal_meancurv | 0.936 | 0.013454 | -0.051278 | 0.084624 |
| **LC_02** | cerebral | lh_superiortemporal_meancurv | 0.946 | 0.013399 | -0.046367 | 0.085028 |
| **LC_02** | cerebral | rh_lateraloccipital_thickness | 0.936 | 0.013264 | -0.056636 | 0.080309 |
| **LC_02** | cerebral | lh_isthmuscingulate_thickness | 0.946 | -0.013137 | -0.07453 | 0.051206 |
| **LC_02** | cerebral | rh_pericalcarine_thickness | 0.926 | 0.012742 | -0.037895 | 0.069645 |
| **LC_02** | cerebral | rh_supramarginal_thickness | 0.956 | -0.012618 | -0.092698 | 0.06135 |
| **LC_02** | cerebral | lh_temporalpole_thickness | 0.944 | 0.012517 | -0.055438 | 0.087531 |
| **LC_02** | cerebral | lh_bankssts_meancurv | 0.932 | 0.012164 | -0.040069 | 0.071784 |
| **LC_02** | cerebral | lh_pericalcarine_meancurv | 0.936 | 0.012085 | -0.046243 | 0.069941 |
| **LC_02** | cerebral | lh_inferiorparietal_meancurv | 0.928 | 0.011926 | -0.048951 | 0.079899 |
| **LC_02** | cerebral | rh_isthmuscingulate_thickness | 0.952 | -0.011794 | -0.08355 | 0.061604 |
| **LC_02** | cerebral | Whole_brainstem | 0.932 | -0.011655 | -0.079332 | 0.062823 |
| **LC_02** | cerebral | lh_transversetemporal_meancurv | 0.968 | -0.011354 | -0.087351 | 0.050794 |
| **LC_02** | cerebral | rh_entorhinal_volume | 0.934 | 0.011188 | -0.056139 | 0.060282 |
| **LC_02** | cerebral | rh_lateralorbitofrontal_meancurv | 0.938 | 0.011164 | -0.045411 | 0.079047 |

| | | | | | | |
|---|---|---|---|---|---|---|
| **LC_02** | cerebral | lh_temporalpole_volume | 0.938 | 0.011039 | -0.053044 | 0.076652 |
| **LC_02** | cerebral | lh_posteriorcingulate_volume | 0.942 | -0.010968 | -0.089481 | 0.065167 |
| **LC_02** | cerebral | lh_lateraloccipital_thickness | 0.936 | -0.010965 | -0.073424 | 0.048871 |
| **LC_02** | cerebral | rh_bankssts_thickness | 0.936 | -0.010951 | -0.083424 | 0.053537 |
| **LC_02** | cerebral | lh_cuneus_volume | 0.936 | -0.010905 | -0.064662 | 0.036981 |
| **LC_02** | cerebral | Left.GC.ML.DG.head | 0.954 | -0.010853 | -0.086478 | 0.057265 |
| **LC_02** | cerebral | rh_inferiorparietal_thickness | 0.956 | -0.01067 | -0.092162 | 0.063049 |
| **LC_02** | cerebral | rh_rostralanteriorcingulate_thickness | 0.96 | -0.010539 | -0.076422 | 0.05084 |
| **LC_02** | cerebral | lh_temporalpole_meancurv | 0.942 | -0.010471 | -0.076714 | 0.061804 |
| **LC_02** | cerebral | Right.Cerebellum.White.Matter | 0.938 | 0.010462 | -0.060806 | 0.078515 |
| **LC_02** | cerebral | rh_paracentral | 0.93 | -0.01036 | -0.075592 | 0.061268 |
| **LC_02** | cerebral | lh_posteriorcingulate_thickness | 0.946 | -0.010301 | -0.089693 | 0.06158 |
| **LC_02** | cerebral | Right.presubiculum.body | 0.938 | -0.010113 | -0.081062 | 0.057413 |
| **LC_02** | cerebral | lh_fusiform_volume | 0.956 | -0.009987 | -0.089018 | 0.068272 |
| **LC_02** | cerebral | rh_parsorbitalis_meancurv | 0.93 | 0.00995 | -0.041477 | 0.062436 |
| **LC_02** | cerebral | lh_inferiortemporal_thickness | 0.962 | -0.009845 | -0.084509 | 0.056608 |
| **LC_02** | cerebral | lh_superiorparietal_thickness | 0.94 | -0.00964 | -0.068802 | 0.053122 |
| **LC_02** | cerebral | rh_pericalcarine_volume | 0.928 | -0.009582 | -0.061444 | 0.045724 |
| **LC_02** | cerebral | rh_parsopercularis_meancurv | 0.936 | 0.009009 | -0.048966 | 0.077134 |
| **LC_02** | cerebral | lh_caudalanteriorcingulate_volume | 0.934 | -0.008921 | -0.079605 | 0.047067 |
| **LC_02** | cerebral | rh_lingual_thickness | 0.948 | -0.008828 | -0.073541 | 0.055505 |
| **LC_02** | cerebral | lh_lingual_thickness | 0.95 | -0.008531 | -0.07525 | 0.063951 |
| **LC_02** | cerebral | rh_bankssts_meancurv | 0.93 | 0.008511 | -0.047336 | 0.077592 |
| **LC_02** | cerebral | lh_postcentral_thickness | 0.944 | -0.008418 | -0.070232 | 0.051422 |
| **LC_02** | cerebral | Left.Whole_hippocampus | 0.932 | 0.008358 | -0.072107 | 0.085351 |
| **LC_02** | cerebral | lh_insula_thickness | 0.972 | -0.008184 | -0.108599 | 0.079266 |
| **LC_02** | cerebral | lh_lingual_volume | 0.936 | -0.008137 | -0.073856 | 0.056467 |
| **LC_02** | cerebral | rh_superiortemporal_thickness | 0.962 | -0.007979 | -0.089659 | 0.065574 |
| **LC_02** | cerebral | rh_cuneus_thickness | 0.926 | 0.007547 | -0.053353 | 0.061553 |
| **LC_02** | cerebral | lh_medialorbitofrontal_volume | 0.95 | -0.007494 | -0.077093 | 0.055192 |
| **LC_02** | cerebral | rh_transversetemporal_thickness | 0.952 | -0.007476 | -0.082892 | 0.058034 |
| **LC_02** | cerebral | rh_lingual_meancurv | 0.926 | -0.007293 | -0.064723 | 0.0535 |
| **LC_02** | cerebral | Right.Accumbens.area | 0.946 | -0.007093 | -0.072281 | 0.061098 |
| **LC_02** | cerebral | rh_postcentral_thickness | 0.94 | -0.006995 | -0.06724 | 0.054967 |
| **LC_02** | cerebral | Left.CA4.head | 0.952 | -0.006935 | -0.080889 | 0.061914 |
| **LC_02** | cerebral | lh_superiorparietal_meancurv | 0.938 | 0.006924 | -0.06098 | 0.082962 |
| **LC_02** | cerebral | rh_precuneus_thickness | 0.936 | 0.006633 | -0.057757 | 0.0649 |
| **LC_02** | cerebral | rh_inferiortemporal_meancurv | 0.93 | -0.006581 | -0.079909 | 0.071129 |
| **LC_02** | cerebral | Pons | 0.94 | 0.00648 | -0.059548 | 0.07796 |

| | | | | | | |
|---|---|---|---|---|---|---|
| **LC_02** | cerebral | rh_MeanThickness_thickness | 0.958 | -0.006416 | -0.0853 | 0.065361 |
| **LC_02** | cerebral | lh_precuneus_meancurv | 0.94 | 0.006402 | -0.058466 | 0.0656 |
| **LC_02** | cerebral | lh_precentral_meancurv | 0.934 | 0.00634 | -0.059947 | 0.080025 |
| **LC_02** | cerebral | lh_posteriorcingulate_meancurv | 0.936 | 0.006152 | -0.050309 | 0.066935 |
| **LC_02** | cerebral | rh_insula_thickness | 0.96 | -0.006141 | -0.093254 | 0.072421 |
| **LC_02** | cerebral | rh_pericalcarine_meancurv | 0.936 | 0.005951 | -0.05498 | 0.06714 |
| **LC_02** | cerebral | lh_supramarginal_meancurv | 0.934 | -0.00567 | -0.076632 | 0.071623 |
| **LC_02** | cerebral | rh_precuneus_meancurv | 0.932 | 0.005632 | -0.058113 | 0.076157 |
| **LC_02** | cerebral | CC_Mid_Anterior | 0.948 | -0.005501 | -0.089285 | 0.067752 |
| **LC_02** | cerebral | Left.Whole_amygdala | 0.938 | 0.005491 | -0.063233 | 0.072541 |
| **LC_02** | cerebral | Left.presubiculum.body | 0.942 | -0.005427 | -0.078165 | 0.080039 |
| **LC_02** | cerebral | lh_postcentral_meancurv | 0.944 | 0.005405 | -0.066029 | 0.091001 |
| **LC_02** | cerebral | rh_entorhinal_meancurv | 0.93 | -0.005166 | -0.060009 | 0.059146 |
| **LC_02** | cerebral | Left.molecular_layer_HP.body | 0.94 | 0.005161 | -0.073493 | 0.079178 |
| **LC_02** | cerebral | lh_frontalpole_thickness | 0.946 | 0.004965 | -0.055244 | 0.061104 |
| **LC_02** | cerebral | lh_cuneus_thickness | 0.938 | -0.004833 | -0.064058 | 0.056677 |
| **LC_02** | cerebral | rh_paracentral_thickness | 0.952 | -0.004411 | -0.07379 | 0.057268 |
| **LC_02** | cerebral | lh_frontalpole_meancurv | 0.93 | 0.004367 | -0.047283 | 0.065588 |
| **LC_02** | cerebral | Left.Lateral.nucleus | 0.936 | -0.004329 | -0.070939 | 0.056263 |
| **LC_02** | cerebral | lh_pulvinarlateral | 0.924 | -0.004244 | -0.061029 | 0.065611 |
| **LC_02** | cerebral | lh_transversetemporal_thickness | 0.94 | -0.004184 | -0.065442 | 0.058232 |
| **LC_02** | cerebral | lh_paracentral_volume | 0.944 | -0.004078 | -0.063426 | 0.058683 |
| **LC_02** | cerebral | rh_inferiorparietal_meancurv | 0.932 | 0.003874 | -0.059268 | 0.070624 |
| **LC_02** | cerebral | rh_lateraloccipital_meancurv | 0.924 | -0.003677 | -0.047087 | 0.043112 |
| **LC_02** | cerebral | lh_rostralanteriorcingulate_meancurv | 0.94 | -0.003629 | -0.083122 | 0.058161 |
| **LC_02** | cerebral | rh_lateralorbitofrontal_thickness | 0.958 | 0.003399 | -0.082095 | 0.070368 |
| **LC_02** | cerebral | rh_parstriangularis_meancurv | 0.926 | -0.003356 | -0.057849 | 0.051434 |
| **LC_02** | cerebral | Left.Whole_hippocampal_body | 0.934 | -0.003255 | -0.072238 | 0.072253 |
| **LC_02** | cerebral | rh_superiorparietal_thickness | 0.926 | 0.003238 | -0.058698 | 0.062828 |
| **LC_02** | cerebral | Left.subiculum.body | 0.932 | -0.003136 | -0.061727 | 0.067835 |
| **LC_02** | cerebral | rh_precentral_thickness | 0.936 | -0.002977 | -0.061325 | 0.055327 |
| **LC_02** | cerebral | rh_posteriorcingulate_thickness | 0.95 | -0.002941 | -0.077705 | 0.075997 |
| **LC_02** | cerebral | lh_pericalcarine_volume | 0.932 | 0.002938 | -0.04769 | 0.058248 |
| **LC_02** | cerebral | rh_cuneus_meancurv | 0.934 | 0.002803 | -0.051538 | 0.058297 |
| **LC_02** | cerebral | rh_rostralanteriorcingulate_meancurv | 0.932 | -0.002696 | -0.059766 | 0.048265 |
| **LC_02** | cerebral | Left.HATA | 0.942 | 0.002549 | -0.062211 | 0.063391 |
| **LC_02** | cerebral | rh_superiortemporal_meancurv | 0.936 | -0.002301 | -0.060831 | 0.070336 |
| **LC_02** | cerebral | rh_middletemporal_thickness | 0.952 | 0.002181 | -0.085406 | 0.082453 |
| **LC_02** | cerebral | rh_paracentral_volume | 0.928 | -0.001751 | -0.05755 | 0.062888 |

| | | | | | | |
|---|---|---|---|---|---|---|
| **LC_02** | cerebral | lh_paracentral_thickness | 0.944 | -0.001341 | -0.069254 | 0.065099 |
| **LC_02** | cerebral | lh_pericalcarine_thickness | 0.926 | 0.001253 | -0.057481 | 0.057434 |
| **LC_02** | cerebral | rh_postcentral_meancurv | 0.946 | 0.001137 | -0.076551 | 0.084143 |
| **LC_02** | cerebral | lh_precuneus_thickness | 0.946 | 0.001136 | -0.067814 | 0.0634 |
| **LC_02** | cerebral | Left.Hippocampal_tail | 0.938 | 0.000974 | -0.063557 | 0.071269 |
| **LC_02** | cerebral | lh_lingual_meancurv | 0.926 | 0.000941 | -0.054556 | 0.060237 |
| **LC_02** | cerebral | Left.CA1.body | 0.944 | -0.000849 | -0.071959 | 0.069151 |
| **LC_02** | cerebral | lh_fusiform_thickness | 0.954 | -0.000781 | -0.079744 | 0.070021 |
| **LC_02** | cerebral | rh_supramarginal_meancurv | 0.936 | -0.00074 | -0.06639 | 0.071247 |
| **LC_02** | cerebral | rh_fusiform_meancurv | 0.93 | -0.000728 | -0.076299 | 0.072685 |
| **LC_02** | cerebral | Left.hippocampal.fissure | 0.944 | 0.0003 | -0.061894 | 0.078757 |
| **LC_02** | cerebral | rh_frontalpole_thickness | 0.946 | -0.000286 | -0.066971 | 0.058681 |
| **LC_02** | cerebral | rh_posteriorcingulate_meancurv | 0.932 | 0.000255 | -0.059324 | 0.057262 |
| **LC_02** | cerebral | rh_fusiform_thickness | 0.958 | 0.000208 | -0.076493 | 0.071854 |

*Table S4 reports sign-aligned bootstrap means and percentile intervals for 527 features with selection frequency ≥0.50. These weights were used to calculate the latent scores for the SEM and post hoc analyses. The presentation sign of the latent component (LC1) is reversed relative to the original model output; LC2 is unchanged.*

#### Table S5.1. Parameters of the primary structural equation model (M0) in the discovery cohort (CDP).

| Parameter | β | SE | z | 95% CI | p |
|---|---|---|---|---|---|
| **Genetic → Cerebroventricular (a1)** | -0.009 | 0.074 | -0.13 | [-0.153, 0.135] | 0.902 |
| **Genetic → Cerebral (a2)** | 0.121 | 0.061 | 1.98 | [0.001, 0.241] | 0.048 |
| **Cerebroventricular → Clinical (b1)** | 0.182 | 0.071 | 2.57 | [0.043, 0.320] | 0.010 |
| **Cerebral → Clinical (b2)** | 0.246 | 0.067 | 3.66 | [0.114, 0.378] | <0.001 |
| **Genetic → Clinical, direct (c′)** | 0.237 | 0.056 | 4.27 | [0.128, 0.346] | <0.001 |
| **Cerebroventricular ↔ Cerebral (residual covariance)** | 0.317 | 0.064 | 4.97 | [0.192, 0.442] | <0.001 |
| **Indirect via cerebroventricular (a1 × b1)** | -0.002 | 0.013 | -0.12 | [-0.028, 0.024] | 0.901 |
| **Indirect via cerebral (a2 × b2)** | 0.030 | 0.017 | 1.76 | [-0.003, 0.063] | 0.078 |
| **Total indirect** | 0.028 | 0.023 | 1.22 | [-0.017, 0.073] | 0.222 |
| **Total effect (c′ + total indirect)** | 0.265 | 0.059 | 4.50 | [0.150, 0.381] | <0.001 |

*Single-group SEM in the discovery cohort (CDP, n = 222) on standardized signature latent scores (lavaan, full-information maximum likelihood). Values are from the standardized solution (β, SE, z, 95% CI, p). Explained variance ($R^2$): cerebroventricular <0.001, cerebral 0.015, clinical 0.191. The model is just-identified (df = 0); global fit indices are therefore not informative.*

#### Table S5.2. Parameters of the alternative structural equation models (M1 – M4) in the discovery cohort (CDP).

| Parameter | β | SE | z | 95% CI | p |
|---|---|---|---|---|---|
| **M1 – the genetic pattern relates to the clinical pattern only via the neuroimaging patterns** | | | | | |
| **Genetic → Cerebroventricular (a1)** | -0.009 | 0.067 | -0.14 | [-0.141, 0.122] | 0.892 |
| **Genetic → Cerebral (a2)** | 0.121 | 0.066 | 1.83 | [-0.009, 0.251] | 0.067 |

| | | | | | |
|---|---|---|---|---|---|
| **Cerebroventricular → Clinical (b1)** | 0.169 | 0.065 | 2.61 | [0.042, 0.297] | 0.009 |
| **Cerebral → Clinical (b2)** | 0.279 | 0.063 | 4.39 | [0.154, 0.403] | <0.001 |
| **Genetic → Clinical, direct (c′)** | 0 (fixed) | – | – | – | – |
| **Cerebroventricular ↔ Cerebral (residual covariance)** | 0.317 | 0.060 | 5.25 | [0.199, 0.435] | <0.001 |
| **M2 – the cerebroventricular pattern is unrelated to the genetic pattern** | | | | | |
| **Genetic → Cerebroventricular (a1)** | 0 (fixed) | – | – | – | – |
| **Genetic → Cerebral (a2)** | 0.124 | 0.063 | 1.97 | [0.001, 0.247] | 0.048 |
| **Cerebroventricular → Clinical (b1)** | 0.182 | 0.063 | 2.89 | [0.059, 0.305] | 0.004 |
| **Cerebral → Clinical (b2)** | 0.246 | 0.063 | 3.93 | [0.123, 0.369] | <0.001 |
| **Genetic → Clinical, direct (c′)** | 0.237 | 0.059 | 4.00 | [0.121, 0.354] | <0.001 |
| **Cerebroventricular ↔ Cerebral (residual covariance)** | 0.317 | 0.060 | 5.25 | [0.199, 0.435] | <0.001 |
| **M3 – the cerebroventricular pattern follows the cerebral pattern and carries no independent clinical information** | | | | | |
| **Genetic → Cerebroventricular (a1)** | 0 (fixed) | – | – | – | – |
| **Genetic → Cerebral (a2)** | 0.121 | 0.066 | 1.83 | [-0.009, 0.251] | 0.067 |
| **Cerebral → Cerebroventricular** | 0.313 | 0.061 | 5.18 | [0.195, 0.432] | <0.001 |
| **Cerebroventricular → Clinical (b1)** | 0 (fixed) | – | – | – | – |
| **Cerebral → Clinical (b2)** | 0.304 | 0.059 | 5.14 | [0.188, 0.420] | <0.001 |
| **Genetic → Clinical, direct (c′)** | 0.229 | 0.060 | 3.78 | [0.110, 0.347] | <0.001 |
| **Cerebroventricular ↔ Clinical (residual covariance)** | 0 (fixed) | – | – | – | – |
| **M4 – neither neuroimaging pattern is related to the genetic pattern** | | | | | |
| **Genetic → Cerebroventricular (a1)** | 0 (fixed) | – | – | – | – |
| **Genetic → Cerebral (a2)** | 0 (fixed) | – | – | – | – |
| **Cerebroventricular → Clinical (b1)** | 0.183 | 0.063 | 2.90 | [0.059, 0.307] | 0.004 |
| **Cerebral → Clinical (b2)** | 0.248 | 0.063 | 3.91 | [0.124, 0.372] | <0.001 |
| **Genetic → Clinical, direct (c′)** | 0.239 | 0.060 | 3.97 | [0.121, 0.357] | <0.001 |
| **Cerebroventricular ↔ Cerebral (residual covariance)** | 0.313 | 0.061 | 5.18 | [0.195, 0.432] | <0.001 |

*Nested alternative models fitted in the discovery cohort (CDP, $n = 222$) on standardized signature latent scores (lavaan, full-information maximum likelihood). Values are from the standardized solution ($\beta$, SE, $z$, 95% CI, $p$); standard errors are maximum likelihood estimates, as the model comparison relies on fit statistics, which are independent of the standard error method. 0 (fixed): parameter constrained to zero according to the hypothesis tested. In M3, the cerebroventricular pattern was regressed on the cerebral pattern, replacing the genetic–cerebroventricular path and the cerebroventricular–cerebral residual covariance. Model fit comparisons are reported in Table S5.3.*

#### Table S5.3. Model fit comparison of the primary and alternative structural equation models in the discovery cohort (CDP).

| Model | $\chi^2$ | df | p | AIC | ΔAIC | BIC | ΔBIC | Akaike weight |
|---|---|---|---|---|---|---|---|---|
| **M0** | 0.00 | 0 | – | 2470.10 | 0.00 | 2517.74 | 0.00 | 0.205 |
| **M1** | 14.70 | 1 | <0.001 | 2482.81 | +12.70 | 2527.04 | +9.30 | <0.001 |
| **M2** | 0.02 | 1 | 0.892 | 2468.12 | -1.98 | 2512.35 | -5.38 | 0.551 |
| **M3** | 8.56 | 2 | 0.014 | 2474.66 | +4.56 | 2515.49 | -2.25 | 0.021 |

| | | | | | | | | |
|---|---|---|---|---|---|---|---|---|
| **M4** | 3.83 | 2 | 0.147 | 2469.93 | -0.17 | 2510.76 | -6.98 | 0.223 |

*Models fitted in the discovery cohort (CDP, n = 222) on standardized signature latent scores (lavaan, full-information maximum likelihood). M0 includes all possible paths (saturated, df = 0) and served as the reference model. Each alternative model omits the paths that a competing hypothesis predicts to be absent (see Table S5.2): M1, no direct genetic–clinical path; M2, no genetic–cerebroventricular path; M3, cerebroventricular pattern regressed on the cerebral pattern without independent clinical association; M4, no genetic–neuroimaging paths. $\chi^2$ and p: likelihood-ratio test against M0. ΔAIC and ΔBIC: difference from M0 (negative values indicate better fit after penalizing model complexity); AIC was the primary criterion. Akaike weight: relative likelihood of each model within the set.*

#### Table S6. Cerebroventricular latent scores across HCs, nonTRS, and TRS.

| Contrast | Mean difference (z) | 95% CI | p (Games–Howell) |
|---|---|---|---|
| **TRS − HC** | 0.514 | [0.013, 1.014] | 0.043 |
| **nonTRS − HC** | 0.245 | [-0.159, 0.648] | 0.322 |
| **TRS − nonTRS** | 0.269 | [-0.317, 0.855] | 0.519 |

*Welch's ANOVA: $F(2, 77.05) = 3.60$, $p = 0.032$. Pairwise comparisons with Games–Howell adjustment. Mean differences are in units of the standardized cerebroventricular latent score.*

#### Table S7. Illness duration in SSD participants in the bottom and top quartiles of the cerebroventricular latent score.

| Cerebroventricular score group | n | Mean (months) | SD | Median | IQR |
|---|---|---|---|---|---|
| **Bottom quartile** | 23 | 114.26 | 109.68 | 60.0 | 132.0 |
| **Top quartile** | 24 | 186.50 | 134.61 | 168.0 | 222.0 |

*Top − bottom: Δ = 72.24 months, 95% CI [0.19, 144.29]; Welch $t = 2.02$, $p = 0.049$; Cohen's $d = 0.59$. Quartile cut-offs of the cerebroventricular latent score (SSDs, n = 94): bottom ≤ -0.709, top ≥ 0.688.*

#### Table S8. Whole-cohort associations between signature patterns and the brain age gap (CDP).

| Pattern | n | Spearman ρ | 95% CI | p | q (FDR) |
|---|---|---|---|---|---|
| **Genetic** | 217 | -0.055 | [-0.187, 0.078] | 0.417 | 0.516 |
| **Cerebroventricular** | 217 | 0.229 | [0.097, 0.353] | <0.001 | 0.003 |
| **Cerebral** | 217 | 0.189 | [0.056, 0.315] | 0.005 | 0.011 |
| **Clinical** | 217 | 0.044 | [-0.090, 0.176] | 0.516 | 0.516 |

*Brain age gap = brain-predicted minus chronological age, residualized for age and sex in the whole cohort and z-standardized. Spearman rank correlations; 95% CIs from Fisher z-transformation (approximate). q: Benjamini–Hochberg FDR across the four patterns.*

#### Table S9. Pattern × group interaction models for the brain age gap (CDP).

| Pattern | β (interaction) | SE | t | 95% CI | p | q (FDR) | HC slope | HC 95% CI | HC p | SSD slope | SSD 95% CI | SSD p |
|---|---|---|---|---|---|---|---|---|---|---|---|---|

| | | | | | | | | | | | | |
|---|---|---|---|---|---|---|---|---|---|---|---|---|
| **Genetic** | 0.047 | 0.141 | 0.33 | [-0.231, 0.325] | 0.738 | 0.738 | -0.117 | [-0.317, 0.084] | 0.252 | -0.069 | [-0.262, 0.123] | 0.478 |
| **Cerebroventricular** | 0.251 | 0.129 | 1.95 | [-0.003, 0.506] | 0.053 | 0.071 | 0.208 | [0.015, 0.401] | 0.034 | 0.459 | [0.293, 0.626] | <0.001 |
| **Cerebral** | 0.517 | 0.138 | 3.75 | [0.245, 0.789] | <0.001 | <0.001 | -0.028 | [-0.211, 0.154] | 0.758 | 0.488 | [0.286, 0.690] | <0.001 |
| **Clinical** | 1.392 | 0.491 | 2.83 | [0.424, 2.360] | 0.005 | 0.010 | -1.162 | [-2.083, -0.241] | 0.014 | 0.230 | [-0.067, 0.527] | 0.129 |

*Linear regression: brain age gap (age-, sex-adjusted, z) ~ latent score (z) × group, HC as reference. β (interaction) = difference in slope between SSDs and HCs. q: Benjamini–Hochberg FDR across the four interaction terms. Group-specific slopes derived from each model (not FDR-corrected). HC n = 125, SSD n = 92.*

#### Table S10. Whole-cohort associations between signature patterns and plasma protein concentrations (SSDs and HCs pooled).

| Pattern | Protein | n | Spearman ρ | p | q (FDR) |
|---|---|---|---|---|---|
| **Genetic** | β-NGF | 121 | -0.246 | 0.007 | 0.080 |
| **Genetic** | BDNF | 122 | 0.002 | 0.979 | 0.979 |
| **Genetic** | hsCRP | 122 | 0.066 | 0.468 | 0.883 |
| **Genetic** | NfL | 122 | -0.181 | 0.046 | 0.237 |
| **Genetic** | NT-3 | 122 | 0.178 | 0.049 | 0.237 |
| **Genetic** | S100B | 122 | -0.035 | 0.699 | 0.883 |
| **Cerebroventricular** | β-NGF | 121 | 0.045 | 0.623 | 0.883 |
| **Cerebroventricular** | BDNF | 122 | -0.014 | 0.875 | 0.955 |
| **Cerebroventricular** | hsCRP | 122 | -0.026 | 0.780 | 0.891 |
| **Cerebroventricular** | NfL | 122 | 0.137 | 0.131 | 0.394 |
| **Cerebroventricular** | NT-3 | 122 | -0.048 | 0.600 | 0.883 |
| **Cerebroventricular** | S100B | 122 | -0.030 | 0.746 | 0.891 |
| **Cerebral** | β-NGF | 121 | -0.062 | 0.501 | 0.883 |
| **Cerebral** | BDNF | 122 | -0.003 | 0.976 | 0.979 |
| **Cerebral** | hsCRP | 122 | 0.156 | 0.086 | 0.316 |
| **Cerebral** | NfL | 122 | 0.044 | 0.629 | 0.883 |
| **Cerebral** | NT-3 | 122 | -0.345 | <0.001 | 0.002 |
| **Cerebral** | S100B | 122 | -0.039 | 0.672 | 0.883 |
| **Clinical** | β-NGF | 121 | -0.131 | 0.151 | 0.402 |
| **Clinical** | BDNF | 122 | -0.039 | 0.670 | 0.883 |
| **Clinical** | hsCRP | 122 | -0.048 | 0.603 | 0.883 |
| **Clinical** | NfL | 122 | 0.194 | 0.033 | 0.237 |
| **Clinical** | NT-3 | 122 | -0.153 | 0.092 | 0.316 |
| **Clinical** | S100B | 122 | 0.057 | 0.535 | 0.883 |

*Plasma protein concentrations were residualized for age, sex, BMI, and smoking. Spearman rank correlations. q: Benjamini–Hochberg FDR across all 24 tests.*

### Table S11. Pattern × group interaction models for plasma protein concentrations.

| Pattern | Protein | n | β (interaction) | SE | t | 95% CI | p | q (FDR) | HC slope | SSD slope |
|---|---|---|---|---|---|---|---|---|---|---|
| **Genetic** | β-NGF | 121 | 0.031 | 0.204 | 0.15 | [-0.374, 0.435] | 0.881 | 0.971 | -0.195 | -0.165 |
| **Genetic** | BDNF | 122 | -0.488 | 0.196 | -2.49 | [-0.876, -0.100] | 0.014 | 0.113 | 0.293 | -0.195 |
| **Genetic** | hsCRP | 122 | -0.035 | 0.186 | -0.19 | [-0.404, 0.334] | 0.852 | 0.971 | 0.054 | 0.019 |
| **Genetic** | NfL | 122 | 0.289 | 0.196 | 1.47 | [-0.099, 0.676] | 0.143 | 0.492 | -0.284 | 0.004 |
| **Genetic** | NT-3 | 122 | 0.040 | 0.199 | 0.20 | [-0.354, 0.434] | 0.841 | 0.971 | 0.189 | 0.229 |
| **Genetic** | S100B | 122 | -0.579 | 0.196 | -2.95 | [-0.967, -0.191] | 0.004 | 0.046 | 0.177 | -0.402 |
| **Cerebroventricular** | β-NGF | 121 | 0.036 | 0.181 | 0.20 | [-0.322, 0.394] | 0.842 | 0.971 | 0.001 | 0.037 |
| **Cerebroventricular** | BDNF | 122 | -0.122 | 0.176 | -0.69 | [-0.471, 0.227] | 0.491 | 0.971 | 0.045 | -0.077 |
| **Cerebroventricular** | hsCRP | 122 | 0.284 | 0.161 | 1.76 | [-0.035, 0.603] | 0.080 | 0.385 | -0.085 | 0.199 |
| **Cerebroventricular** | NfL | 122 | -0.088 | 0.175 | -0.50 | [-0.434, 0.258] | 0.615 | 0.971 | 0.059 | -0.029 |
| **Cerebroventricular** | NT-3 | 122 | -0.072 | 0.178 | -0.41 | [-0.424, 0.280] | 0.685 | 0.971 | 0.018 | -0.054 |
| **Cerebroventricular** | S100B | 122 | -0.106 | 0.179 | -0.59 | [-0.460, 0.249] | 0.556 | 0.971 | 0.008 | -0.098 |
| **Cerebral** | β-NGF | 121 | -0.121 | 0.222 | -0.55 | [-0.560, 0.318] | 0.585 | 0.971 | -0.002 | -0.123 |
| **Cerebral** | BDNF | 122 | 0.008 | 0.210 | 0.04 | [-0.408, 0.423] | 0.971 | 0.971 | -0.037 | -0.029 |
| **Cerebral** | hsCRP | 122 | 0.800 | 0.170 | 4.71 | [0.464, 1.137] | <0.001 | <0.001 | -0.030 | 0.771 |
| **Cerebral** | NfL | 122 | 0.017 | 0.208 | 0.08 | [-0.394, 0.429] | 0.933 | 0.971 | -0.040 | -0.023 |
| **Cerebral** | NT-3 | 122 | 0.236 | 0.203 | 1.17 | [-0.165, 0.638] | 0.246 | 0.738 | -0.408 | -0.172 |
| **Cerebral** | S100B | 122 | -0.383 | 0.210 | -1.82 | [-0.800, 0.034] | 0.071 | 0.385 | 0.192 | -0.191 |
| **Clinical** | β-NGF | 121 | 0.079 | 0.701 | 0.11 | [-1.309, 1.466] | 0.911 | 0.971 | -0.220 | -0.142 |
| **Clinical** | BDNF | 122 | -0.415 | 0.681 | -0.61 | [-1.763, 0.933] | 0.543 | 0.971 | 0.082 | -0.333 |
| **Clinical** | hsCRP | 122 | 0.522 | 0.632 | 0.83 | [-0.728, 1.773] | 0.410 | 0.971 | -0.670 | -0.148 |
| **Clinical** | NfL | 122 | -0.485 | 0.677 | -0.72 | [-1.825, 0.855] | 0.475 | 0.971 | 0.604 | 0.119 |
| **Clinical** | NT-3 | 122 | -1.145 | 0.683 | -1.68 | [-2.498, 0.207] | 0.096 | 0.385 | 1.110 | -0.035 |
| **Clinical** | S100B | 122 | -0.214 | 0.695 | -0.31 | [-1.589, 1.162] | 0.759 | 0.971 | -0.035 | -0.249 |

*Linear regression: protein concentration (residualized for age, sex, BMI, and smoking) ~ latent score × group, HC as reference. β (interaction) = difference in slope between SSDs and HCs. Latent scores were z-standardized; slopes are in SD units of the latent score. q: Benjamini–Hochberg FDR across all 24 interaction terms. HC and SSD slopes derived from each model.*
